# TACO: Leveraging Trans-Ancestry Gene Co-Regulation for Transcriptome-Wide Association Studies

**DOI:** 10.64898/2026.12.14.26370481

**Authors:** Rijiang Zhou, Jiashun Xiao, Xianghong Hu, Can Yang, Mingxuan Cai

**Affiliations:** Department of Mathematics, The Hong Kong University of Science and Technology, Hong Kong SAR, China; School of Public Health, Sun Yat-sen University, Guangzhou, China; School of Mathematical Sciences, Shenzhen University, Shenzhen, China; Department of Biostatistics, City University of Hong Kong, Hong Kong SAR, China

## Abstract

Transcriptome-wide association studies (TWASs) prioritize disease-associated genes but have limited power in underrepresented populations and can produce false positives due to polygenic pleiotropy. We developed TACO, a summary-statistics-based framework that leverages shared trans-ancestry gene co-regulation while separating genetically regulated expression effects from pleiotropy. TACO controlled type I error and improved power in simulations. Applied to East Asian and African populations, TACO identified more replicable gene-trait associations than pleiotropy-adjusted single-ancestry analyses. Integration with single-cell eQTL data further enabled cell-type-resolved discovery of disease genes linked to established or candidate druggable pathways, supporting therapeutic target prioritization for global populations.

## Introduction

Genome-wide association studies (GWASs) have identified thousands of genetic variants that are statistically associated with complex human traits or diseases [64]. However, over 90% of these GWAS-identified variants are located in non-coding regions of the genome [64]. Accumulating evidence has led to the consensus that many risk variants influence complex traits by regulating gene expression levels [27, 1]. Indeed, recent expression quantitative trait loci (eQTL) mapping studies have reported that many *cis*-acting eQTL variants substantially colocalize with GWAS signals. To characterize the contribution of gene expression to complex traits, transcriptome-wide association studies (TWASs) seek to identify trait-associated genes mediated through genetically regulated gene expression (GReX) by integrating GWAS data and eQTL reference panels [22, 25, 43]. In TWASs, a prediction model is first constructed from a reference eQTL dataset to estimate the effects of *cis*-acting single nucleotide polymorphisms (SNPs) on gene expression levels. Using the estimated SNP effects, TWASs then predict GReX in GWAS cohorts and test for its association with complex traits. This gene-centered framework helps translate variant-level associations into interpretable regulatory mechanisms and has become an important strategy for prioritizing disease genes, validating therapeutic targets, and identifying opportunities for drug repurposing [3, 49].

Despite the intuitive interpretability offered by TWASs, a primary concern with current methods arises from the lack of generalizability of discoveries across genetically diverse populations. To date, participants in genomic studies have been disproportionately of European (EUR) ancestry. On one hand, most TWAS prediction models have been constructed with eQTL reference data collected from a single ancestry, typically EUR ancestry. In PredictDB (predictdb.org), many commonly used prediction models, such as GTEx v7-v8 and DGN models, were trained with samples entirely from EUR ancestry. Although a number of multi-ancestry eQTL studies have been made available (e.g., MESA [46], GENOVA [59], and GEUVADIS [36]), the non-EUR prediction models based on these data are still largely restricted to subjects from a single ancestry background. These EUR-based prediction models can become less accurate when applied to perform TWASs in a different ancestry [46, 67]. On the other hand, GWASs are also biased toward individuals of EUR ancestry. As of September 2025, 87.77% of GWAS participants are from EUR ancestry, while Asian samples only make up 5.33%. The unbalanced sample makeup further limits the power of TWASs for under-represented populations. Consequently, TWASs in East Asian, African, and other underrepresented populations often suffer from reduced statistical power, limiting the discovery of population-relevant disease genes and potentially overlooking therapeutic mechanisms that are shared across or specific to different ancestries. There is therefore a pressing need for methods that can effectively leverage multi-ancestry genomic resources while preserving population-specific regulatory information.

The challenges of multi-ancestry TWASs arise from two aspects. First, the genetic architectures of molecular traits such as gene expression can vary across ancestries. Recent studies have reported that allele frequency differences can lead to poor cross-ancestry prediction performance in TWASs. The eQTL effect sizes and linkage disequilibrium (LD) also display heterogeneous patterns in different ancestries. Furthermore, the effects of the GReX component on the outcome traits can vary across populations. Methods that indiscriminately combine populations may therefore lose power or generate misleading results when these differences are not properly accommodated. Second, many complex traits are highly polygenic. As a result, eQTL variants can affect an outcome trait through pathways that are not mediated by the expression of the target gene. This polygenic pleiotropy can inflate TWAS statistics and cause genes to be prioritized even when their associations do not reflect putative regulatory effects on disease [40]. Therefore, it is essential to distinguish the GReX effect of the target gene from the polygenic effect.

Several multi-ancestry TWAS frameworks have been proposed to address these issues. A simple strategy is to meta-analyze GWAS summary statistics across ancestries using methods such as MAMA [62] or LOG-TRAM [68] and then apply standard TWAS procedures. However, such pipelines do not distinguish expression-mediated associations from direct or pleiotropic genetic effects. Recently, multi-ancestry TWAS methods such as METRO [39] and MATS [33] have been proposed to adaptively combine ancestry-specific gene-expression prediction models. These methods improve TWASs by aggregating the eQTL weights of each gene derived from different populations, weighting by the predictive accuracy of the ancestry-specific expression models. However, their performance depends heavily on the accuracy of each individual gene model, which can be limited when non-European eQTL reference panels are small. Moreover, these methods do not fully model transcriptome-wide polygenic pleiotropy, producing inflated false-positive rates and obscuring the true regulatory architecture. Bacon was specifically designed to calibrate the inflation in TWAS test statistics. It adopts a post-hoc procedure that estimates an empirical null and rescales the statistics by centering and scaling *z* scores, thereby sacrificing statistical power for calibration. Very recently, PrediXcan, one of the most popular TWAS methods, was extended to handle polygenic pleiotropic effects by estimating the inflation strength using simulation [41]. However, these methods cannot accommodate the heterogeneous genetic architectures from different populations, and hence are not directly applicable to multi-ancestry analysis. Thus, no existing framework simultaneously borrows trans-ancestry regulatory information, accommodates population heterogeneity, and separates GReX effects from polygenic pleiotropy.

To address these challenges, we introduce a novel method for multi-ancestry TWASs by leveraging <u>t</u>rans-<u>a</u>ncestry gene <u>c</u>o-regulation (TACO). TACO is tailored for TWAS applications by taking the gene-level TWAS summary statistics from multiple populations as input and producing an improved TWAS for an under-represented population. A unique feature of TACO is that it jointly models transcriptome-wide regulatory effects across the genome, which enables the characterization of correlated gene co-regulation patterns across populations. Unlike existing methods that perform single-gene analysis, TACO can borrow gene co-regulation information across populations, effectively boosting the statistical power for an under-represented population. Second, TACO explicitly accounts for polygenic pleiotropic effects through its model design, thereby effectively controlling false-positive rates. Third, TACO only relies on moment conditions, making no assumptions on the distribution of GReX effects. This property not only allows TACO to accommodate a wide range of genetic architectures, but also leads to a closed-form solution, offering computational advantages.

Through simulations based on real genotype data, we show that TACO maintains calibrated type I error in the presence of strong polygenic pleiotropy and consistently improves power when regulatory effects are shared across populations. We then apply TACO to complex traits in East Asian (EAS) and African (AFR) populations using eQTL and GWAS data from global biobanks and genomic consortia. The resulting associations show substantial power gains and strong replication across independent East Asian cohorts. By integrating single-cell eQTL resources [28, 47], TACO further enables cell-type-resolved analyses of blood traits and immune-related diseases, identifying disease genes in relevant cellular contexts. Several representative discoveries map to established or candidate druggable pathways, demonstrating TACO’s potential for trans-ancestry, cell-type-resolved TWAS to support more equitable disease-gene discovery, mechanistic interpretation, and therapeutic target prioritization.

## Results

### Model overview

Standard TWAS analyzes a single ancestry and ignores polygenic pleiotropy, which limits its power in under-represented populations and can inflate its test statistics. TACO addresses both issues within a unified framework (Figure 1). It takes as input the gene-level TWAS summary statistics of two populations, a target under-represented population (such as East Asian) and a larger auxiliary population (such as European), together with their eQTL prediction weights and population-matched reference genotypes (Figure 1A). Building on these standard per-population TWAS outputs, TACO models the cross-population covariance of the marginal TWAS effects as the sum of three components: a genetically regulated expression (GReX) component scaled by gene co-regulation scores, a polygenic-pleiotropy component scaled by gene-SNP correlation scores, and a sample-structure component that absorbs confounding such as population stratification (Figure 1B). Estimating these variance components from genome-wide moment conditions, TACO leverages the GReX correlation across populations to boost power in the target population, while explicitly separating the polygenic pleiotropic component so that the resulting test statistics remain calibrated. Because the estimator uses only first- and second-order moments, it makes no assumption on the distribution of the GReX or pleiotropic effects, ensuring robustness across diverse genetic architectures. Furthermore, this model design admits a closed-form solution, making our method computationally efficient. As such, TACO identifies new genes with high credibility, controls polygenic pleiotropy, and greatly enhances cell-type-specific association analyses (Figure 1C). We describe the full model, derivation of the TACO estimator, and the estimation procedure in the Material and methods section.

**Figure 1.**
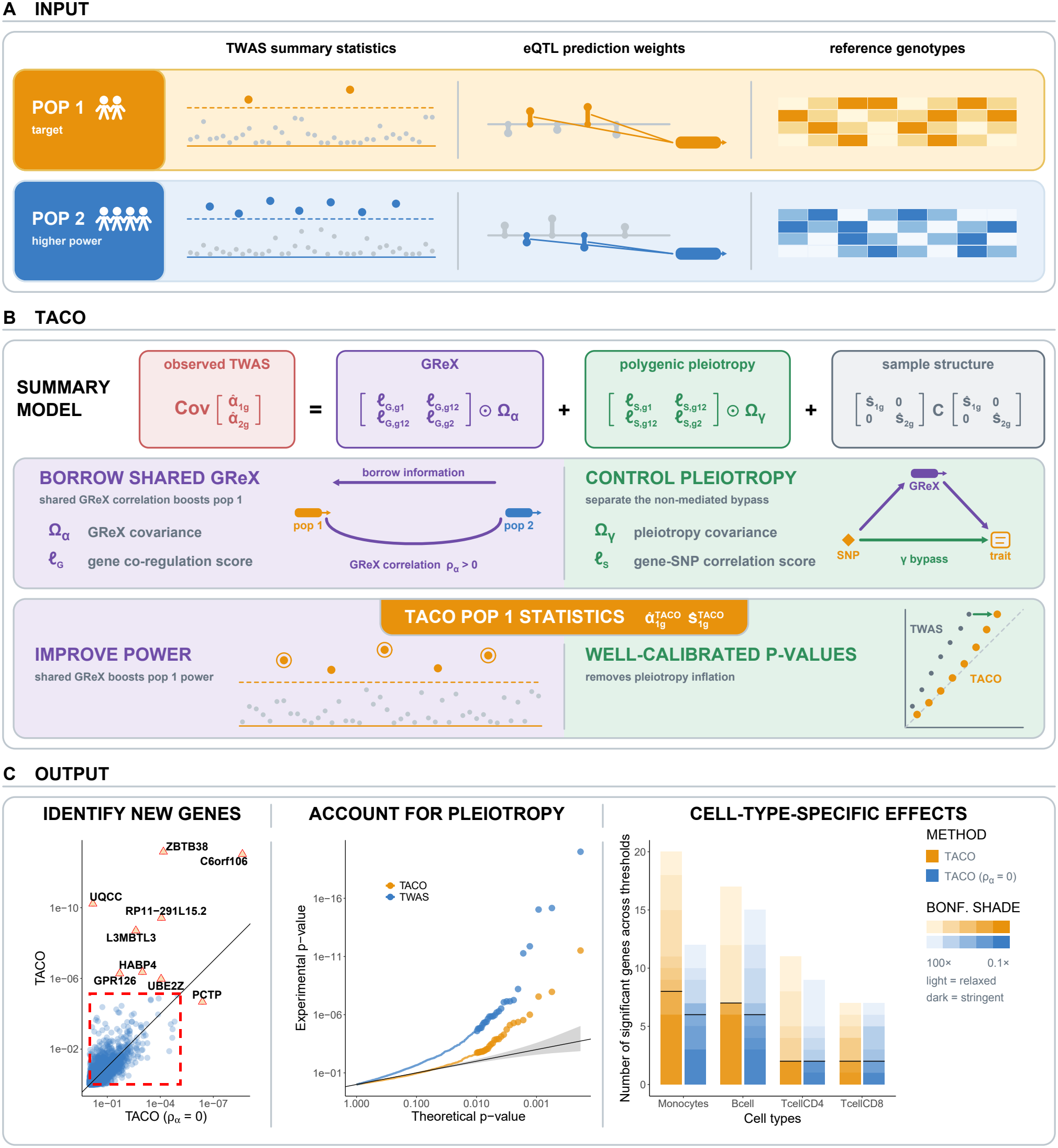
Overview of TACO. A.TACO takes as input cross-population TWAS summary statistics, eQTL prediction weights, and population-matched reference genotypes, for a target under-represented population (population 1) and a larger auxiliary population (population 2). B.TACO decomposes the cross-population covariance of the marginal TWAS effects into a GReX component (**Ω**_*α*_ scaled by the gene co-regulation score *l*_*G*_), a polygenic pleiotropy component (**Ω**_*γ*_ scaled by the gene-SNP correlation score *l*_*S*_), and a sample-structure component. Borrowing the shared GReX correlation *ρ*_*α*_ across populations boosts power, while separating the non-mediated pleiotropic bypass keeps *p* values calibrated. C.TACO identifies new genes, accounts for polygenic pleiotropy, and enables cell-type-specific analyses.

### Simulation study under the null hypothesis

We first conducted comprehensive simulation analyses to examine the performance of TACO by comparing its type I error rate with 7 representative methods, including TWAS, TWAS (with LOG-TRAM *z* scores), TWAS (with MAMA *z* scores), PrediXcan-*ϕ* (with inflation control), Bacon, PMR-Egger, and METRO-Egger. Detailed settings of the compared methods are given in the Material and methods section. To mimic realistic cross-population genetic architectures, we used the genotypes of individuals from a Chinese cohort [9] as the under-represented population (Population 1), and used the genotypes from the European cohort of UKBB as a larger auxiliary population (Population 2). We used 1,000 individuals each from EAS and EUR to serve as the genotypes of eQTL samples. For GWAS data, we considered independent sets of 30,000 individuals from EAS and 150,000 individuals from EUR. We used *p* = 3, 776, 550 SNPs from the autosomes in the HapMap 3 project that were shared between the two populations. Among the protein-coding genes, we focused on those with more than 50 *cis*-SNPs, resulting in *G* = 6,802 genes. To generate the eQTL reference data, we randomly selected 10 causal SNPs from the *cis*-SNPs of each gene, and generated the non-zero eQTL effects with 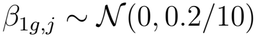 and 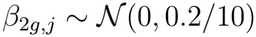 for *j* = 1, …, 10. The gene expression levels were then constructed according to Equation (3). To simulate the phenotype data under the null setting, we first randomly selected *cis*-SNPs from 5% (approximately 350) of the candidate genes to have non-zero pleiotropic effects 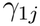 and 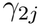, corresponding to about 1/40 of all SNPs (roughly 10,000 SNPs). Then, we generated the non-zero pleiotropic effects with 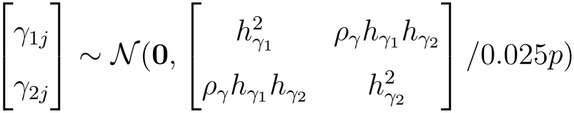 for *j* = 1, …, *p*, where 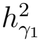 and 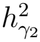 are heritabilities attributed to the pleiotropic effects for the two populations, respectively. We then generated phenotypes with different levels of pleiotropy strength by varying 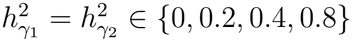 and *ρ*_*γ*_ = 0.8. Given the effect sizes and genotype matrices, we generated the phenotypes under the null according to the following models:

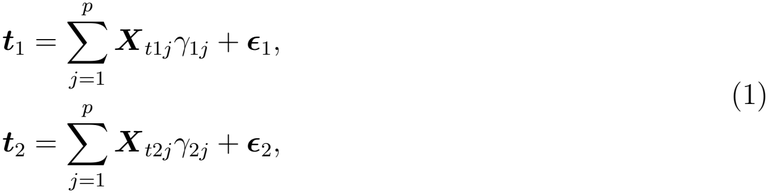

where 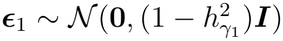 and 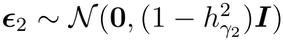. Given the simulated eQTL and GWAS data, we obtained TWAS summary statistics by using PrediXcan. Specifically, we first applied ridge regression to obtain the per-gene eQTL weights 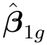 and 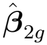; then used the estimated weights to construct predicted gene expression levels in GWAS samples, and lastly conducted a marginal regression between the phenotypes and predicted expression levels to obtain the marginal statistics for each population. For each setting, we conducted 50 simulation replicates.

Figure 2A shows the type I error control under the nominal level of 0.05. As expected, only TACO and PrediXcan-*ϕ* produced well-controlled type I error rates across all settings of pleiotropy strength. In contrast, existing methods, including TWAS, TWAS (with LOG-TRAM *z* scores), TWAS (with MAMA *z* scores), Bacon, PMR-Egger, and METRO-Egger, could not control the type I error rate when 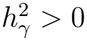. They showed increasingly inflated type I error rates as pleiotropy strength increased, as they could not distinguish between the pleiotropic effects and the GReX effects. For example, the standard TWAS already exhibited inflation when the proportion of variance explained by pleiotropy was 0.2, and the inflation became progressively more severe with higher pleiotropy, with the error rate reaching as high as 10.6%. Although PMR-Egger and METRO-Egger were slightly conservative in the absence of pleiotropy 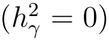, their type I error rates exceeded the nominal level as pleiotropy strength increased, because they imposed a strong assumption that a substantial proportion of polygenic effects has the same effect direction. To investigate TACO’s performance, we also included a special version that sets **Ω**_*γ*_ = 0, which forced TACO to ignore the pleiotropy. The results showed that this simplistic version showed a similar inflation pattern to TWAS, suggesting the importance of pleiotropy control in TACO’s framework. We also considered alternative null simulation scenarios. First, we considered the case where the GReX component in Population 1 was set to zero while that in Population 2 was nonzero, with the results provided in Supplementary Figure S1B. Second, we further examined the case where polygenic pleiotropy was not sparse, but instead uniformly distributed across all SNPs, as summarized in Supplementary Figure S5. Similar results were obtained under both settings. Parameter estimation results for both sparse and dense pleiotropy settings are provided in Supplementary Figures S4A and S8A.

**Figure 2.**
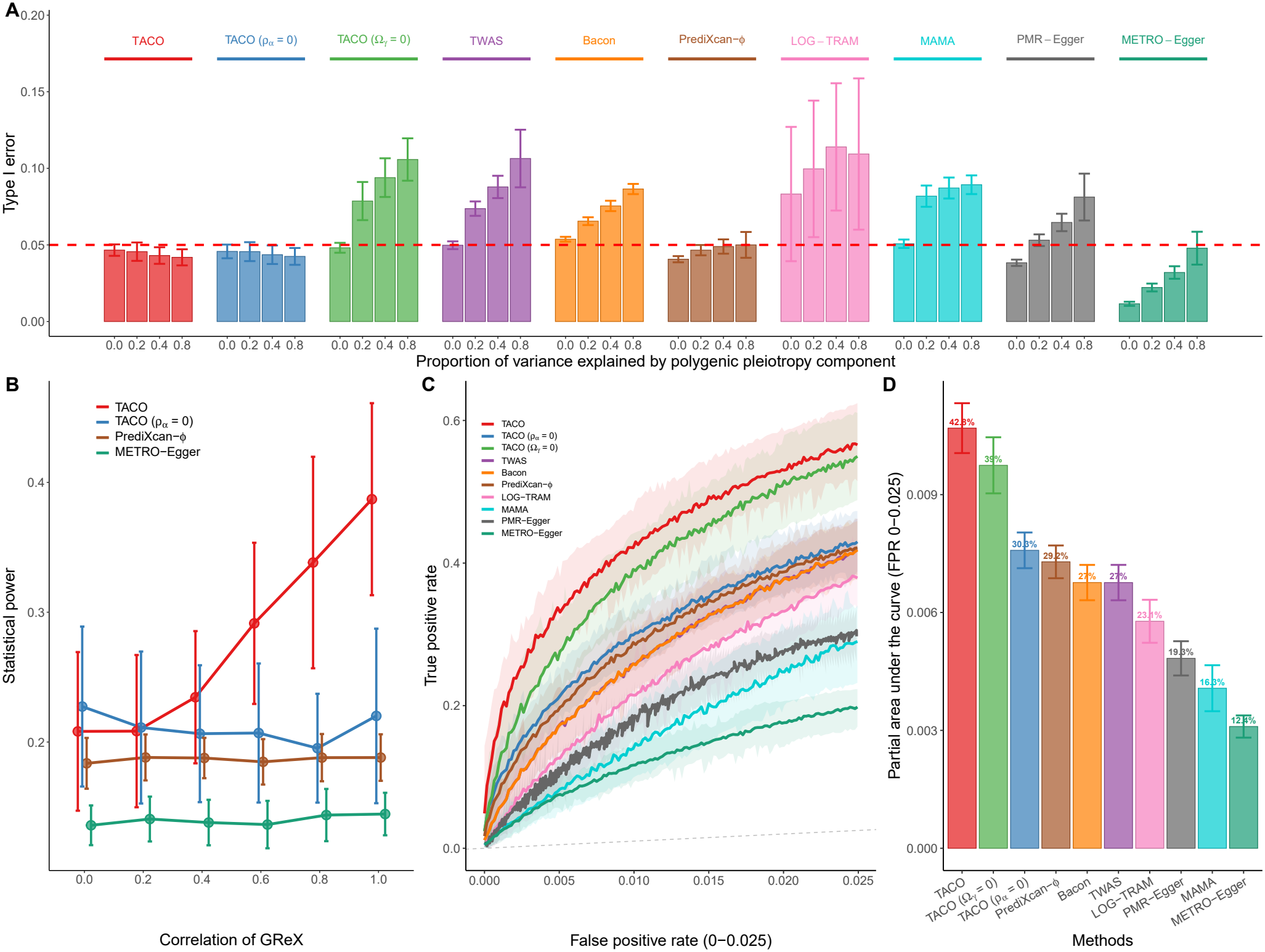
Comparisons among TACO, TACO (*ρ*_*α*_ = 0), TACO (**Ω**_*γ*_ = 0), standard TWAS, Bacon, PrediXcan-*ϕ*, TWAS with LOG-TRAM output, TWAS with MAMA output, PMR-Egger, and METRO-Egger in simulation studies across different genetic architectures. A.Under the null scenario (GReX variance component = 0), type I error rates for the target population are evaluated across TACO and nine alternative approaches, including TACO (*ρ*_*α*_ = 0), TACO (**Ω**_*γ*_ = 0), TWAS, Bacon, PrediXcan-*ϕ*, LOG-TRAM, MAMA, PMR-Egger, and METRO-Egger, while varying pleiotropy variance components. The red dashed line indicates the 0.05 threshold. B.Under the non-null scenario (GReX variance component ≠ 0), statistical power for the target population is assessed for four methods, including TACO, TACO (*ρ*_*α*_ = 0), PrediXcan-*ϕ* and METRO-Egger, while varying the GReX correlation component (only including the well-calibrated methods from A). C.Under the non-null scenario, partial ROC curves (FPR range: 0 to 0.025) for TACO and nine alternative approaches (GReX correlation = 0.8). D.Under the non-null scenario, partial AUC plots (FPR range: 0 to 0.025, *ρ*_*α*_ = 0.8) are presented for TACO and nine alternative approaches. Error bars in all four panels represent 50 replications.

### Simulation study under the alternative hypothesis

We next evaluated the power of the compared methods. We followed the same procedure as in the null setting to generate eQTL weights and pleiotropy effects while allowing the GReX effects to be non-zero. Among the *G* = 6,802 genes, we randomly selected 10% to have non-zero gene-level effects and generated their effect sizes from 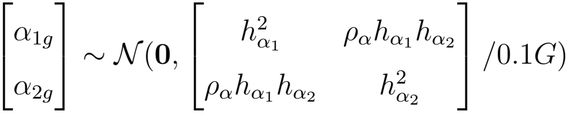, where 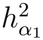 and 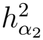 were heritabilities attributed to GReX effects and *ρ*_*α*_ was the correlation of GReX effects between populations. We considered 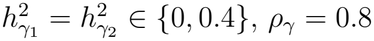 and 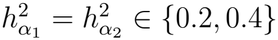, and varied *ρ*_*α*_ ∈ {0, 0.2, 0.4, 0.6, 0.8, 1}, thereby mimicking different levels of cross-population correlation of GReX effects. Given the GReX effects, the phenotypes were generated with the following models

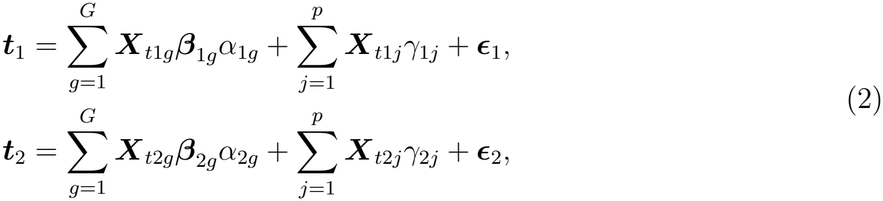

where 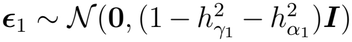 and 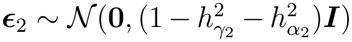. For each setting, we generated 50 replicates.

We first focused on the four methods that exhibited well-calibrated *p* values under the null settings, including TACO, TACO (*ρ*_*α*_ = 0), PrediXcan-*ϕ* (with inflation control) and METRO-Egger. We reported the statistical power as the proportion of causal genes in the EAS population with a *p* value below 0.05/6,802 using Bonferroni correction (Figure 2B and Supplementary Figure S2). Among the four methods, TACO had the highest power across all settings. For example, when 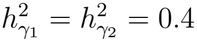 and 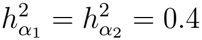 (Figure 2B), TACO consistently improved the statistical power as *ρ*_*α*_ increased, reaching 29.1% when *ρ*_*α*_ = 0.6. When *ρ*_*α*_ approached 1, TACO further boosted the power to 38.7%. In contrast, PrediXcan-*ϕ* had a statistical power of only ∼20% regardless of *ρ*_*α*_, as it could not leverage the information from EUR samples. When we forced *ρ*_*α*_ to be 0 in TACO, it exhibited a similar pattern to PrediXcan-*ϕ*. The full results are shown in Supplementary Figure S2. These simulation results indicate that TACO can effectively utilize the shared gene co-regulation patterns across populations to improve power. To fairly compare the power of all methods, including those with inflated type I error, we generated the partial receiver operating characteristic (pROC) curve, and evaluated the corresponding partial area under the curve (pAUC). This allowed us to compare the power of all methods under the true false positive rate (FPR). We focused on the pROC within a false positive rate range of [0, 0.025], as the model performance with a stringent FPR (e.g., under Bonferroni correction) was usually of interest in real applications. The pROC and pAUC were summarized in Figures 2C and D for *ρ*_*α*_ = 0.8 and Supplementary Figure S3 for other settings. Clearly, TACO was the overall winner across all settings. For example, when *ρ*_*α*_ = 0.8, TACO (red) achieved the best performance among all methods with a pAUC of 42.8%. In contrast, without modeling the pleiotropic effects, TACO (**Ω**_*γ*_ = 0) failed to control the type I error rate, reducing the pAUC to 39.0%. As expected, TACO (*ρ*_*α*_ = 0) (blue) reduced to PrediXcan-*ϕ* (brown) with a pAUC of ≈ 30% and 29.2%, respectively. Because Bacon performed pleiotropy control by simply rescaling the TWAS *z* scores, which compresses both FPR and TPR, it was almost identical to the standard TWAS (pAUC ≈ 27%). The cross-population meta-analysis methods, LOG-TRAM (pink, pAUC ≈ 23.1%) and MAMA (cyan, pAUC ≈ 16.3%), together with the multi-ancestry and pleiotropy-aware methods PMR-Egger (gray, pAUC ≈ 19.3%) and METRO-Egger (dark green, pAUC ≈ 17.7%), performed the worst, likely because none of them fully models polygenic pleiotropy and they therefore produced false positives by incorrectly borrowing information from the correlated pleiotropic effects. In addition to the main simulation setting, we have also considered a dense setting of pleiotropic effects where polygenic pleiotropy effects were distributed across all SNPs (Supplementary Figures S6 and S7), which yielded similar conclusions. Parameter estimation results for both sparse and dense pleiotropy settings are provided in Supplementary Figures S4B and S8B. Beyond these settings, we further assessed the robustness of TACO to a range of departures from the default genetic architecture in our main analysis, including various *cis*-genetic architectures of gene expression, non-Gaussian effect-size distributions, heterogeneous GReX effects across the genome, near-zero cross-ancestry GReX correlation, and the use of an external LD reference panel. As summarized in Supplementary Note Section 3.11, TACO demonstrated strong robustness to these settings.

### Application of TACO to the East Asian population with the BBJ cohort

To evaluate the performance of TACO on real data, we applied TACO to summary statistics of 29 traits from BBJ and UKBB, covering categories such as metabolic, blood, liver, and kidney traits. The sample sizes of BBJ ranged from approximately 80,000 to 180,000, while those of UKBB ranged from approximately 300,000 to 400,000. Detailed information on the datasets is provided in the Supplementary Materials. The eQTL weights were obtained from the MESA cohort, which were generated by elastic net using 104 samples for EAS and 528 samples for EUR. We constructed gene co-regulation scores and gene-SNP correlation scores by using the genotypes from the TGP, consisting of 585 EAS samples and 633 EUR samples. We used overlapping SNPs and genes across all datasets, resulting in approximately 3,000 genes retained. Parameter estimation results are summarized in Supplementary Table S7. We observed that the proportion of variance explained by GReX was generally smaller, mostly ranging from 0.01 to 0.04, while the proportion explained by pleiotropy was much larger, typically between 0.03 and 0.12 (Supplementary Figure S9A). The proportion of total heritability attributed to GReX was only around 10 to 20%, which is in agreement with the findings from previous reports [8, 70]. As shown in Figure 3C, the cross-population correlation of the GReX component for each trait typically ranged from 0.2 to 0.7 and was generally above 0.5, suggesting the substantial sharing of genetic regulatory mechanisms across populations. Therefore, it is essential to leverage the cross-population gene co-regulation architectures to improve TWAS.

**Figure 3.**
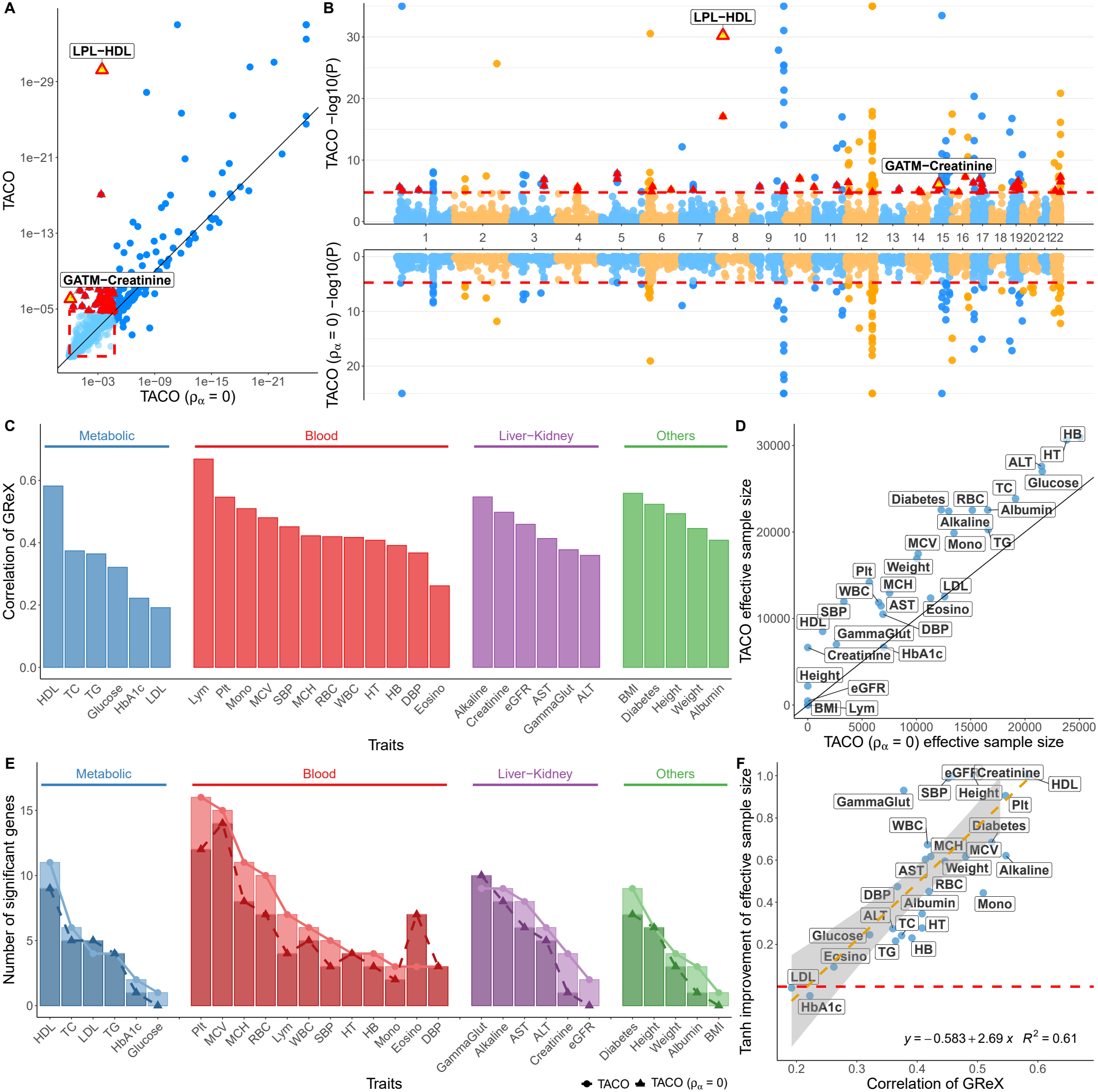
Analysis results obtained by applying TACO to combine the BBJ and UKBB GWAS summary statistics of 29 traits A.Scatter plot of − log_10_(*p*) values for all genes across the 29 traits, with the x-axis representing TACO (*ρ*_*α*_ = 0) and the y-axis representing TACO. The black line denotes equal *p* values, the red dashed line marks the Bonferroni threshold, and red triangles indicate newly identified genes by TACO compared to TACO (*ρ*_*α*_ = 0). B.Manhattan plots of − log_10_(*p*) values for all genes across the 29 traits, with the upper panel showing TACO results and the lower panel showing TACO (*ρ*_*α*_ = 0). The x-axis represents the 22 chromosomes. The red dashed line marks the Bonferroni significance threshold, and red triangles indicate newly identified genes by TACO compared to TACO (*ρ*_*α*_ = 0). C.GReX correlation for 29 traits across 4 categories. D. Scatter plot of the effective sample sizes for the 29 traits, with the x-axis representing TACO (*ρ*_*α*_ = 0) and the y-axis representing TACO. The black line indicates equal effective sample sizes. E. Number of significant genes (under Bonferroni threshold) identified for 29 traits across 4 categories. The dashed line denotes the pleiotropy-adjusted single-ancestry TWAS result generated by TACO (*ρ*_*α*_ = 0), and the solid line denotes TACO. F. Relationship between GReX correlation and the hyperbolic tangent (tanh) improvement of effective sample size for the 29 traits. Points above the horizontal red dashed line indicate an improvement in effective sample size. The yellow dashed line represents the linear fit with its 95% confidence interval, and the fitted equation along with the coefficient of determination (*R*^2^) is provided.

We benchmarked TACO against TACO (*ρ*_*α*_ = 0), as both methods produced calibrated *p* values in the presence of polygenic pleiotropy. Across all 29 traits, TACO discovered a total of 176 significantly associated genes, as compared to 143 genes identified by TACO with *ρ*_*α*_ = 0 (Figures 3A-B, Supplementary Figures S9B, S10 and S11). For each trait, Figure 3E shows the number of associated genes identified by TACO (solid line, light + dark color) and TACO (*ρ*_*α*_ = 0) (dashed line, dark color) under the Bonferroni threshold. It can be seen that TACO identified more significant genes for nearly all traits across categories. To investigate the power gain, we evaluated the effective sample size of TACO versus TACO (*ρ*_*α*_ = 0) as 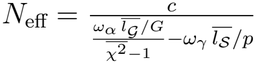, which represents the sample size that would be needed to achieve the observed statistical power. Clearly, TACO yielded improved effective sample sizes across all categories of phenotypes (Figure 3D). Notably, when the correlation of GReX effects exceeded 0.25, attaining the level of power achieved by TACO would have required an increase in the original GWAS sample size ranging from 9% (for eosinophil count (Eosino) with GReX correlation = 0.26) to 521% (for high-density lipoprotein cholesterol (HDL) with GReX correlation = 0.58). We note that this power gain was attributed to the correlated GReX effects between populations, as shown in Figure 3F. A linear regression across all traits revealed that the improvement in effective sample size generally increased with higher GReX correlation (*R*^2^ = 0.61). This was consistent with the observation in our simulation studies (Figure 2B). For example, HDL had the greatest sharing of co-regulation patterns among all metabolic traits. This information was leveraged by TACO to improve TWAS, identifying (11 − 9)*/*9 = 22.2% more associated genes, equivalent to a 521% increase in the original GWAS sample size from 1,369 to 8,506.

Many of the genes uniquely identified by TACO are biologically relevant to the trait of interest. For example, TACO uniquely identified *LPL* as associated with HDL (*p* = 5.78 × 10^*−*31^), which is strongly consistent with established lipoprotein biology: *LPL* hydrolyzes triglycerides in chylomicrons/VLDL and the lipolysis process releases surface lipids and apolipoproteins that can be transferred to HDL, promoting HDL formation/remodeling [14]. Human functional genetics supports the expected directionality: Asn291Ser reduces *LPL* catalytic activity and is associated with lower HDL [53], whereas the common S447X variant is associated with higher HDL (and lower triglycerides) in prospective cohorts [29]. As a second example, *GATM* was uniquely identified by TACO to be associated with creatinine (*p* = 8.28 × 10^*−*7^). *GATM* is known to catalyze the rate-limiting step of creatine biosynthesis and is prominently expressed in the kidney (notably proximal tubule), while creatinine is generated from creatine turnover. Therefore, the discovery of the *GATM*-creatinine association was consistent with a creatine-creatinine metabolic pathway that directly impacts creatinine-based renal readouts [52, 29].

### Application of TACO to KoGES for replication study

To validate the associated genes identified by TACO, we conducted a replication study using the two GWAS cohorts with independent EAS samples. Specifically, we applied TACO for TWAS by integrating the smaller KoGES cohort from EAS with UKBB, and validated its output using TWAS of the larger BBJ cohort as validation data. Because the sample size of KoGES was relatively small (approximately 50,000 to 100,000), we attempted to replicate the KoGES results in the larger BBJ dataset. We considered 26 traits, most of which overlapped with those analyzed in BBJ. Parameter estimation results are summarized in Supplementary Table S8.

As shown in Figures 4A-B, TACO consistently identified a larger number of associated genes and achieved greater effective sample sizes across all categories of traits when integrating KoGES with UKBB (more detailed results are provided in Supplementary Figures S12, S13 and S14). To assess the credibility of TACO’s discoveries, we compared the *p* values and *z* scores of the associations identified in KoGES and those obtained with BBJ TWASs. A higher consistency between the *z* scores of discovery and replication cohorts indicates higher credibility of the results. Similarly, a smaller *p* value in the replication cohort suggests that the gene is more likely to represent a true biological signal. As shown in Figure 4C, the associated genes identified by TACO showed more significant *p* values in the replication cohort compared to those identified by EUR TWASs and randomly selected genes, suggesting they are credible discoveries for the EAS population. Furthermore, the genes newly discovered by TACO also exhibited strong association in the replication cohort, implying the improvement of statistical power. The concordance of *z* scores also served as an assessment of replicability. We regressed the *z* scores of genes identified by TACO on their *z* scores in the replication cohort and evaluated the regression slope and *R*^2^ (Figure 4D). We observed a regression slope of 0.746 and *R*^2^ = 0.81. Among the genes identified by TACO, 96.4% (81/84) of them had consistent signs of *z* scores with those in the replication data. This evidence indicated high credibility of TACO’s output.

**Figure 4.**
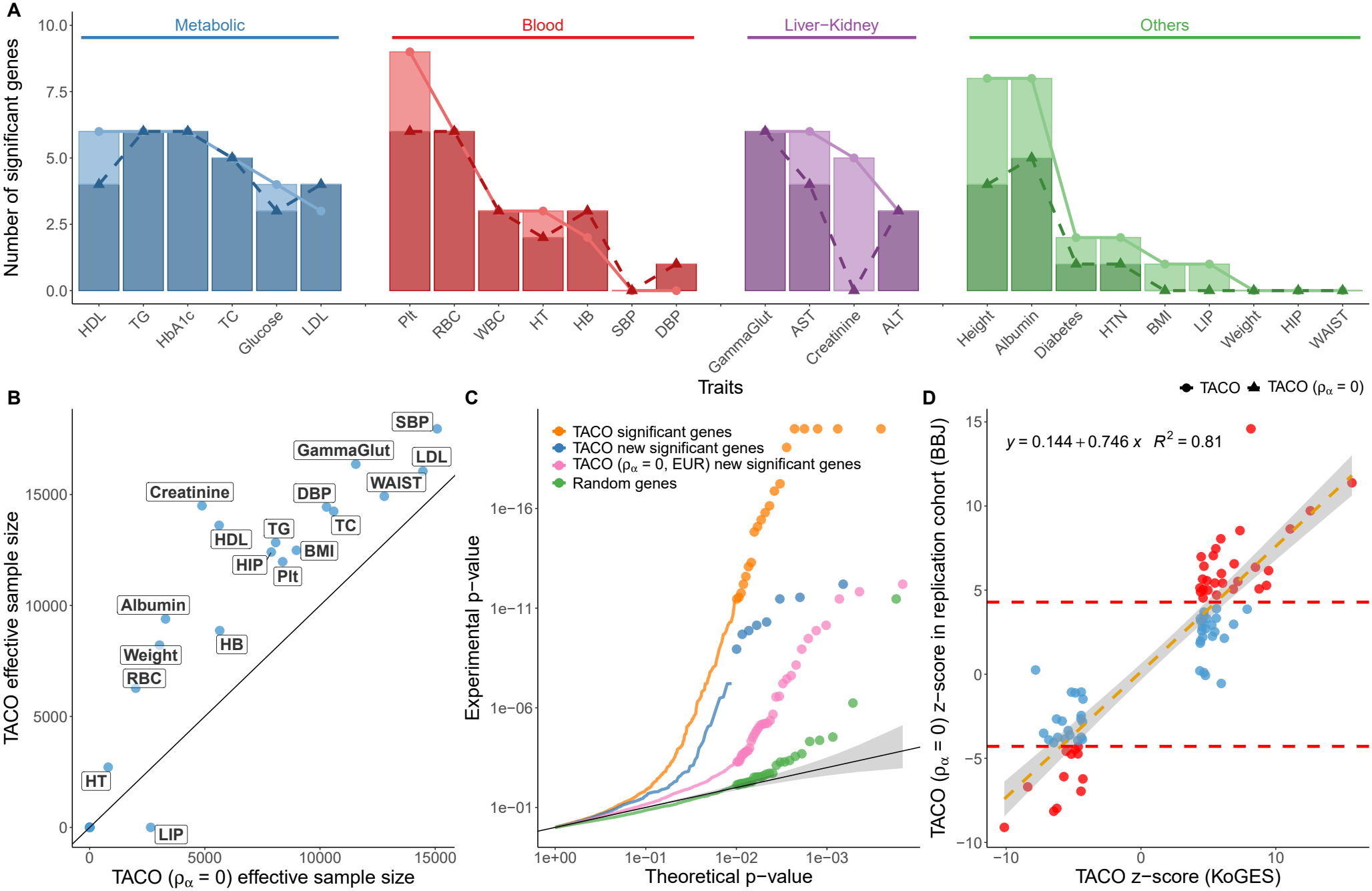
Replication analysis of TACO’s results obtained by integrating KoGES EAS GWASs with UKBB GWASs A.Number of significant genes (under Bonferroni threshold) identified for 26 traits across 4 categories. The dashed line denotes TACO (*ρ*_*α*_ = 0), and the solid line denotes TACO. B.Scatter plot of the effective sample sizes for the 26 traits, with the x-axis representing TACO (*ρ*_*α*_ = 0) and the y-axis representing TACO. The black line indicates equal effective sample sizes. C.Quantile-quantile (QQ) plot of *p* values from the replication study, shown on the −log_10_(*p*) scale. The black dashed line represents equality between theoretical and observed *p* values, and the shaded grey area denotes the 95% confidence interval (CI). The four curves correspond to the *p* values in BBJ for significant genes (under Bonferroni threshold) identified across 26 traits by four approaches: (i) genes identified by TACO in KoGES, (ii) new discoveries by TACO relative to TACO (*ρ*_*α*_ = 0) in KoGES, (iii) genes identified by TACO (*ρ*_*α*_ = 0) in UKBB, and (iv) randomly selected genes. D.Scatter plot of significant *z* scores (Bonferroni threshold) from the replication study. The x-axis represents *z* scores of genes identified by TACO in KoGES (meta with UKBB), and the y-axis represents the *z* scores of these genes replicated in BBJ (using TACO (*ρ*_*α*_ = 0)). The horizontal red dashed line indicates the significance threshold for replicated *z* scores (Bonferroni threshold), while the yellow dashed line denotes the linear fit with its 95% confidence interval, along with the fitted equation and coefficient of determination (*R*^2^).

### Application of TACO to improve cell-type-level TWASs in the East Asian population

Current TWASs have been mostly performed with tissue-level eQTL reference data. Although the emerging cell-type-level eQTL resources offer a higher resolution to study regulatory mechanisms, the cell-type-level TWAS for under-represented populations often lacks statistical power due to limited sample size, restricting its wider application in global populations. In this section, we showed that TACO also enabled more powerful TWASs at the cell type level. We integrated the cross-population GWASs of BBJ and UKBB with the multi-ancestry eQTL reference data to carry out TWASs for 4 blood cell types, including monocytes, B cells, CD4 T cells, and CD8 T cells. For EAS, the eQTL datasets were obtained from the BBJ cohort, with sample sizes of 105, 104, 103, and 103 for the four cell types, respectively. For EUR, eQTLs were taken from the CEDAR cohort [47], with sample sizes of 286, 262, 290, and 277, respectively. We used summary-level eQTL data and applied the pruning-and-thresholding (P+T) method as recommended by OTTERS [17] to transform marginal statistics into eQTL weights. GWAS summary statistics for EAS and EUR were taken from BBJ and UKBB, focusing on 10 traits primarily related to blood phenotypes.

Figure 5C shows the heatmap of the estimated correlations of GReX effects across the ten traits for 4 cell-type level eQTL datasets, where deeper red hues indicate higher correlation values. Consistent with tissue-level observations, the majority of trait-cell type pairs exhibited correlations exceeding 0.2, suggesting the presence of shared cell-type-level co-regulation patterns across populations. Given these promising results, we applied TACO to perform TWASs for EAS at the cell type-level. As illustrated in Figure 5A, TACO consistently identified more significant genes (based on the Bonferroni threshold) for most cell type-trait pairs as compared to standard TWAS. To study the cell type specificity of gene-level associations, we constructed an UpSet plot across all combinations of cell types (Figure 5D). Clearly, TACO consistently yielded a greater number of discoveries. The greatest gain was achieved for the analysis of monocytes, which can be attributed to its higher cross-population correlation of GReX effects across the blood traits (Figure 5B, Supplementary Figures S15-S23). Next, we conducted a detailed investigation of the heterogeneity observed in the monocyte count and lymphocyte count across four cell types (Figure 5E). For monocyte count, TACO identified the largest number of associated genes when using eQTLs derived from monocytes, whereas substantially fewer genes were identified when using eQTLs from B cells, CD4 T cells, or CD8 T cells. This pattern reflects the underlying biological lineage: monocytes belong to the myeloid lineage, whereas B and T cells are part of the lymphoid lineage, two major branches of the immune system. In single-cell RNA sequencing data, these lineages exhibit minimal overlap in marker gene expression and are separated by substantial clustering distances [54]. Interestingly, we observed that biologically relevant cell types tended to have greater regulatory transferability between populations. As shown in the lower-left panel of Figure 5E, we estimated the highest GReX correlation in monocytes for monocyte count 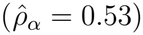, compared with B cells 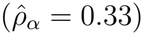, CD4 T cells 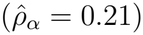, and CD8 T cells 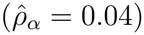, aligned with the biological relevance of lineage-specific regulatory effects. TACO successfully utilized this information to achieve the greatest power improvement in monocytes. A similar pattern was observed in lymphocyte count analysis. Among immune cells, higher GReX correlations were estimated for B cells 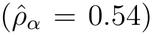 and CD8 T cells 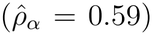 among the analyzed cell types, especially when compared to monocytes 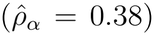, due to their distinct myeloid origin and divergent gene expression profiles (lower-right panels of Figure 5E). Hence, TACO gained more power in B cells when analyzing lymphocyte count.

**Figure 5.**
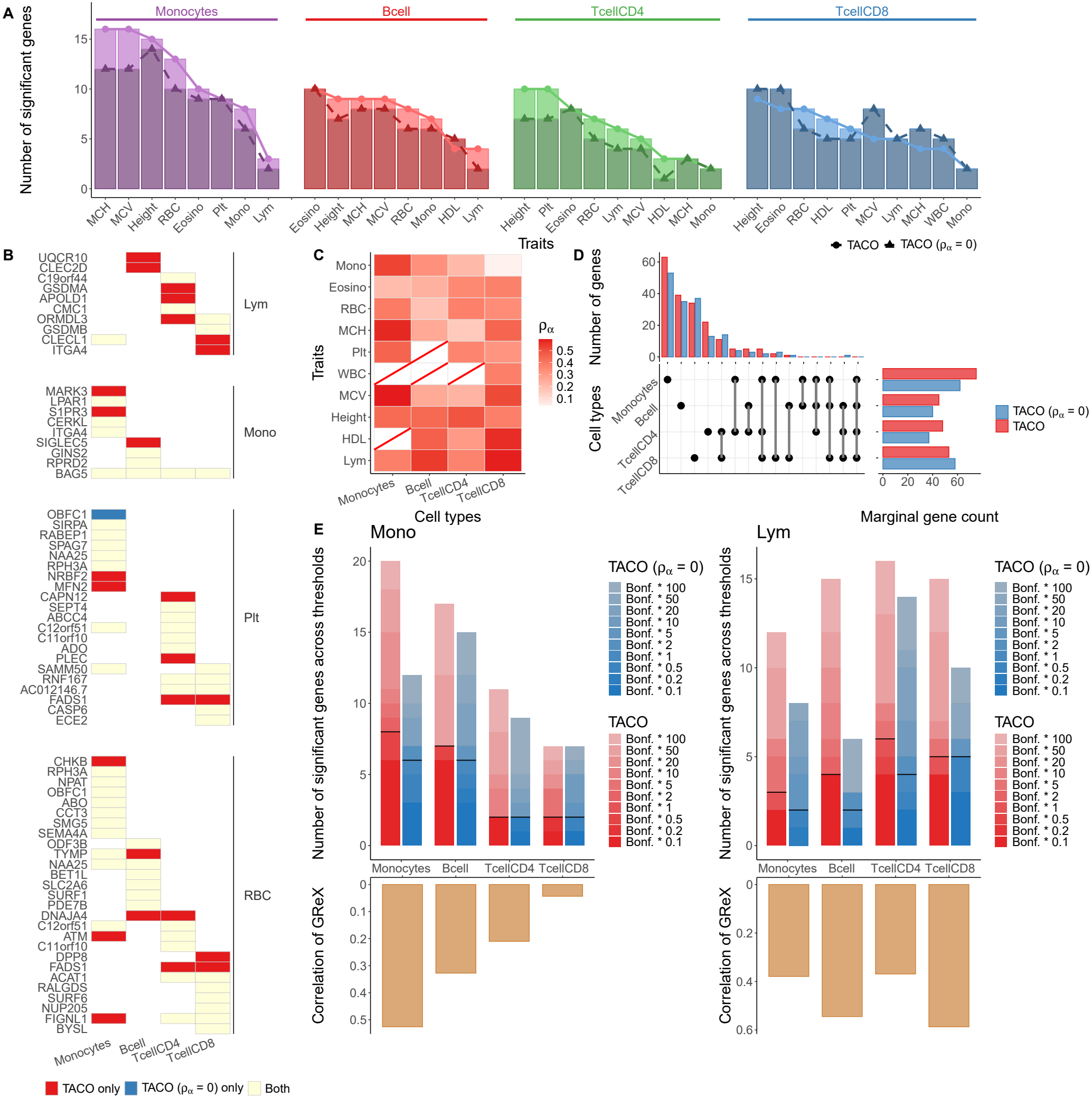
Cell-type-level TWAS analysis results obtained by applying TACO to combine the BBJ and UKBB GWAS summary statistics using the single-cell eQTL data as reference data A.Number of significant genes (under Bonferroni threshold) identified for 10 traits across four cell-type-specific eQTL datasets. The dashed line denotes TACO (*ρ*_*α*_ = 0), and the solid line denotes TACO. B.Summary of genes associated with Lym, Mono, Plt, and RBC across the four cell types (excluding MHC region). Red indicates genes identified only by TACO, blue indicates genes identified only by TACO (*ρ*_*α*_ = 0), and yellow indicates genes identified by both methods. C.Estimated correlations of GReX effects for the 10 traits across the four cell types. Darker red shading indicates higher correlation, while white cells denote missing data. D. UpSet plot of significant genes for 10 traits across the four cell-type-specific eQTL datasets. Blue and red indicate TACO and TACO (*ρ*_*α*_ = 0), respectively. The central panel shows the combinations of the four eQTL datasets, the upper panel shows the number of significant genes for each combination, and the right panel shows the marginal significant gene count for each eQTL dataset. E. Results for the Mono and Lym traits across the four cell-type-specific eQTL datasets. The upper plots show the number of significant genes identified by TACO and TACO (*ρ*_*α*_ = 0) at different thresholds, with the black line indicating the Bonferroni threshold. The lower plots show the GReX correlations for the four cell-type-specific eQTL datasets.

To investigate the cell type-level discoveries, we focused on the genes identified for lymphocyte count (Lym), monocyte count (Mono), platelet count (Plt), and red blood cell count (RBC) (Figure 5B) while excluding those from the Major Histocompatibility Complex (MHC) region [18]. We note that many genes were uniquely identified by TACO. The only gene that was not reported by TACO was *OBFC1* for Plt in the monocytes, for which TACO yielded a *p* value near the significance threshold (*p* = 8.22 × 10^*−*5^, i.e., − log_10_(*p*) = 4.09, which is close to − log_10_(*p*_Bonf._) = 4.69), allowing us to reasonably disregard this discrepancy. For RBC and Plt, TACO newly identified *FADS1* as an associated gene using eQTL in CD4 and CD8 T cells (Supplementary Figure S24). This finding aligns with previous literature. *FADS1* -driven alterations in polyunsaturated fatty acid (PUFA) composition have been shown to influence CD4 T cell differentiation [20]. The polymorphisms in the *FADS1* gene can affect the levels of long-chain PUFAs in RBC membranes including arachidonic acid (AA) and docosahexaenoic acid (DHA) [42]. Besides, TACO newly identified *ATM* as associated with mean corpuscular hemoglobin (MCH) (Supplementary Figures S17 and S25) and *FIGNL1* as associated with mean corpuscular volume (MCV) (Supplementary Figures S18 and S26). The interpretation of these discoveries is mechanistically coherent because monocytes give rise to macrophages that form erythroblastic islands, a bone-marrow niche in which a central macrophage supports late erythroblast maturation and hemoglobinization and clears extruded nuclei during terminal differentiation [12]. Crucially, macrophages derived from peripheral blood monocytes can directly drive erythroid heme/hemoglobin synthesis: in transferrin-free co-culture, macrophage-secreted ferritin is taken up by erythroid precursors, increasing labile iron pools, heme, and hemoglobin synthesis, while blocking macrophage exocytosis or ferritin uptake/processing reduces erythroid growth, providing concrete experimental support for a monocyte/macrophage-mediated iron delivery pathway affecting MCH [38]. For the *ATM* link, there is strong evidence that *ATM* constrains inflammatory output in myeloid cells: activated *ATM*-deficient macrophages show markedly elevated pro-inflammatory cytokines and reactive species, and ROS-triggered *ATM* signaling in human neutrophils suppresses cytokine overproduction, together supporting a plausible route whereby *ATM*-dependent monocyte/macrophage inflammatory tone perturbs the erythroblastic-island environment and shifts hemoglobinization (hence MCH) [58]. For the *FIGNL1* link, *FIGNL1* is a RAD51-binding factor required for efficient homologous recombination DNA repair [71].

### Application of TACO to immune-related diseases at cell-type resolution in the East Asian population

Having shown that TACO improves cell-type-level TWASs for blood-cell traits, we next asked whether the same single-cell eQTL resources could empower the discovery of disease genes at cell-type resolution in the East Asian population. Cell-type resolution is especially informative for dissecting the mechanisms of immune-mediated diseases, yet it is especially difficult to attain in under-represented populations, where the available single-cell eQTL reference panels remain small; TACO addresses this by borrowing cell-type-level gene co-regulation from a larger European reference to empower cell-type-resolved discovery in East Asians. We applied TACO to five immune-related and cardiometabolic diseases with prominent immune components, including asthma, rheumatoid arthritis (RA), inflammatory bowel disease (IBD), coronary artery disease (CAD), and type 2 diabetes (T2D), by integrating large East Asian and European GWAS summary statistics for each disease, obtained from the disease-specific studies listed in Supplementary Table S6, with the same four cell-type-specific eQTL reference panels (CD8 T cells, CD4 T cells, B cells, and monocytes; EAS eQTLs from the BBJ cohort [28] and EUR eQTLs from the CEDAR cohort [47]). As in the previous section, we used summary-level eQTLs transformed into prediction weights with the pruning-and-thresholding (P+T) procedure [17].

Across the five diseases and four cell types, the estimated trans-ancestry GReX correlation 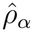 was generally positive (Figure 6B, right column), reaching its highest values for IBD in CD4 T cells 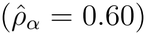, asthma in CD8 T cells 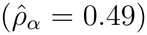, and CAD in monocytes 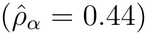, indicating substantial sharing of cell-type-level regulatory effects between populations that TACO can leverage.

**Figure 6.**
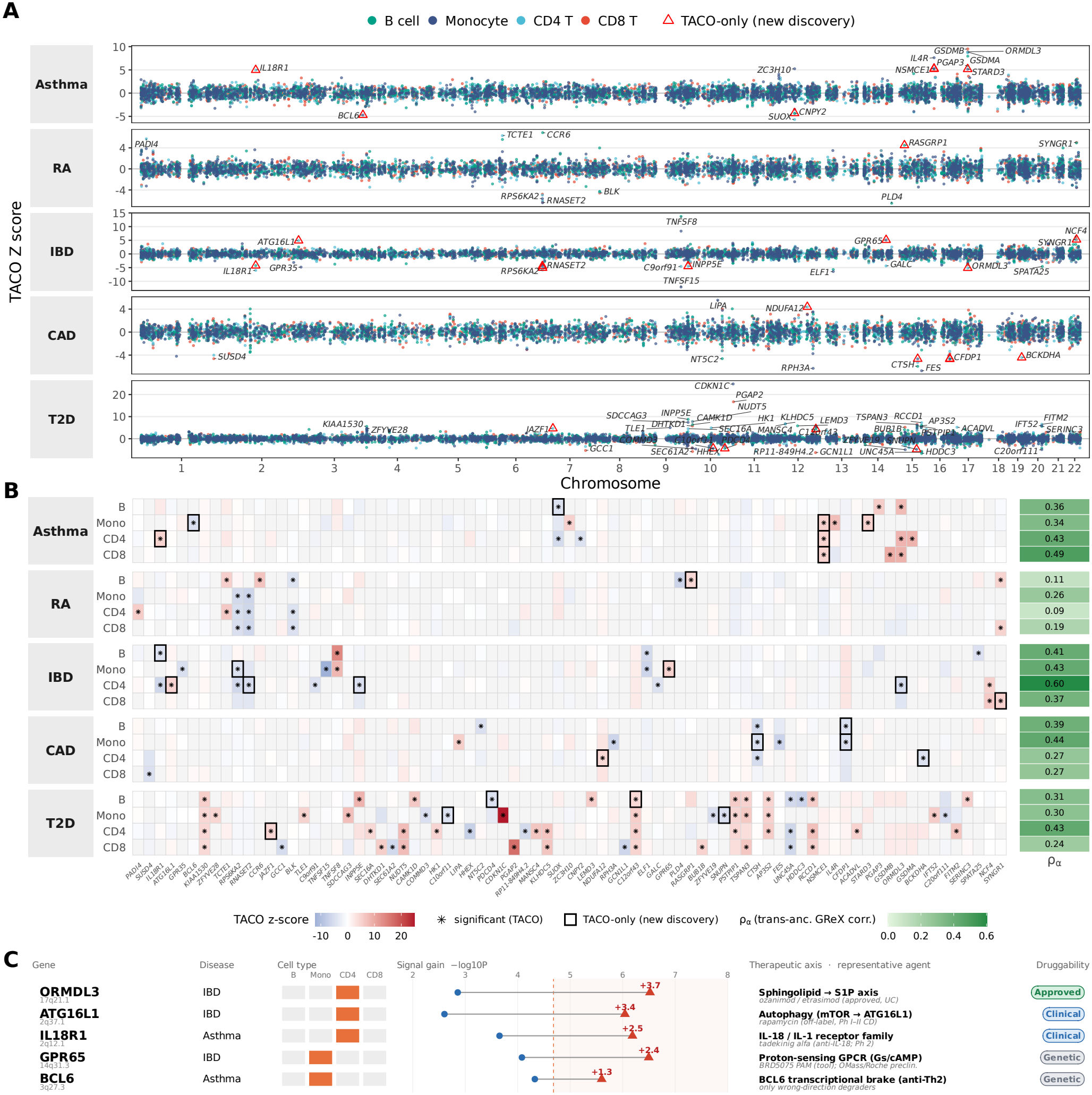
Cell-type-level TWAS of immune-related diseases in East Asians, applying TACO to the BBJ and UKBB GWAS with single-cell eQTL data, for asthma, rheumatoid arthritis (RA), inflammatory bowel disease (IBD), coronary artery disease (CAD) and type 2 diabetes (T2D). A.Manhattan plots of TACO *z* scores across the 22 chromosomes, colored by cell-type eQTL (B cell, monocyte, CD4 T, CD8 T); red triangles mark TACO-only new discoveries relative to the single-ancestry TACO (*ρ*_*α*_ = 0) baseline. B.Heatmap of TACO *z* scores across the four cell types per disease (asterisks, significant; black boxes, TACO-only), with the trans-ancestry GReX correlation 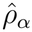 per disease-cell-type pair (green, right). C.Druggability of five representative discoveries: disease, discovery cell type, signal gain (−log_10_(*p*) over the baseline), representative therapeutic axis and agent, and tier (Approved / Clinical / Genetic); these therapeutic links are literature-curated, not TACO outputs.

Consistent with this, TACO identified more disease-associated genes than the pleiotropy-adjusted single-ancestry baseline TACO (*ρ*_*α*_ = 0) for nearly all disease-cell-type combinations, with numerous genes uniquely recovered by TACO (red triangles in Figure 6A; black boxes in Figure 6B).

More importantly, by resolving each association to a specific immune cell type in the East Asian population, TACO’s discoveries point to a number of cell-type-anchored candidate drug targets. We traced each novel discovery made by TACO through a *therapeutic axis*, defined as the gene’s molecular function and the disease pathway it acts in, to a *druggability* assessment, classifying each gene into one of three tiers: *approved*, when an FDA/EMA-approved drug engages the gene or an immediate downstream node of its pathway in an immune or inflammatory indication; *clinical*, when an agent engaging the axis is in clinical trials but not yet approved for it; and *genetic*, when only genetic, functional or preclinical evidence links the gene to disease and no clinical-stage agent acts on it in the disease-relevant direction. Five representative discoveries are summarized in Figure 6C, and the complete annotation, with representative agents and their supporting evidence, is given in Supplementary Note Section 3.12 and Supplementary Figure S27; we emphasize that these therapeutic links are literature-curated and are not themselves outputs of TACO.

TACO uniquely identified a number of genes that were involved in established drug targets in the relevant cellular context. In IBD analysis, TACO’s new discoveries include genes classified as approved and clinical tiers. For example, *ORMDL3* was classified as the approved tier in CD4 T cells. *ORMDL3* is a negative regulator of serine palmitoyltransferase that sets the cellular ceramide and sphingosine-1-phosphate (S1P) pool [60]. The oral S1P-receptor modulators ozanimod and etrasimod are FDA-approved for ulcerative colitis [56]. Therefore, the therapeutic axis of *ORMDL3* is drugged at a downstream node. As a second example, *ATG16L1* identified in CD4 T cells belonged to the clinical tier. This gene is a core autophagy factor whose Crohn’s-disease risk allele T300A increases its caspase-3-mediated cleavage and impairs selective autophagy [48]. The approved mTOR inhibitor sirolimus has been used off-label in refractory Crohn’s disease [44], placing this axis at the clinical stage. An analogous pattern held for asthma, where *IL18R1* detected in CD4 T cells was classified as the clinical tier [45]. Although this gene is not itself drug-bound, it is engaged clinically through its IL-18 ligand by tadekinig alfa in a Phase II trial [21]. TACO also identified a number of novel discoveries falling in the genetic tier and thus constituting novel, cell-type-anchored target hypotheses for follow-up, including the IBD gene *GPR65*, a proton-sensing receptor whose loss-of-function coding variant links lysosomal dysfunction to colitis risk [37], and the asthma gene *BCL6*, a transcriptional repressor of type-2 inflammation [19]. For the remaining diseases (RA, CAD, and T2D), TACO likewise recovered numerous additional associations that the single-ancestry baseline missed; the complete cell-type-resolved results are provided in Supplementary Figures S29, S31, and S32, respectively. Together, these results demonstrate that TACO effectively enhanced the power of high-resolution, cell-type-specific, and therapeutically informative TWASs for immune-related diseases in the East Asian population, a setting in which the single-cell eQTL reference panels are otherwise too small to support such analyses on their own. By borrowing cell-type-level co-regulation from the larger European data, TACO turns these under-powered East Asian resources into cell-type-anchored, translationally meaningful gene discoveries.

### Application of TACO to the African population

We further extended our analysis to the AFR population, demonstrating the generalizability of TACO beyond EAS cohorts. We applied TACO to analyze GWAS summary statistics of 22 traits from AFR, including 19 GWASs from the Pan-UKBB with a sample size of approximately 6,000, as well as GWASs of height with a sample size of 41,389, total cholesterol (TC) with 99,432, and glycated hemoglobin (HbA1c) with 8,101. The AFR eQTL predicted weights were obtained from MESA with a sample size of 334. The reference genotypes were obtained from TGP, comprising 893 AFR samples. After taking the overlap across these datasets, we were able to retain approximately 8,000 to 10,000 genes. Parameter estimation results are summarized in Supplementary Table S9.

Similar to our previous analysis, we summarized the number of associated genes identified by TACO and TACO (*ρ*_*α*_ = 0) across 22 traits from the Pan-UKBB dataset (Figure 7A, Supplementary Figures S33, S34 and S35). As expected, TACO successfully identified more associated genes across different categories. Notably, due to the limited sample size in AFR datasets, the power improvement provided by TACO became even more promising as compared to the BBJ analysis, especially for height, blood and liver-kidney traits. The analysis results of height were summarized in Figures 7B-D. Without correcting for polygenic pleiotropy, TACO (**Ω**_*γ*_ = 0) and TWAS exhibited substantial inflation (Figure 7B). In contrast, both TACO and TACO (*ρ*_*α*_ = 0) effectively control pleiotropy. Furthermore, TACO yielded greater statistical power than TACO (*ρ*_*α*_ = 0) by leveraging the cross-population correlation of GReX effects 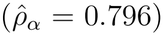. TACO uniquely identified seven novel genes, while only one gene was shared between the two methods (Figures 7C-D). For instance, the shared gene *C6orf106* showed a more significant *p* value under TACO (9.30 × 10^*−*14^ compared to 2.25 × 10^*−*9^). Among the newly identified genes by TACO, *ZBTB38* (Supplementary Figure S36) has been previously validated as significantly associated with height and is known to regulate growth and development through its roles in cell proliferation and epigenetic modulation via DNA methylation [66]. Similarly, *UQCC* (Supplementary Figure S37) maps to the well-established GDF5-UQCC1 height locus [57], where distal regulatory elements modulate GDF5 expression during long-bone development, providing biological support that regulatory variation in this region can influence adult height [10].

**Figure 7.**
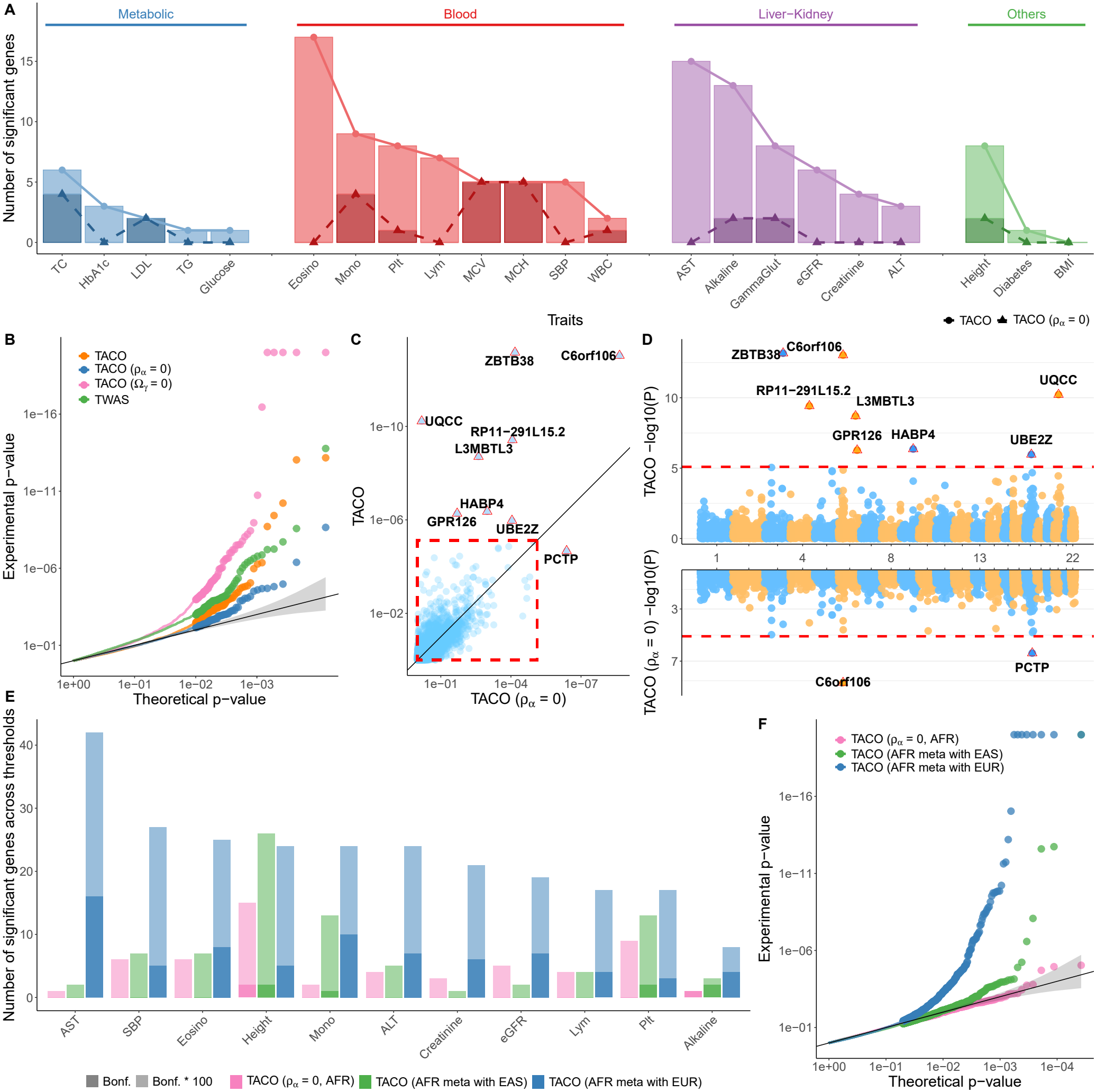
Summary of analysis results obtained by applying TACO to combine the AFR and EUR/EAS GWAS summary statistics of 17 overlapped phenotypes A.Number of significant genes (under Bonferroni threshold) identified for 22 traits across four categories. The dashed line denotes TACO (*ρ*_*α*_ = 0), and the solid line denotes TACO. B.Quantile-quantile (QQ) plot of *p* values for height GWAS in AFR, shown on the −log_10_(*p*) scale. The black dashed line represents equality between theoretical and observed *p* values, and the shaded grey area denotes the 95% confidence interval (CI). The four curves correspond to results from TACO, TACO with *ρ*_*α*_ = 0, TACO with **Ω**_*γ*_ = 0, and TWAS. C.Scatter plot of − log_10_(*p*) values for height GWAS in AFR, with the x-axis representing TACO (*ρ*_*α*_ = 0) and the y-axis representing TACO. The black line denotes equal *p* values, the red dashed line marks the Bonferroni threshold, and red triangles indicate newly discovered genes by TACO or TACO (*ρ*_*α*_ = 0). D. Manhattan plots of − log_10_(*p*) values for height GWAS in AFR, with the upper panel showing TACO results and the lower panel showing TACO (*ρ*_*α*_ = 0). The x-axis represents the 22 chromosomes, and the y-axis represents − log_10_(*p*). The red dashed line marks the Bonferroni significance threshold, and red triangles indicate newly discovered genes by TACO or TACO (*ρ*_*α*_ = 0). E. Number of significant genes for 11 traits using three approaches: TACO (*ρ*_*α*_ = 0), TACO (meta-analyzed with BBJ), and TACO (meta-analyzed with UKBB). F. Quantile-quantile (QQ) plot of *p* values for 11 traits, shown on the − log_10_(*p*) scale. The black dashed line represents equality between theoretical and observed *p* values, and the shaded grey area denotes the 95% confidence interval (CI). The three curves correspond to results from TACO (*ρ*_*α*_ = 0), TACO (meta-analyzed with BBJ), and TACO (meta-analyzed with UKBB).

To evaluate the impact of varying sample sizes of the auxiliary population, we also applied TACO to integrate the GWASs of AFR and the BBJ EAS cohorts, and compared the results with those obtained by combining EUR GWASs. The analysis focused on 11 traits primarily from the Blood and Liver-Kidney categories. Since the strict Bonferroni threshold may yield very few discoveries, we considered an additional relaxed threshold of Bonferroni ×100 to help reveal the underlying patterns more clearly. As expected, TACO’s output also outperformed the original TWAS when the EAS GWASs were combined. However, the power gain was not as much as that achieved by combining the EUR GWASs because of the larger sample size in EUR (Figures 7E-F, Supplementary Figure S38).

## Discussion

In this paper, we have introduced a trans-ancestry TWAS method, TACO, to improve the statistical power of TWASs in an under-represented population by leveraging the shared gene co-regulation architectures across populations. Through our model design, TACO can distinguish between the GReX effect and polygenic pleiotropy, thereby effectively controlling the false positives arising from unmodeled pleiotropic pathways when utilizing the correlation of GReX effects across populations. Through comprehensive simulations, we showed that TACO improved the power of gene-level association mapping and controlled the type I error rates in the presence of pleiotropy. By applying TACO to perform TWASs for 29 complex traits from EAS and EUR, we demonstrated that TACO could achieve substantial power gains and effectively correct for polygenic pleiotropy. In particular, TACO’s outputs could be reproduced in independent studies. By applying TACO to combine AFR GWASs with EAS/EUR GWASs, we showed the generalizability of TACO for integrating different populations. Finally, we demonstrated that TACO could be applied to infer cell-type-level gene associations for under-represented populations by using single-cell eQTL reference data.

The TACO framework needs more investigation in the following directions. First, we assume gene-level polygenicity, whereby each gene contributes a small and additive effect to the phenotype. This assumption is justified by the polygenic architecture of complex traits, but may not be extrapolated to scenarios where a small number of genes exert disproportionately large effects. Second, we used the point estimate of the eQTL weights, which ignores the estimation uncertainty. Such a simplification may lead to suboptimal power, but will not produce false positives [69]. Third, TACO assumes that the GReX effects share a homogeneous genetic architecture across the genome. While this assumption enables efficient estimation, it may overlook local heterogeneity in regulatory architecture [68]. We have performed simulation analysis to show that, while the heterogeneous genetic architectures may lead to reduced power, it would not inflate the type-I error rate of TACO (Supplementary Note Section 3.11). Future extensions of TACO could incorporate hierarchical or mixture models to better capture such heterogeneity, especially in tissue-specific or cell-type-specific contexts.

## Material and methods

### Notation and problem setup

To introduce the TACO framework, we begin with the individual-level eQTL and GWAS data. Without loss of generality, we consider datasets from two populations, where population 1 is the target under-represented (e.g., AFR or EAS) population and population 2 is the population with a larger sample size, typically from European ancestry. Let 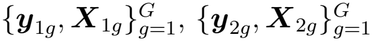 be the eQTL data of *G* genes collected from the two populations, where 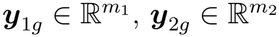 denote the expression levels of the *g*-th gene measured in *m*_1_ and *m*_2_ individuals from populations 1 and 2, respectively, and 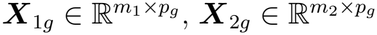 are genotype matrices for *p*_*g*_ variants corresponding to the *g*-th gene’s local *cis*-SNPs (e.g., ±1 Mb around the transcription start site) from populations 1 and 2, respectively. For *g* = 1, …, *G*, we relate the genotypes to gene expression levels with the eQTL models

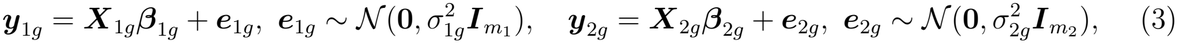

where 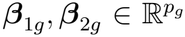 are the vectors of *cis*-eQTL effect sizes for gene *g* in populations 1 and 2, respectively, and ***e***_1*g*_, ***e***_2*g*_ represent independent environmental noise with variances 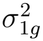 and 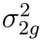.

Additionally, we denote {***t***_1_, ***X***_*t*1_} and {***t***_2_, ***X***_*t*2_} as the GWAS datasets from the two populations, where 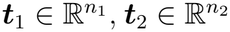 are phenotypes of *n*_1_ and *n*_2_ individuals from the corresponding populations, and 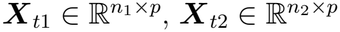 are genotype matrices for *p* variants of a target region from the two populations. The standard TWAS framework typically posits a linear model where the phenotype is determined solely by the GReX, implicitly assuming that all genetic associations are mediated through gene expression. This model is defined for each population as:

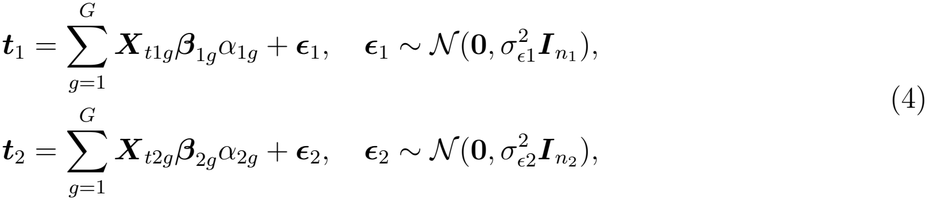

where 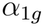 and 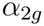 represent the effect of the GReX component on the outcome trait in populations 1 and 2, respectively. Most current TWAS methods are built upon the above model and aim to infer the gene-level association via hypothesis tests 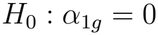 and 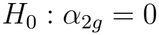. To achieve this, the eQTL weights are first estimated based on Equation (3). Then, these estimates 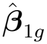 and 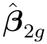 are used to construct the GreX 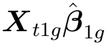 and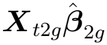 for individuals from the GWAS samples. Assuming that the predicted GReX components 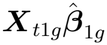 and 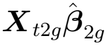 have been standardized to have zero mean and unit variance, the marginal TWAS effect sizes (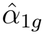 and 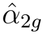) and their standard errors (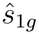 and 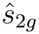) are estimated separately for each population:

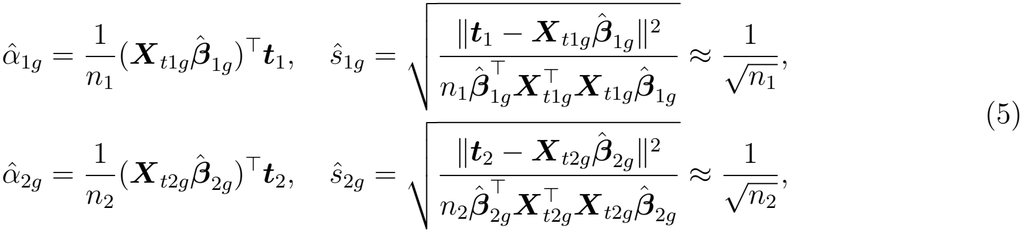

where we assume that the proportion of phenotypic variance attributed to a gene is negligible. Subsequently, the Wald-type tests can be applied to identify the gene-level associations for each population (Supplementary Note Section 3.1). However, such TWAS procedures have three major limitations. First, conventional TWAS methods ignore the correlation between gene-level effects 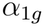 and 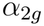, limiting the power of gene discovery for under-represented populations. Second, they do not account for polygenic pleiotropy, leading to false associations. Third, although standard meta-analysis can be employed to combine 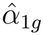 and 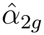, existing methods do not account for the heterogeneity across populations, including the difference in LD patterns and TWAS effect sizes (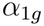 and 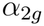).

Given the above limitations, we aim to develop a method for robust and powerful statistical inference on the GReX effect that takes the TWAS summary statistics 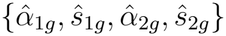 as input and leverages the cross-population correlations of gene-level GReX effects to enhance power while correcting for polygenic pleiotropy.

### Individual-level TACO model

To address these challenges, TACO introduces a unified probabilistic model that integrates standard TWAS outputs from different populations. We model the phenotypes ***t***_1_ and ***t***_2_ by decomposing the total genetic effect into a GReX component and a polygenic pleiotropy component:

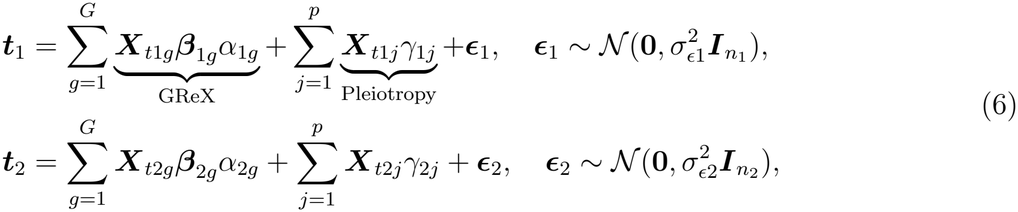

where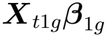 and 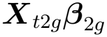 represent the GReX component of gene *g* in the GWAS cohort, 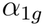 and 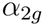 denote the GReX effect of gene *g* on the phenotype, 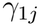 and 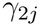 capture the polygenic pleiotropic effect of variant *j* on the phenotype that is not mediated by the expression of the considered genes, and the entries of ***ϵ***_1_ and ***ϵ***_2_ denote the residual error terms, assumed to follow a normal distribution with variances 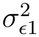 and 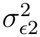. With this formulation, the total genetic effect on the phenotypes can be decomposed into two distinct components: the effects of GreX 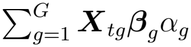 and the polygenic pleiotropic effects that are not mediated by gene expression levels 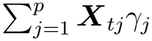. Analogous to the cross-population genetic correlation that quantifies the overall similarity of SNP effects between populations, the correlation of GReX effect Cor 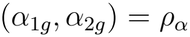 characterizes the sharing of genetic regulatory architectures across the whole genome. A greater *ρ*_*α*_ indicates greater overlap of trait-specific regulatory effects. Therefore, an efficient integration of cross-population regulatory information is expected to benefit TWASs for traits with a high *ρ*_*α*_. Our goal is to perform statistical inference on 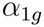 by leveraging the correlation of GReX effect *ρ*_*α*_ across the genome, while accounting for polygenic pleiotropy.

To characterize the sharing of GReX effects between populations, we introduce the following first- and second-order moment conditions of GReX and polygenic effects across populations (Figure 1B):

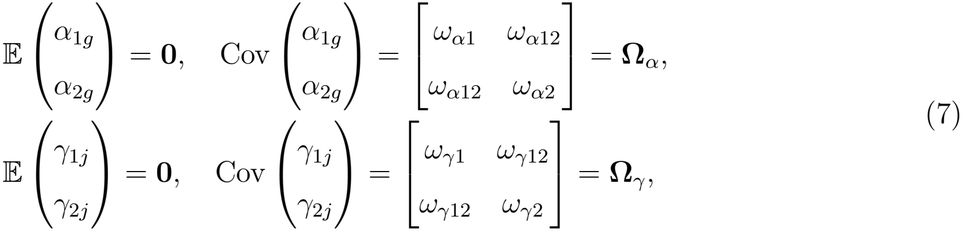

where **Ω**_*α*_ and **Ω**_*γ*_ capture the covariance of GReX and polygenic effects between the two populations, respectively. Their diagonal terms represent the per-gene and per-SNP proportion of variance explained by the GReX of each gene and each SNP, respectively. The off-diagonal terms characterize the per-gene/SNP co-heritability attributed to the GReX and SNPs. The probabilistic structure (7) has three unique properties. First, unlike conventional meta-analysis methods, this flexible assumption allows different populations to have heterogeneous TWAS effects 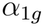 and 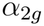 by introducing their own variances *ω*_*α*1_ and *ω*_*α*2_, effectively accounting for the heterogeneity across populations. Second, we can characterize the correlation between GReX effects by the covariance term *ω*_*α*12_. When a set of genes has non-zero GReX effects in both populations, their covariance can be captured by *ω*_*α*12_. When *ω*_*α*12_ is non-zero, the shared regulatory information can be borrowed to improve cross-population TWASs. Third, by explicitly modeling the genetic covariance of GReX **Ω**_*α*_ and the polygenic effects **Ω**_*γ*_, we allow the GReX effects to be effectively dissected from polygenic pleiotropy. As such, TACO is distinguished from most existing TWAS methods that usually ignore polygenic pleiotropy.

### Summary-level TACO model

Individual-level GWAS data may not be easily accessible due to privacy issues. Here, we derive the summary-level TACO model that only requires the widely available TWAS summary data 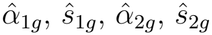 as inputs. Note that these summary statistics are directly obtained by standard TWAS as defined in Equation (5) without accounting for pleiotropic effects. With our formulation of individual-level models (6) and (7), we observe that given the true effects ***α*** and ***γ***, the expected TWAS marginal effects can be written as

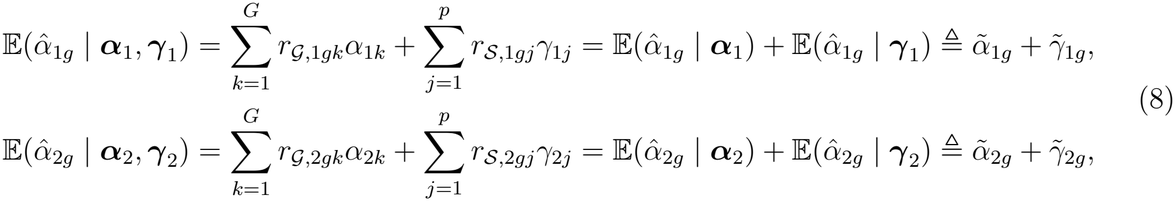

where 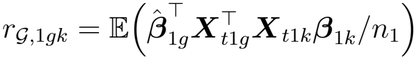 and 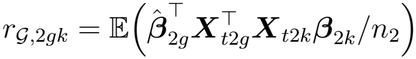 are the correlations between the predicted gene expression levels of gene *g* and the true gene expression levels of gene *k* in the two populations; 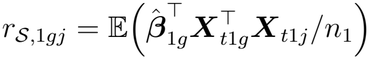 and 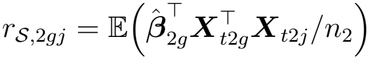 are the correlations between the predicted gene expression levels of gene *g* and the genotypes of SNP *j* in the two populations. From the above equation, it is clear that the marginal TWAS effects obtained from standard TWAS (5) consist of the marginal regulatory effects 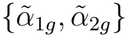 and the marginal pleiotropic effects 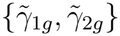. In TACO’s framework, we aim to conduct inference for the true regulatory effects 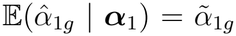 while removing the influence of pleiotropic effects 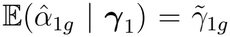 from the standard TWAS estimates. With the above decomposition, we can obtain the following relationship of the observed marginal TWAS effects for gene *g*:

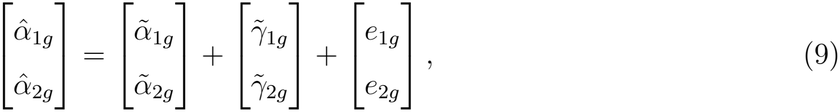

where Var 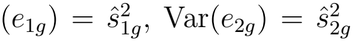 and Cov 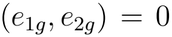 because the two datasets are from different populations.

To establish the probabilistic structure of the summary-level model (9), we first introduce the gene co-regulation scores and the gene-SNP correlation scores. Analogous to LD scores, the gene co-regulation scores are defined as 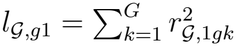 and 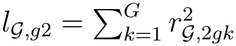 for populations 1 and 2, respectively. We also denote the cross-population gene co-regulation scores as 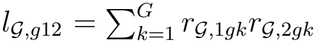. Similarly, we denote 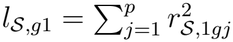 and 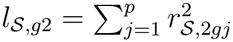 as the gene-SNP correlation scores for the two populations and 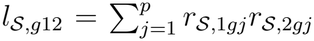 as the cross-population gene-SNP correlation scores. We leave the details of gene co-regulation and gene-SNP correlation scores calculation in Supplementary Note Section 3.2. Given the gene co-regulation and gene-SNP correlation scores, we can obtain the moments of 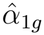 and 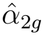:

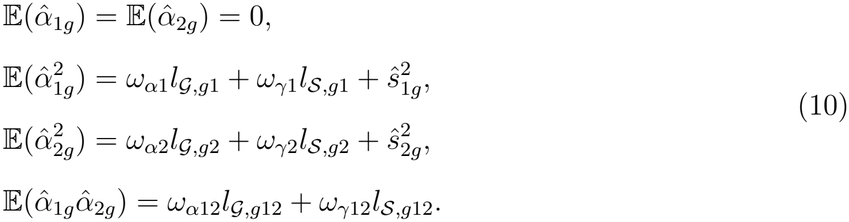

Clearly, the expected squared marginal TWAS effect is the sum of (i) variance induced by true GReX effects propagated through gene-gene correlations, (ii) variance induced by pleiotropic SNP effects propagated through correlations between predicted expression and SNP genotypes, and (iii) a sampling-noise term captured by 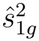 and 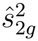. The cross-population moment 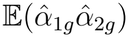 is similarly decomposed into contributions from cross-population covariances of GReX effects and pleiotropic effects. The detailed derivations are given in Supplementary Note Section 3.3. In practice, marginal association statistics can be inflated by confounding factors such as population stratification. Following LD score regression (LDSC) [6, 61], we extend Equation (10) under the genetic drift model to account for such inflation (see Supplementary Note Section 3.4 for detailed derivations):

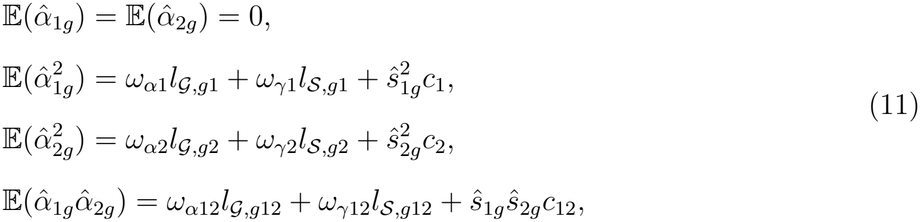

where *c*_1_, *c*_2_, and *c*_12_ are inflation constants capturing the confounding bias [6].

Combining Equations (9) and (11), we can derive the relationship between the observed TWAS marginal effects and the model parameters:

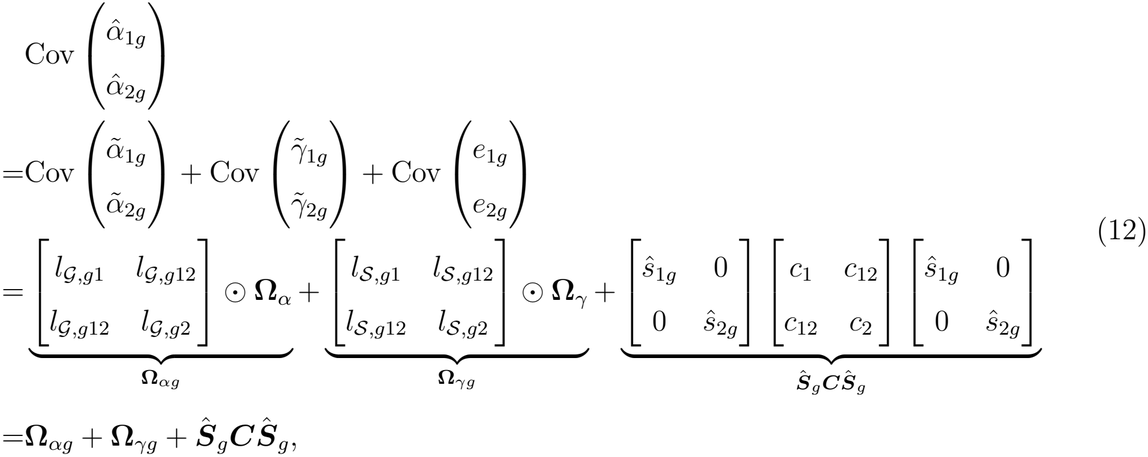

where ⊙ denotes the element-wise product.

### The TACO estimator

We adopt the generalized method of moments (GMM) [62, 68] to derive the TACO estimator of 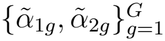, denoted as 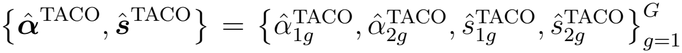. We first obtain the conditional mean and conditional variance:

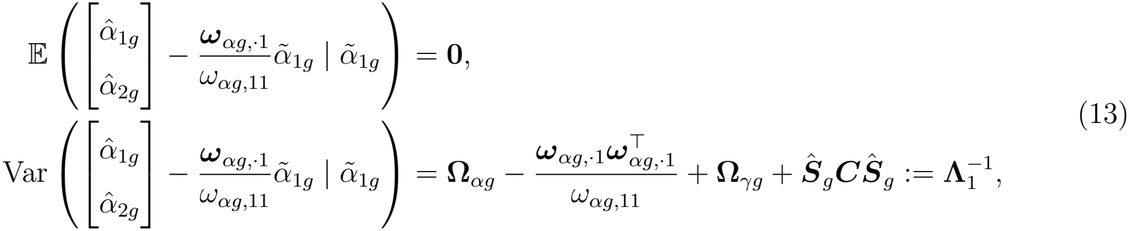

where ***ω***_*αg,·*1_ = [*ω*_*αg*,11_, *ω*_*αg*,12_]^*⊤*^ is the first column of **Ω**_*αg*_. With the above conditional moments, we can define 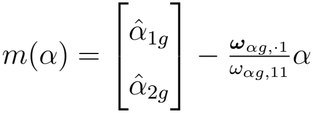, and apply the first moment condition:

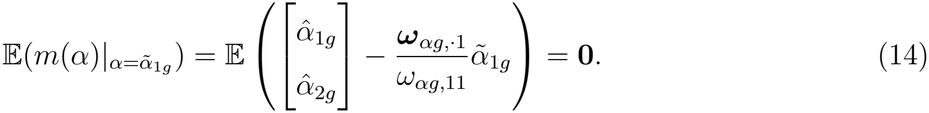

Then, we apply GMM to obtain the TACO estimator (see Supplementary Note Section 3.5 for detailed derivations):

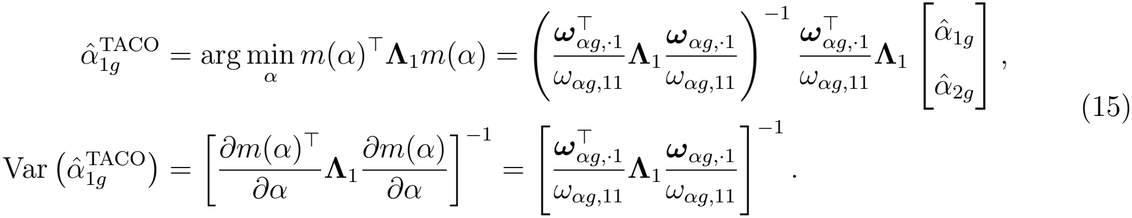

Similarly, we can obtain 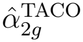 and Var 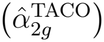. The standard errors are computed by 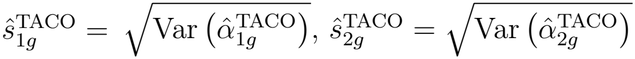. We demonstrate that TACO is the best linear unbiased estimator (BLUE) (Supplementary Note Section 3.6). Furthermore, the standard TWAS estimator can be recovered as a special case within the TACO framework (Supplementary Note Section 3.7).

### Estimation of model parameters

The above TACO estimators rely on model parameters ***θ*** = {*ω*_*α*1_, *ω*_*α*2_, *ω*_*α*12_, *ω*_*γ*1_, *ω*_*γ*2_, *ω*_*γ*12_, *c*_1_, *c*_2_, *c*_12_}. We follow the GCSC regression [61] to obtain the model parameters by constructing the regressions:

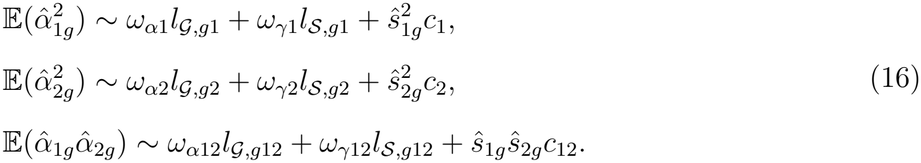

In practice, we regress the squared *z* scores, denoted as 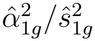, on the gene-gene co-regulation scores 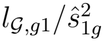 and gene-SNP correlation scores 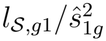 for population 1. For population 2, we regress the squared *z* scores 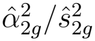 on 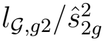 and 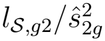. The slopes of the regressions are the estimates of the variance components {*ω*_*α*1_, *ω*_*γ*1_} and {*ω*_*α*2_, *ω*_*γ*2_}, and the intercepts are the estimates of the inflation constants *c*_1_ and *c*_2_. Similarly, we regress the product of *z* scores from the two populations 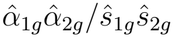 on 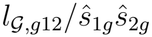 and 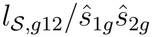. The slopes of the regression are the estimated cross-population covariances of GReX effects and pleiotropic effects {*ω*_*α*12_, *ω*_*γ*12_} and the intercept is the estimate of *c*_12_. Following LDSC [6] and GCSC [61], we estimate the regression coefficients using a weighted least squares approach (Supplementary Note Section 3.8). With the parameter estimates 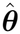 above, we can obtain the final TACO estimator by plugging 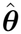 into Equation (15).

### Compared methods

In the simulation study, we compared TACO (Supplementary Note Section 3.9) with a total of 9 methods (Supplementary Note Section 3.10): TACO (*ρ*_*α*_ = 0), TACO (**Ω**_*γ*_ = 0), TWAS [25], TWAS (with LOG-TRAM *z* scores [68]), TWAS (with MAMA *z* scores [62]), PrediXcan-*ϕ* (with inflation control) [41], Bacon [65], PMR-Egger [72], and METRO-Egger [39]. The details of these methods are given below. (i) TACO (*ρ*_*α*_ = 0): a special form of TACO that accounts for pleiotropy but ignores cross-ancestry gene correlation by setting *ρ*_*α*_ to zero, relying solely on single-ancestry information. (ii) TACO (**Ω**_*γ*_ = 0): a special form of TACO that incorporates cross-ancestry gene correlation but omits pleiotropy control by fixing **Ω**_*γ*_ at zero. (iii) TWAS: the standard single-ancestry transcriptome-wide association study [25], using GWAS *z* scores and eQTL prediction weights from the same ancestry. (iv) TWAS (with LOG-TRAM *z* scores): an improved TWAS that uses single-ancestry eQTL weights but replaces GWAS *z* scores with the output of a cross-ancestry meta-analysis method LOG-TRAM [68], which integrates local genomic architecture. (v) TWAS (with MAMA *z* scores): similar to (iv), but the cross-ancestry GWAS *z* scores are obtained from MAMA [62] instead of LOG-TRAM. (vi) PrediXcan-*ϕ*: a single-ancestry approach that corrects for the inflation due to pleiotropy by estimating a gene-level inflation factor *ϕ* for each gene [41]. We refer to this pleiotropy-corrected version of PrediXcan as PrediXcan-*ϕ* throughout the study. (vii) Bacon: a single-ancestry inflation-control method that empirically corrects the distribution of TWAS test statistics by fitting the empirical null distribution [65]. (viii) PMR-Egger: a probabilistic Mendelian randomization method that jointly models the eQTL effects and the GReX effect of a single gene while accounting for horizontal pleiotropy through an Egger-type intercept [72]. (ix) METRO-Egger: the pleiotropy-aware variant of METRO [39], a multi-ancestry TWAS method that aggregates ancestry-specific eQTL prediction models, weighting each ancestry by the predictive accuracy of its expression model; METRO-Egger additionally introduces an Egger-type intercept to absorb directional horizontal pleiotropy, analogous to PMR-Egger.

This design allows us to disentangle the effects of pleiotropy adjustment, cross-ancestry information borrowing, and inflation correction, while benchmarking TACO against standard TWAS, cross-population meta-analysis methods, and recent multi-ancestry and pleiotropy-aware TWAS approaches.

### Data preparation in real data analysis

The real-data analyses include three types of genetic data: (i) multi-ancestry GWAS summary statistics, (ii) population-matched eQTL datasets, and (iii) individual-level reference genotype data from the corresponding populations.

For the GWAS summary statistics, we assembled large-scale data from multiple ancestries. For EUR, we used UK Biobank (UKBB) [7] summary statistics for multiple traits, comprising approximately 400,000 individuals (Supplementary Table S2). For EAS, we used the GWAS data from the BioBank Japan (BBJ), comprising ∼150,000 individuals (Supplementary Table S3) [55] and the Korean Genome and Epidemiology Study (KoGES) comprising ∼70,000 individuals (Supplementary Table S4) [32]. For AFR (Supplementary Table S5), we used the GWAS summary statistics from the Pan-ancestry UK Biobank (Pan-UKBB) dataset [30], which is relatively small (∼6,000 individuals). To supplement this, we incorporated additional AFR GWAS datasets, including glucose and insulin-related traits with sample sizes of ∼10,000 individuals [13], lipid-related traits with ∼100,000 samples [24], and a separate height GWAS with a sample size of ∼50,000 individuals [23].

For the tissue-level eQTL data (Supplementary Table S1), we used the predictive weights obtained from the Multi-Ethnic Study of Atherosclerosis (MESA) database [2], which provides blood eQTL models from multiple populations, including EUR (528 samples), EAS (104 samples), and AFR (334 samples) ancestries. For cell-type-specific eQTLs (Supplementary Table S1), we used summary-level data from the Correlated Expression & Disease Association Research (CEDAR) dataset [47] for EUR ancestry and from the BBJ eQTL resource [28] for EAS ancestry, including CD8 T cells (EUR 277 samples; EAS 103 samples), CD4 T cells (EUR 290 samples; EAS 103 samples), B cells (EUR 262 samples; EAS 104 samples), and monocytes (EUR 286 samples; EAS 105 samples).

TACO also requires population-matched reference genotypes as input. In our analyses, we used the genotypes from the 1000 Genomes Project (TGP) [16] to serve as the reference panel, including 633 EUR samples, 585 EAS samples, and 893 AFR samples.

## Data Availability

All data produced in the present study are available upon reasonable request to the authors
All data produced in the present work are contained in the manuscript
All data produced are available online at https://github.com/JONATHONCHOW/taco

## Data and code availability

The publicly available eQTL and GWAS summary statistics data were obtained from the links summarized in Supplementary Tables S1-S6. The TACO software and source codes in this study are publicly available in the GitHub repository of TACO (https://github.com/JONATHONCHOW/taco).

## Acknowledgments

We acknowledge the following grants: Hong Kong Research Grant Council grants 16307322, 16302823, and 21305525; National Natural Science Foundation of China 12501402; Guangdong Basic and Applied Basic Research Foundation via Shenzhen Research Institute at City University of Hong Kong 2026A1515010402 and 2026A1515060010; Hong Kong Innovation and Technology Fund PRP/066/23FX (Development of Computational and Statistical Methods for Pharmacogenomics by Leveraging Genetic Data). This research was conducted using the UK Biobank resource under application number 96744.

## Declaration of interests

The authors declare no competing interests.

## Web resources

Bacon, https://bioinformaticshome.com/db/tool/bacon

BBJ, https://pheweb.jp

eQTL Catalogue, https://www.ebi.ac.uk/eqtl/

FUSION, http://gusevlab.org/projects/fusion/

GTEx, https://www.gtexportal.org

KoGES, https://koges.leelabsg.org

LDSC, https://github.com/bulik/ldsc

LOG-TRAM, https://github.com/YangLabHKUST/LOG-TRAM

MAGE, https://github.com/mccoy-lab/MAGE

MAMA, https://github.com/JonJala/mama

Pan-UKBB, https://pan.ukbb.broadinstitute.org

PredictDB, https://predictdb.org

TACO, https://github.com/JONATHONCHOW/taco

XPASS, https://github.com/YangLabHKUST/XPASS

## Supplemental information

Supplemental information can be found online at https://github.com/JONATHONCHOW/taco.

## Notes

### Competing Interest Statement

The authors have declared no competing interest.

### Author Declarations

https://pan.ukbb.broadinstitute.org https://pheweb.jp https://koges.leelabsg.org https://www.gtexportal.org https://www.ebi.ac.uk/eqtl/

