## Supplemental Information for "TACO: Leveraging Trans-Ancestry Gene Co-Regulation for Transcriptome-Wide Association Studies"

### 1 Supplementary figures

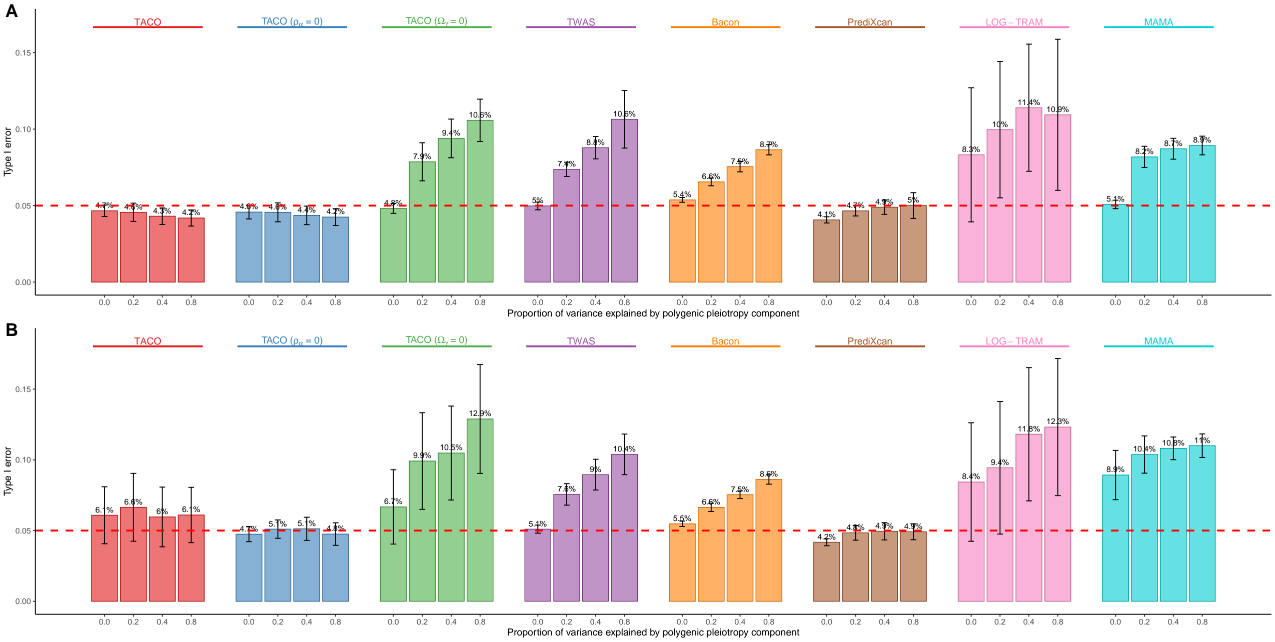

Supplementary Figure S1: Type I error for sparse pleiotropy simulation. A. Null case: both population 1 and population 2 have GReX effects equal to 0. B. Null case: population 1 has GReX effects equal to 0, while population 2 has non-zero GReX effects. In both panels, the different subplots represent varying magnitudes of $h_\gamma^2$.

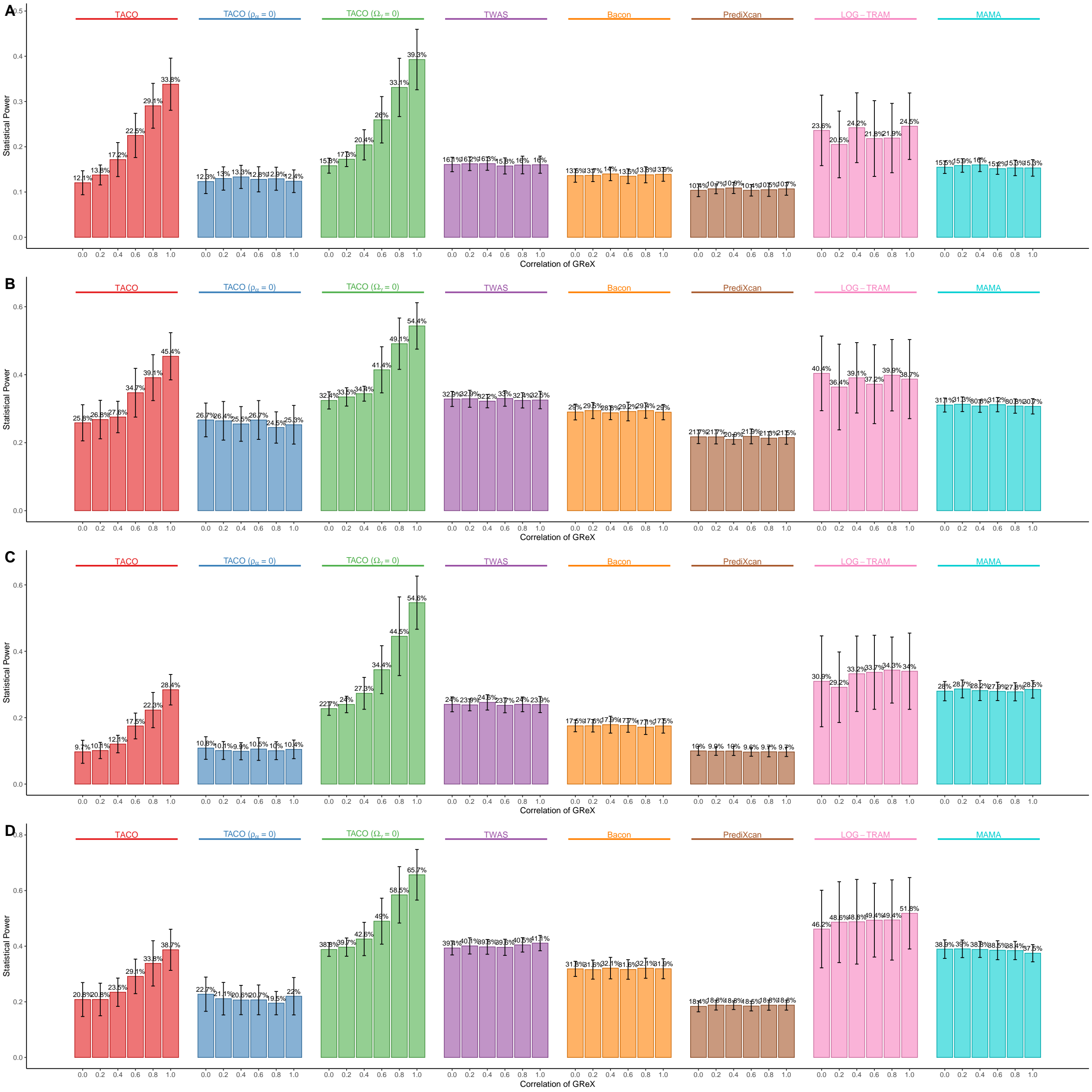

Supplementary Figure S2: Statistical power for sparse pleiotropy simulation. A. Non-null case: $h_\alpha^2 = 0.2$, $h_\gamma^2 = 0$. B. Non-null case: $h_\alpha^2 = 0.4$, $h_\gamma^2 = 0$. C. Non-null case: $h_\alpha^2 = 0.2$, $h_\gamma^2 = 0.4$. D. Non-null case: $h_\alpha^2 = 0.4$, $h_\gamma^2 = 0.4$. In all four panels, the different subplots represent varying levels of $\rho_\alpha$.

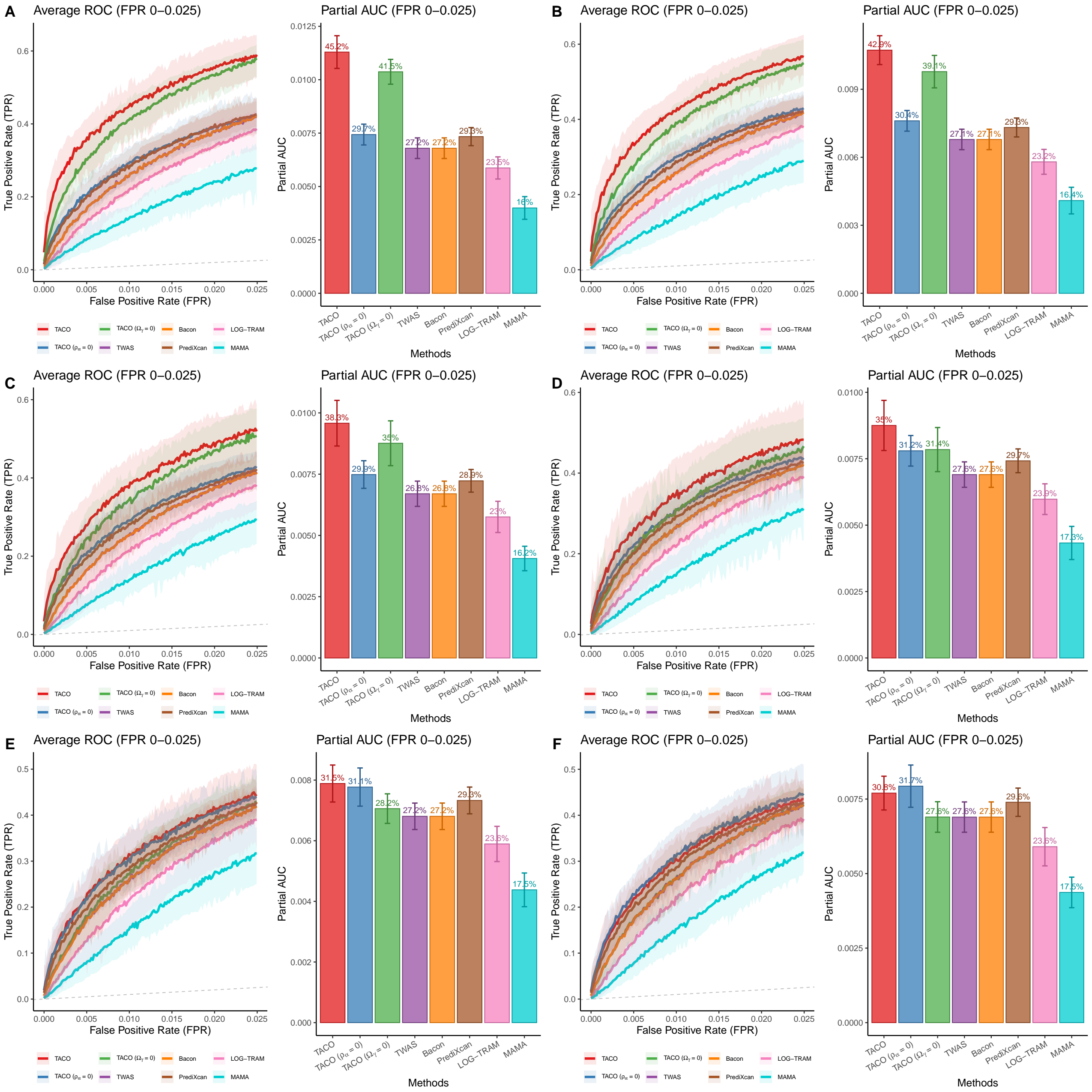

Supplementary Figure S3: pROC and pAUC plots for sparse pleiotropy simulation. $h_\alpha^2 = 0.4$, $h_\gamma^2 = 0.4$. A. $\rho_\alpha = 1$. B. $\rho_\alpha = 0.8$. C. $\rho_\alpha = 0.6$. D. $\rho_\alpha = 0.4$. E. $\rho_\alpha = 0.2$. F. $\rho_\alpha = 0$.

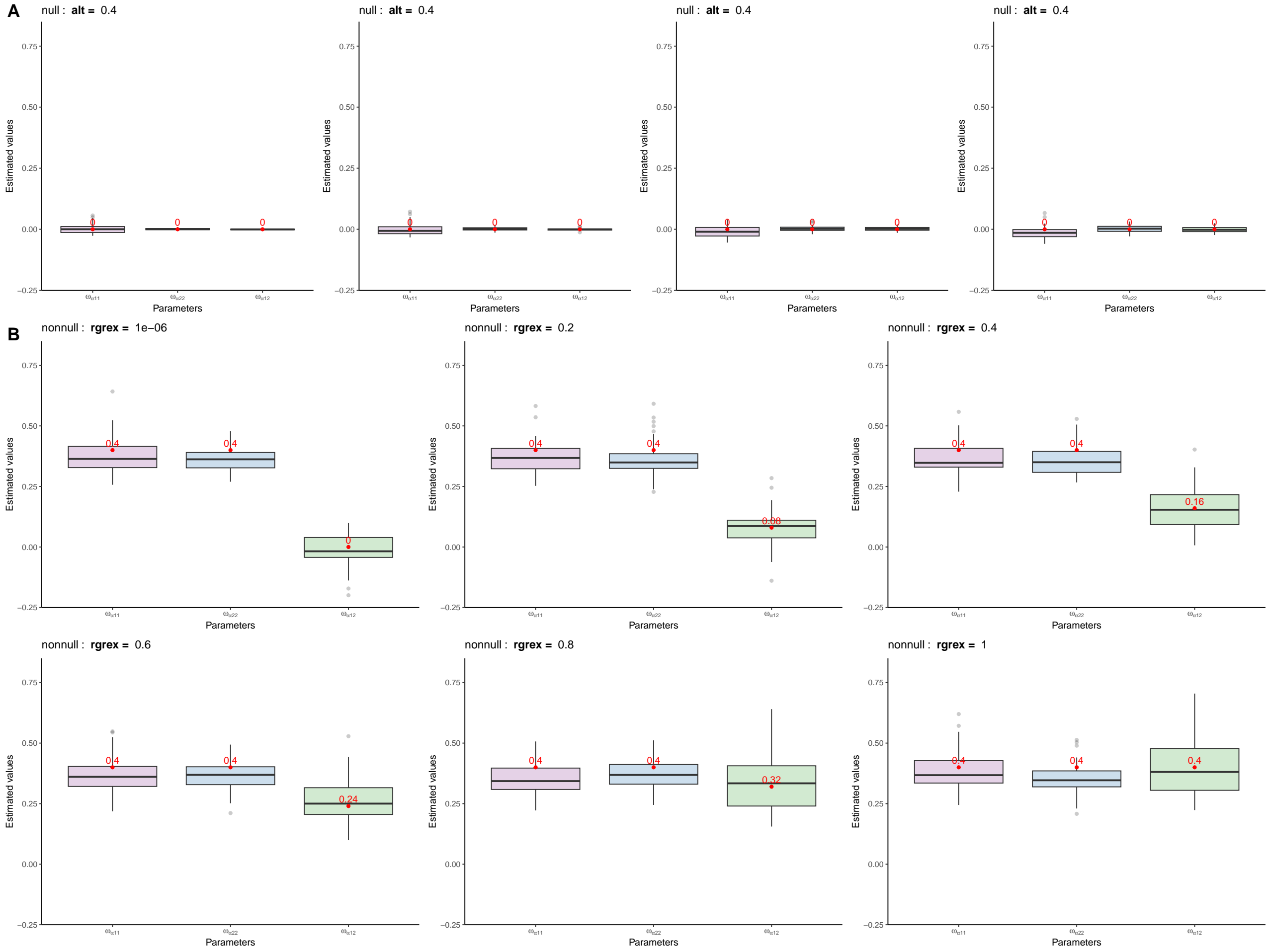

Supplementary Figure S4: Parameter estimation for sparse pleiotropy simulation. A. Null case: each panel represents a different magnitude of $h_{\gamma}^2$. B. Non-null case: each panel represents a different level of $\rho_{\alpha}$.

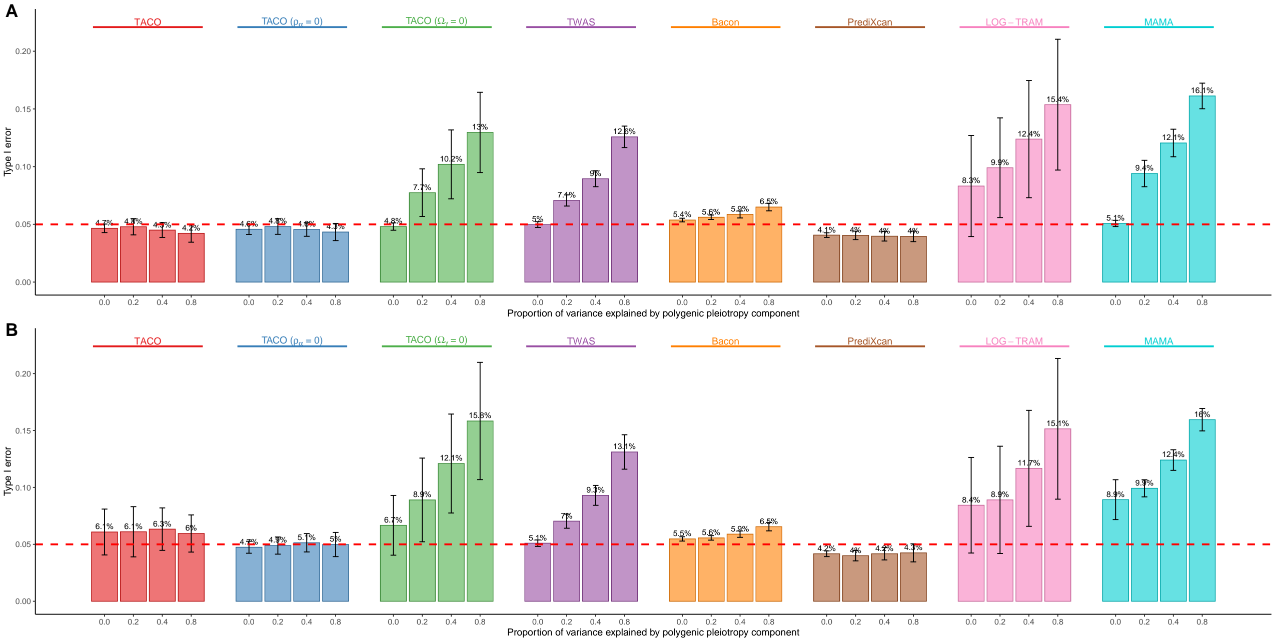

Supplementary Figure S5: Type I error for dense pleiotropy simulation. A. Null case: both population 1 and population 2 have GReX effects equal to 0. B. Null case: population 1 has GReX effects equal to 0, while population 2 has non-zero GReX effects. In both panels, the different subplots represent varying magnitudes of $h^2_\gamma$.

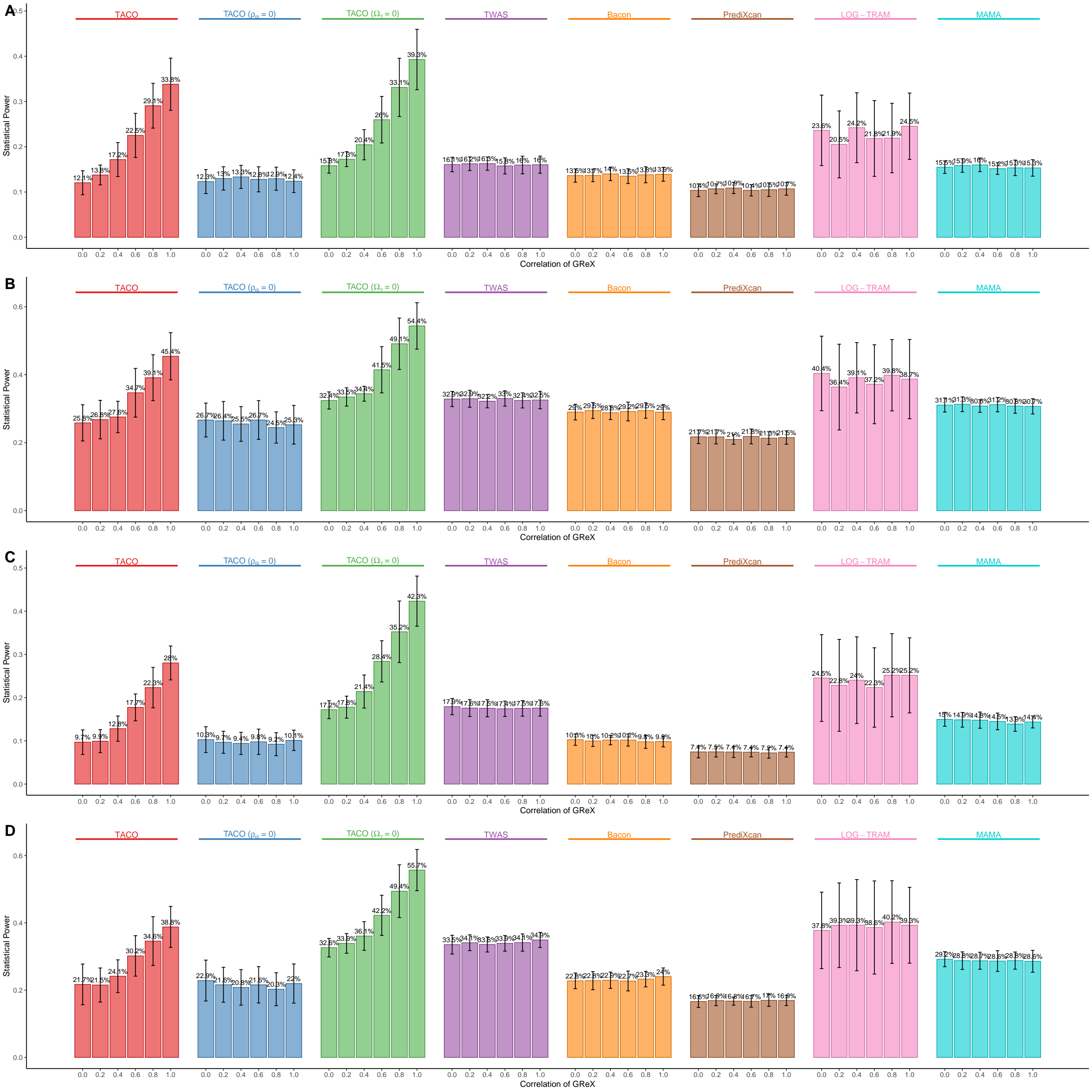

Supplementary Figure S6: Statistical power for dense pleiotropy simulation. A. Non-null case: $h_\alpha^2 = 0.2$, $h_\gamma^2 = 0$. B. Non-null case: $h_\alpha^2 = 0.4$, $h_\gamma^2 = 0$. C. Non-null case: $h_\alpha^2 = 0.2$, $h_\gamma^2 = 0.4$. D. Non-null case: $h_\alpha^2 = 0.4$, $h_\gamma^2 = 0.4$. In all four panels, the different subplots represent varying levels of $\rho_\alpha$.

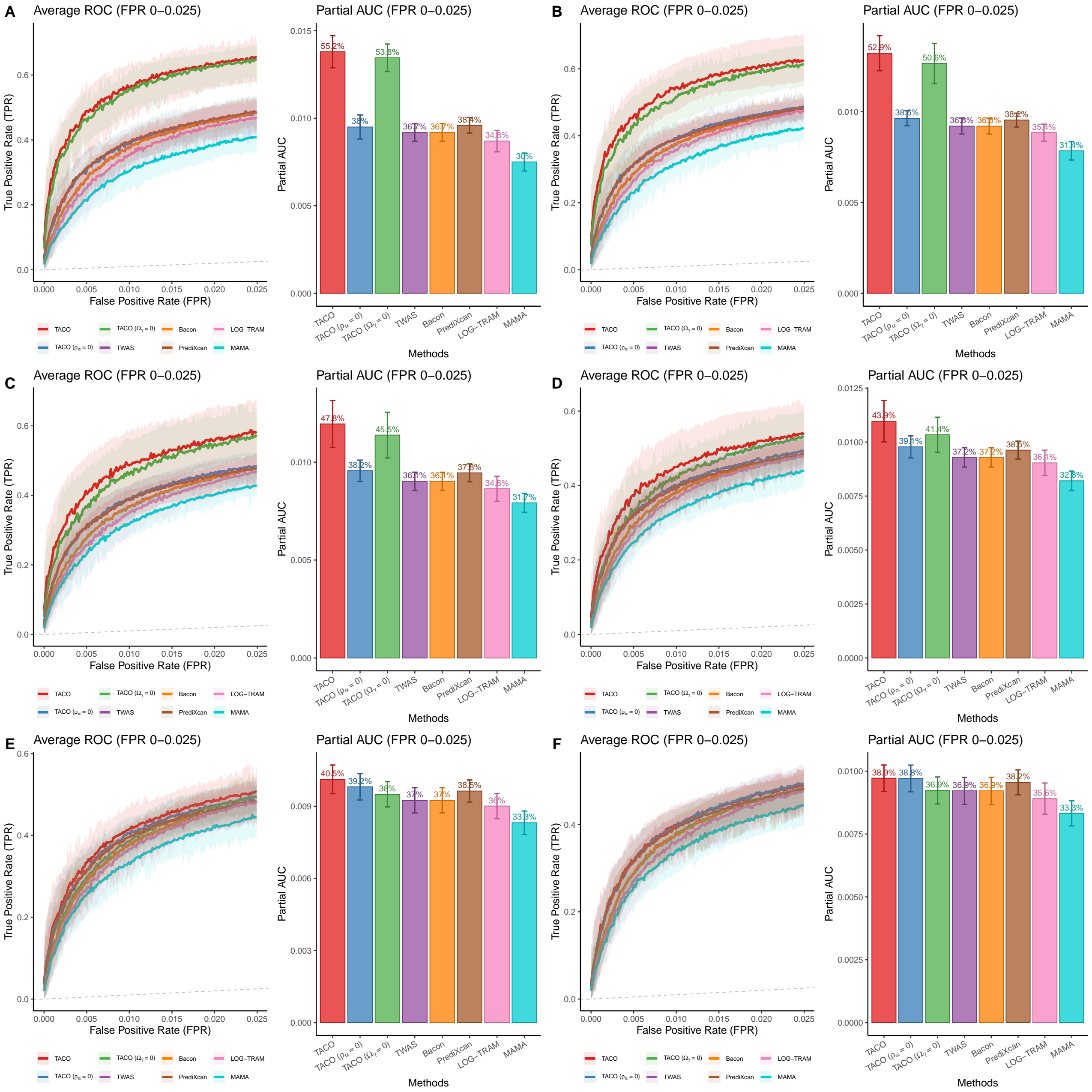

Supplementary Figure S7: pROC and pAUC plots for dense pleiotropy simulation. $h_\alpha^2 = 0.4$, $h_\gamma^2 = 0.4$. A. $\rho_\alpha = 1$. B. $\rho_\alpha = 0.8$. C. $\rho_\alpha = 0.6$. D. $\rho_\alpha = 0.4$. E. $\rho_\alpha = 0.2$. F. $\rho_\alpha = 0$.

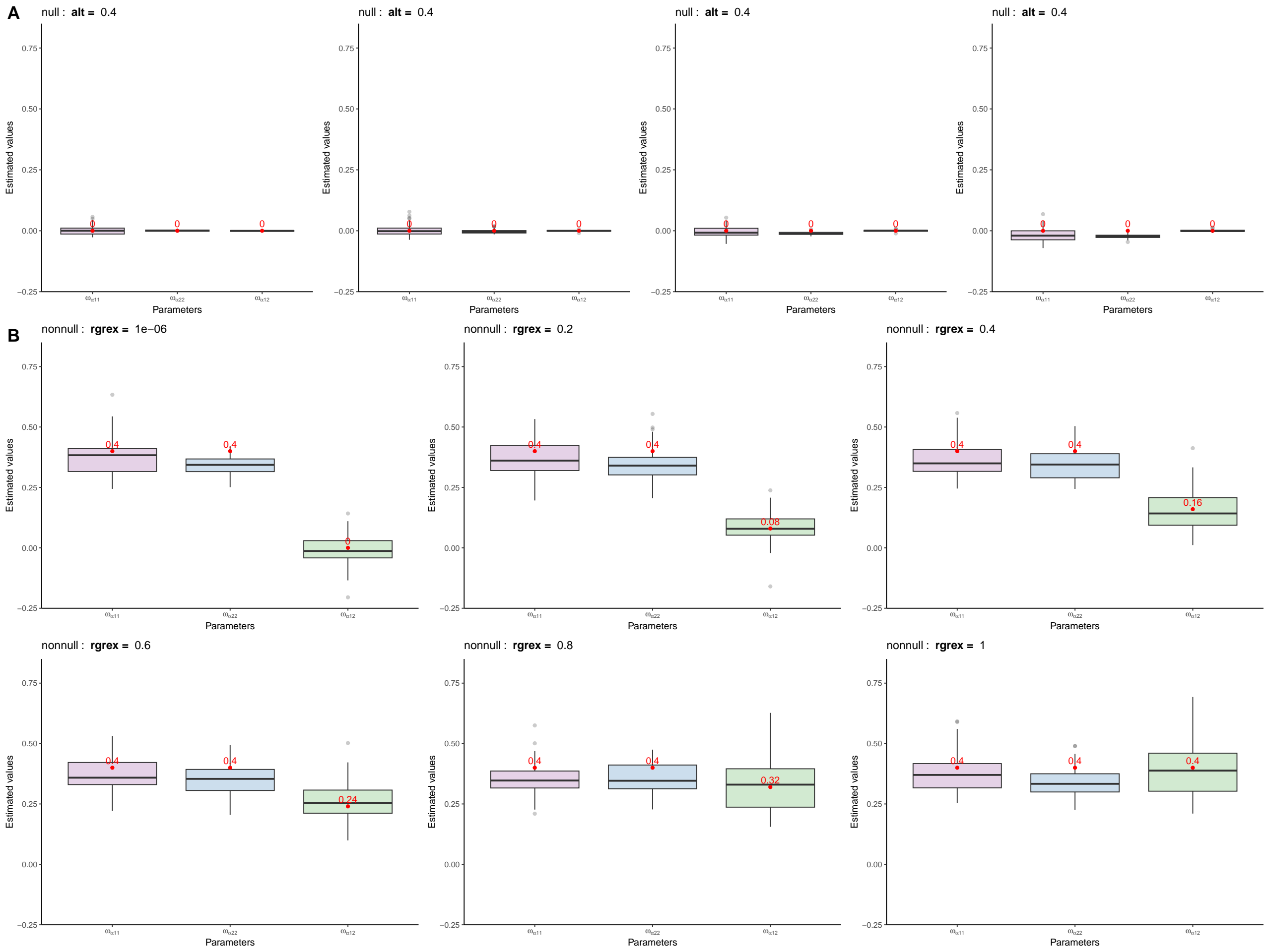

Supplementary Figure S8: Parameter estimation for dense pleiotropy simulation. A. Null case: each panel represents a different magnitude of $h^2_{\gamma}$. B. Non-null case: each panel represents a different level of $\rho_{\alpha}$.

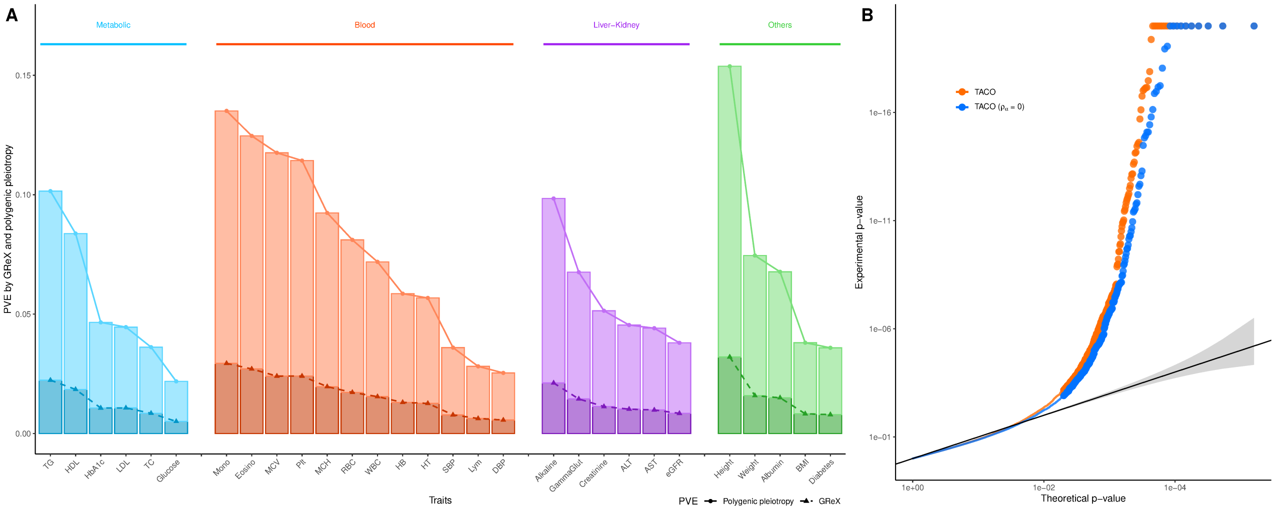

Supplementary Figure S9: Overview of BBJ results. A. Proportion of variance explained by GReX and pleiotropy. B. QQ plot of all discovery genes.

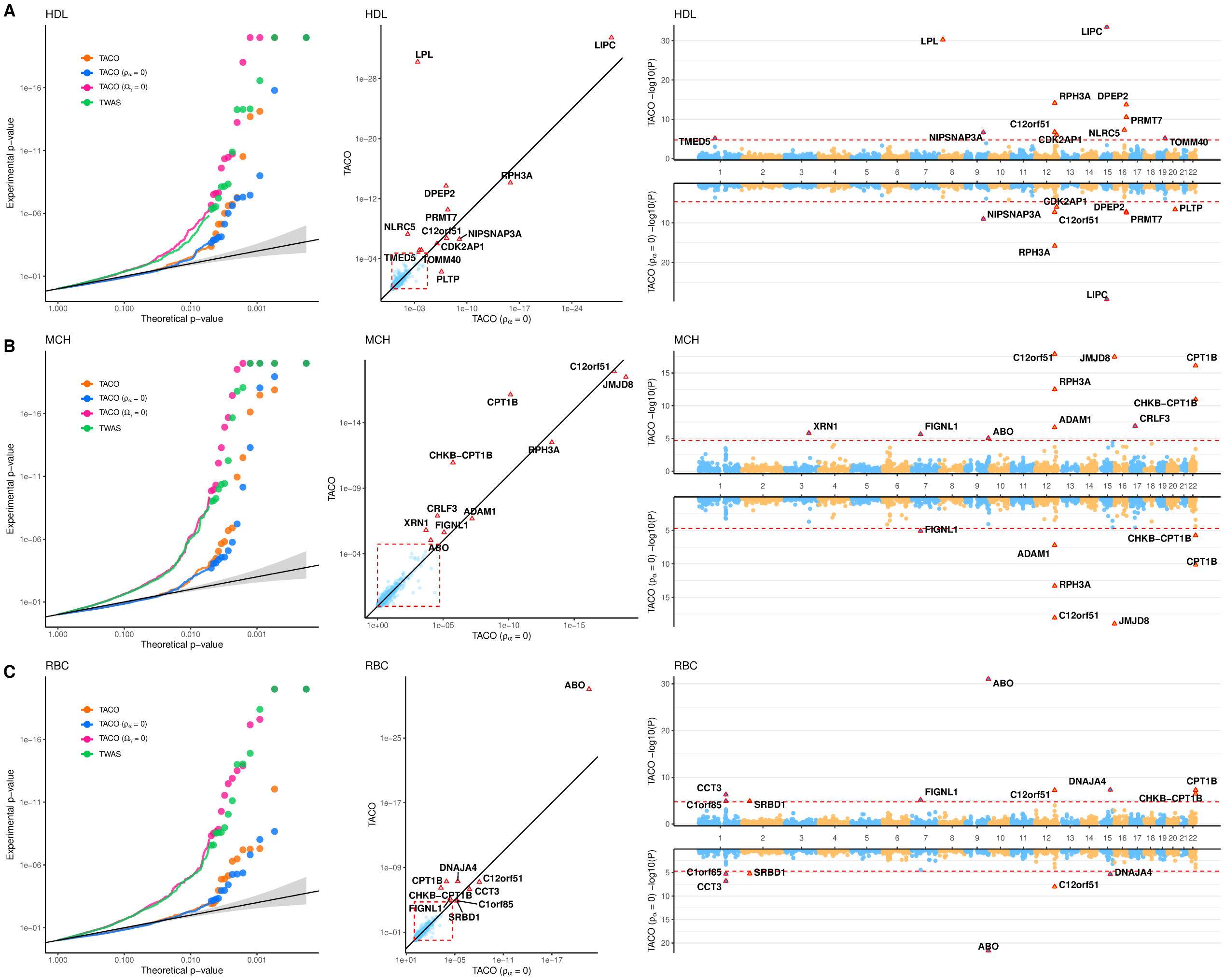

Supplementary Figure S10: QQ plots, scatter plots, and Manhattan plots for BBJ data. A. HDL. B. MCH. C. RBC.

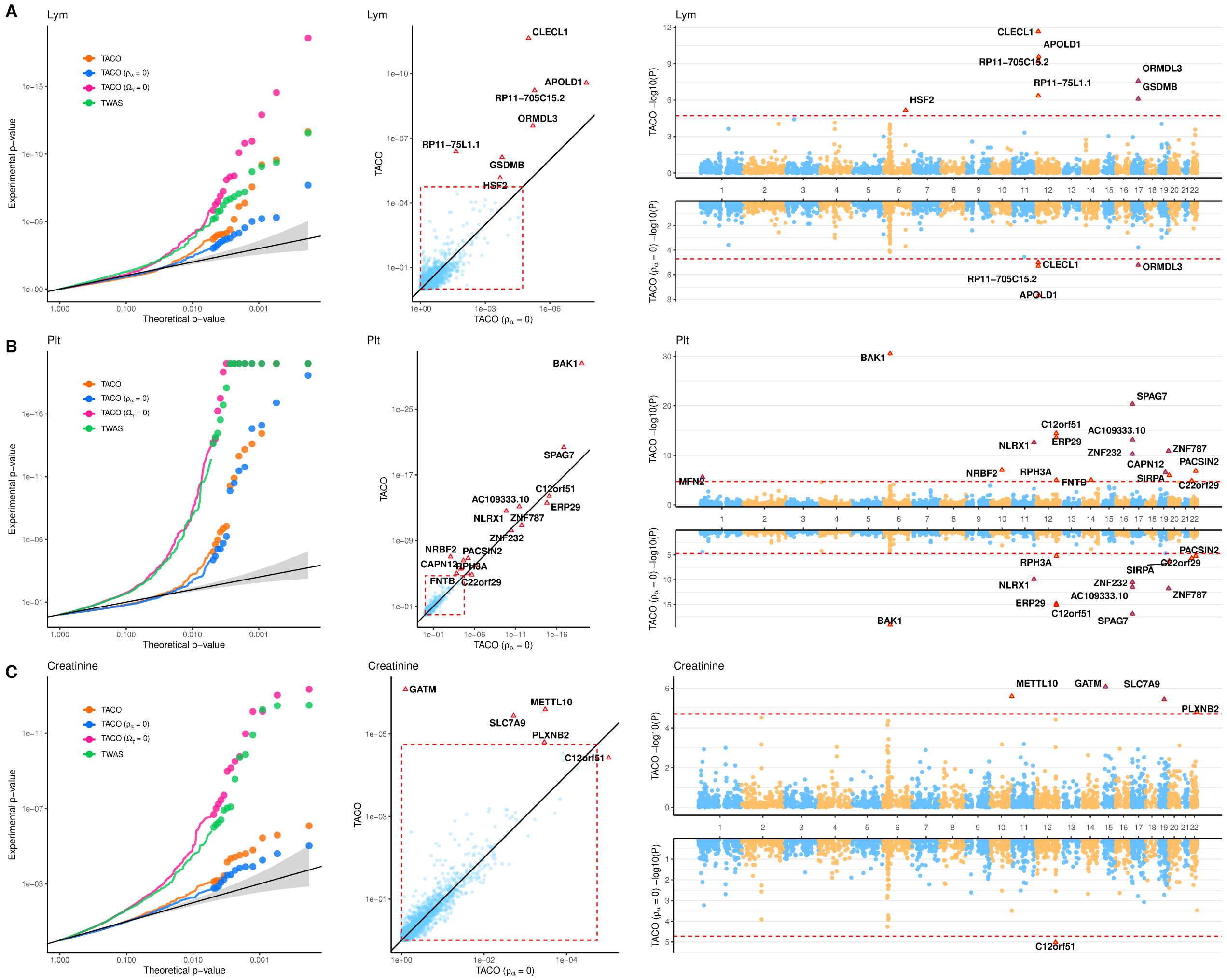

Supplementary Figure S11: QQ plots, scatter plots, and Manhattan plots for BBJ data. A. Lym. B. Plt. C. Creatinine.

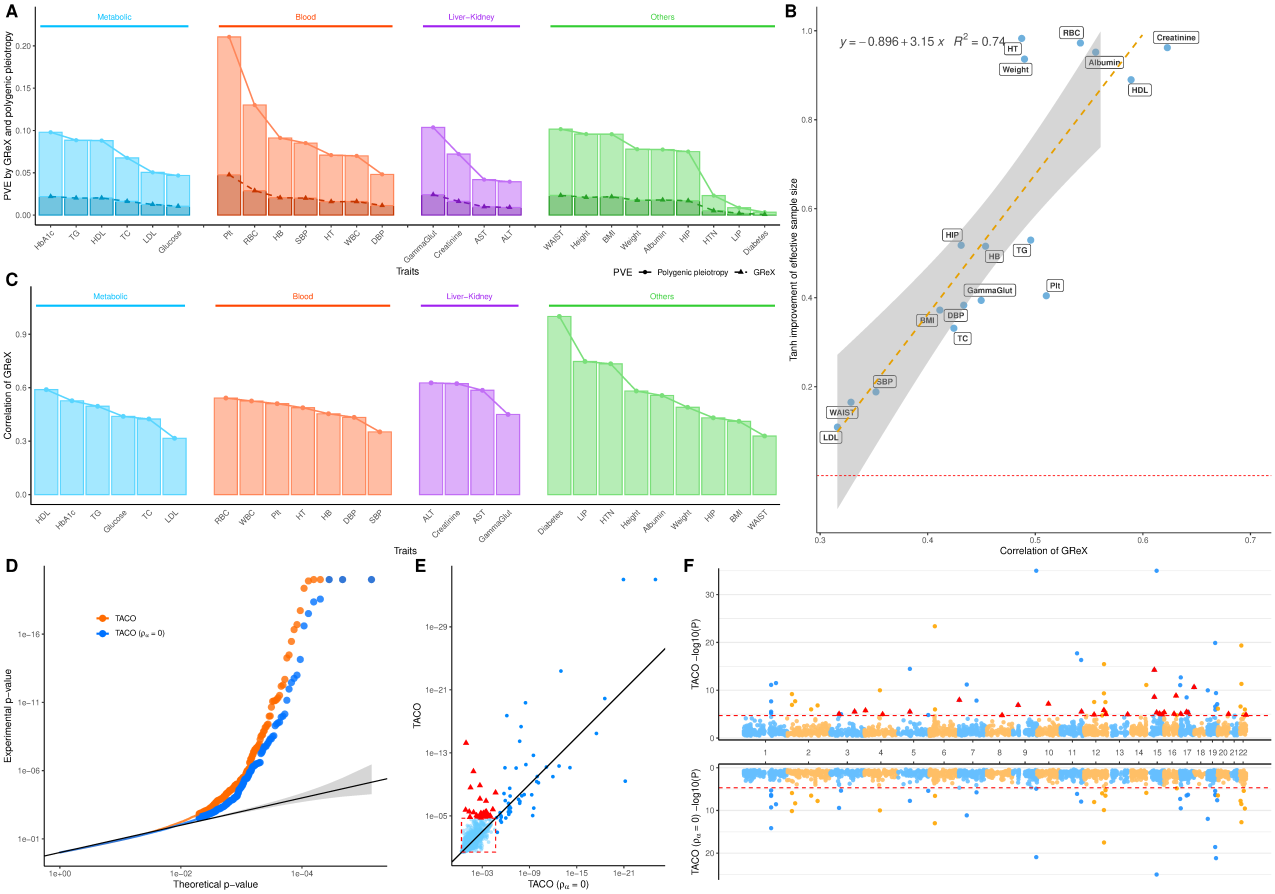

Supplementary Figure S12: Overview of KoGES results. A. Proportion of variance explained by GReX and pleiotropy. B. Relationship between the tanh improvement of effective sample size and the correlation of GReX. C. Correlation of GReX. D. QQ plot of all discovery genes. E. Scatter plot of all discovery genes. F. Manhattan plot of all discovery genes.

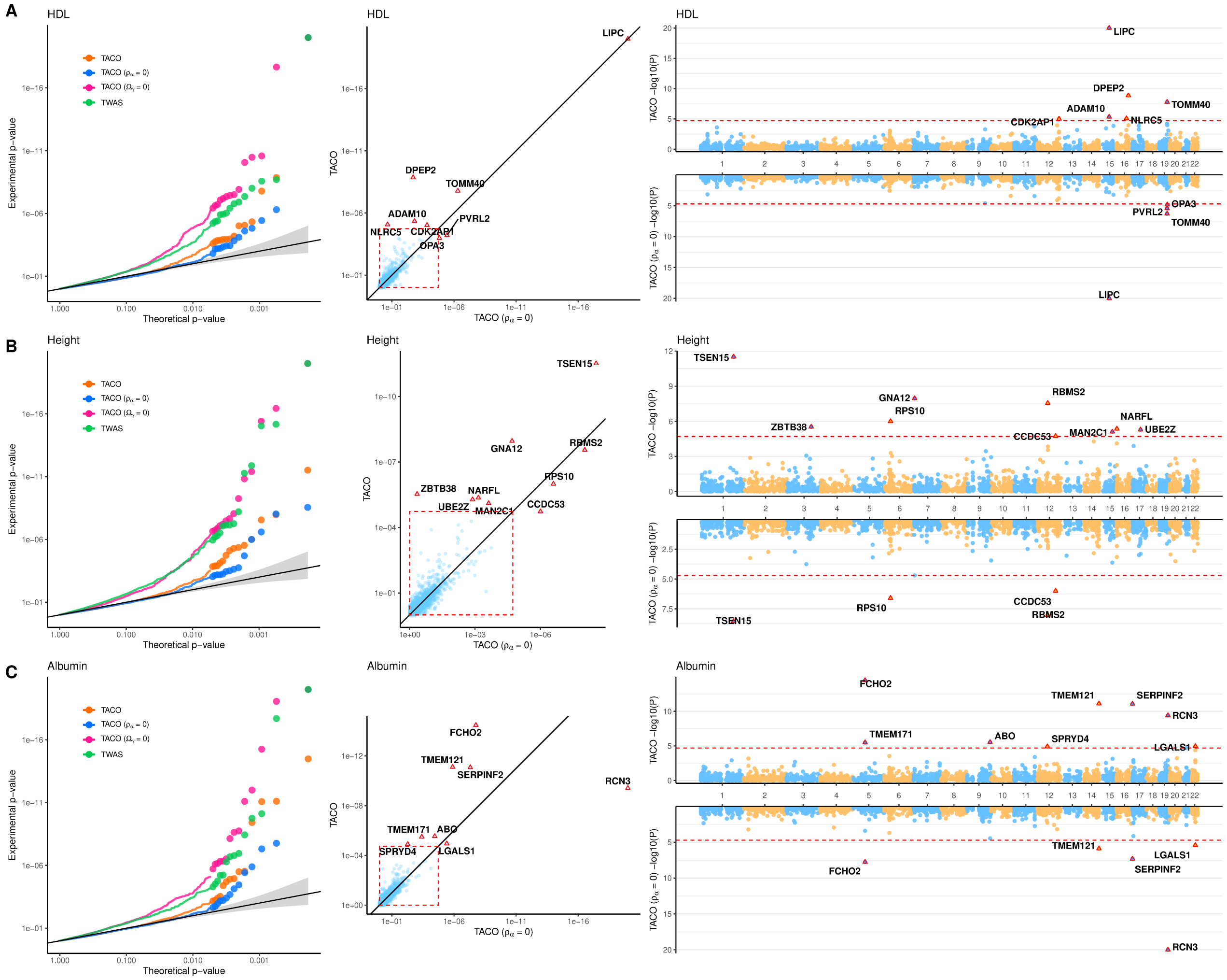

Supplementary Figure S13: QQ plots, scatter plots, and Manhattan plots for KoGES data. A. HDL. B. Height. C. Albumin.

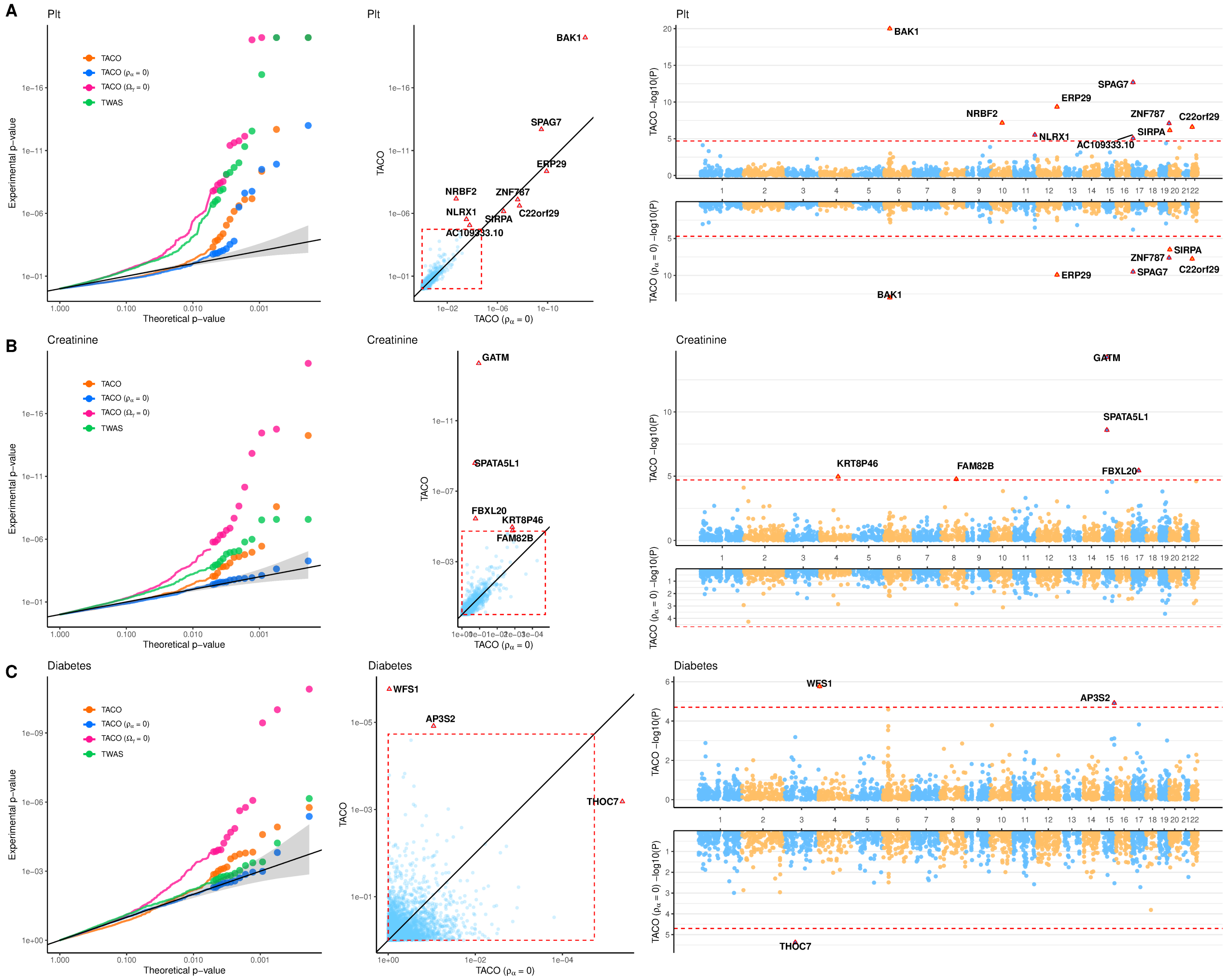

Supplementary Figure S14: QQ plots, scatter plots, and Manhattan plots for KoGES data. A. Plt. B. Creatinine. C. Diabetes.

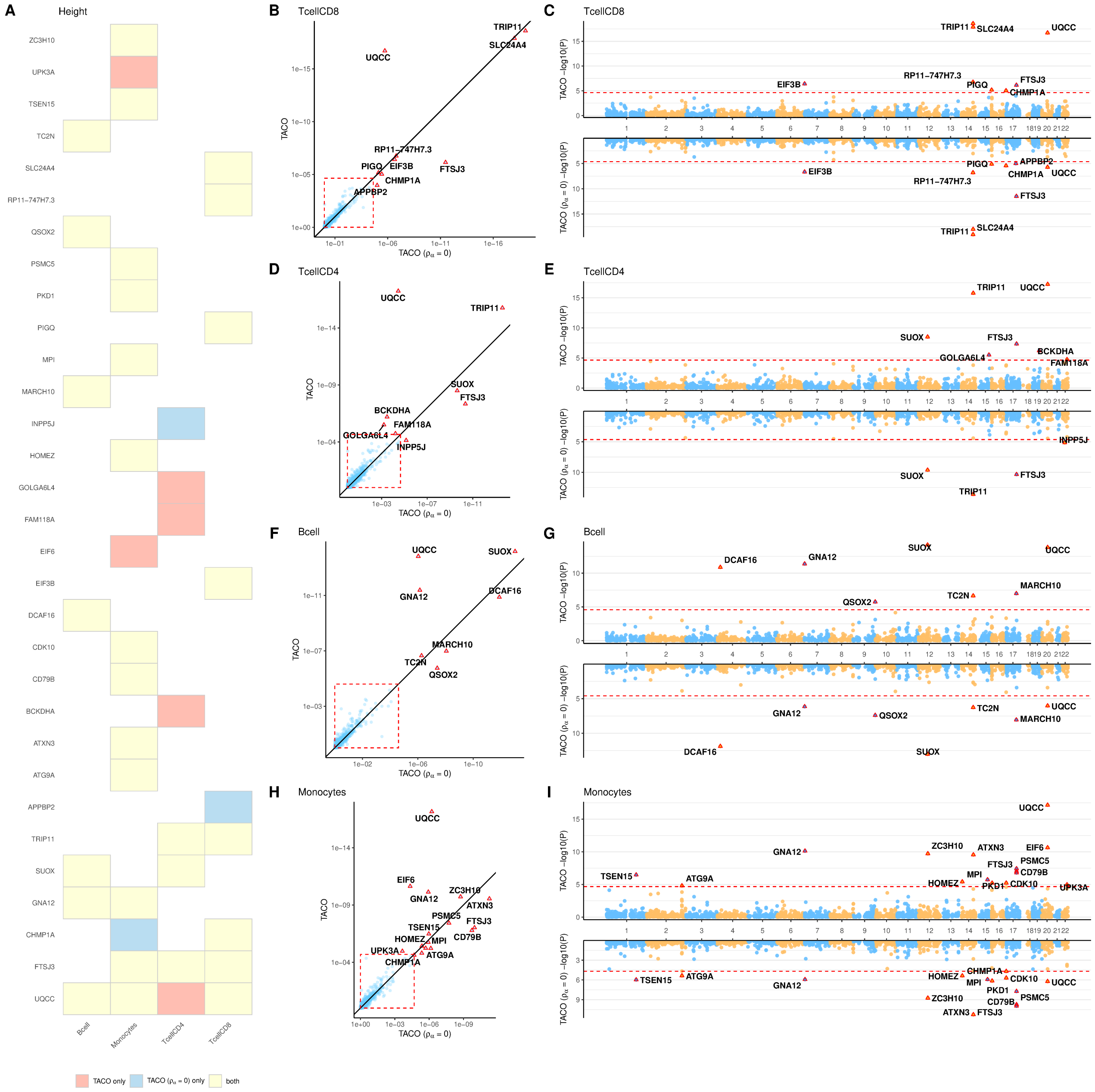

Supplementary Figure S15: Cell-type eQTL results for Height. A. Discovery genes. B. Scatter plot for TcellCD8. C. Manhattan plot for TcellCD8. D. Scatter plot for TcellCD4. E. Manhattan plot for TcellCD4. F. Scatter plot for Bcell. G. Manhattan plot for Bcell. H. Scatter plot for Monocytes. I. Manhattan plot for Monocytes.

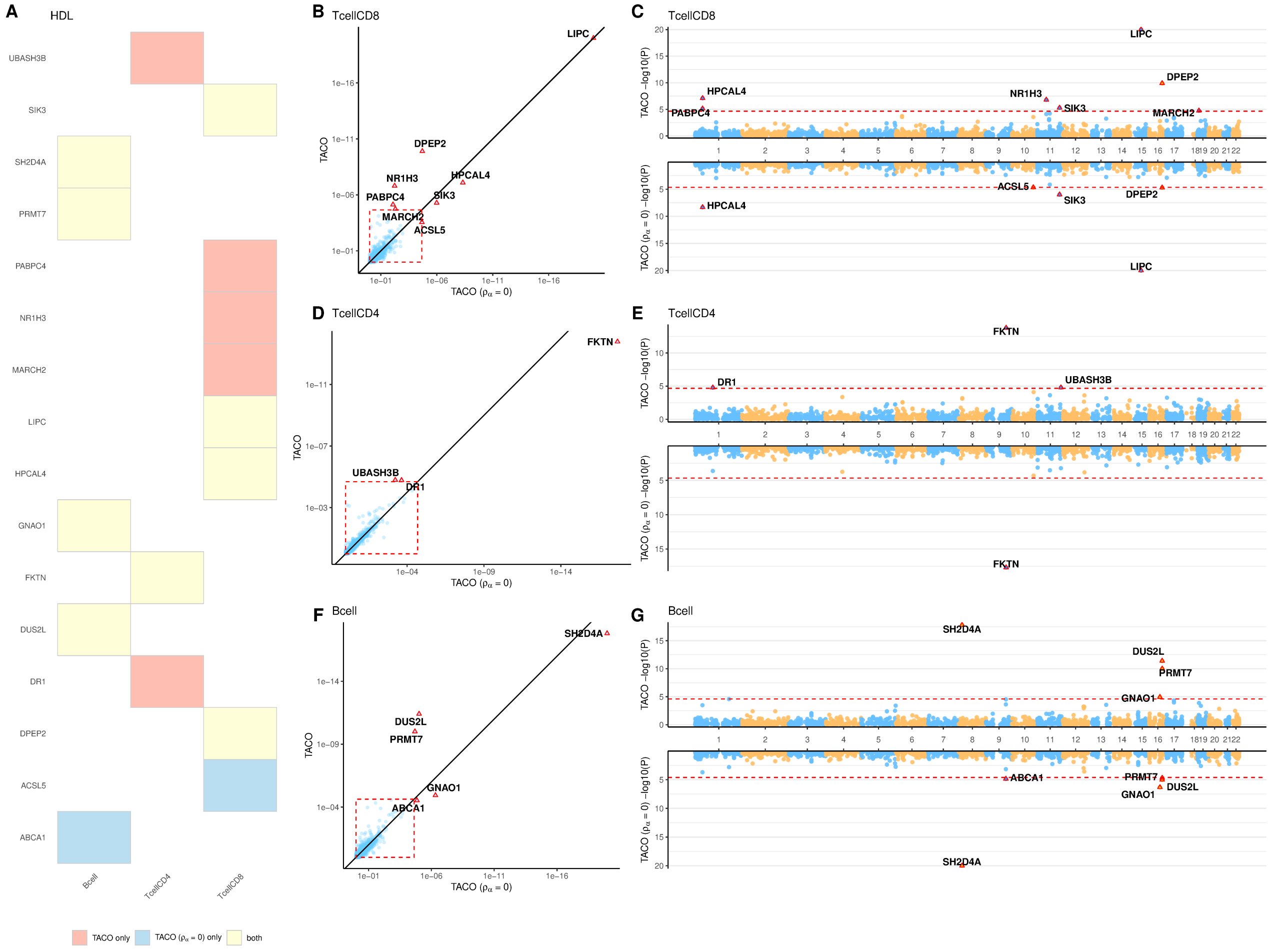

Supplementary Figure S16: Cell-type eQTL results for HDL. A. Discovery genes. B. Scatter plot for TcellCD8. C. Manhattan plot for TcellCD8. D. Scatter plot for TcellCD4. E. Manhattan plot for TcellCD4. F. Scatter plot for Bcell. G. Manhattan plot for Bcell.

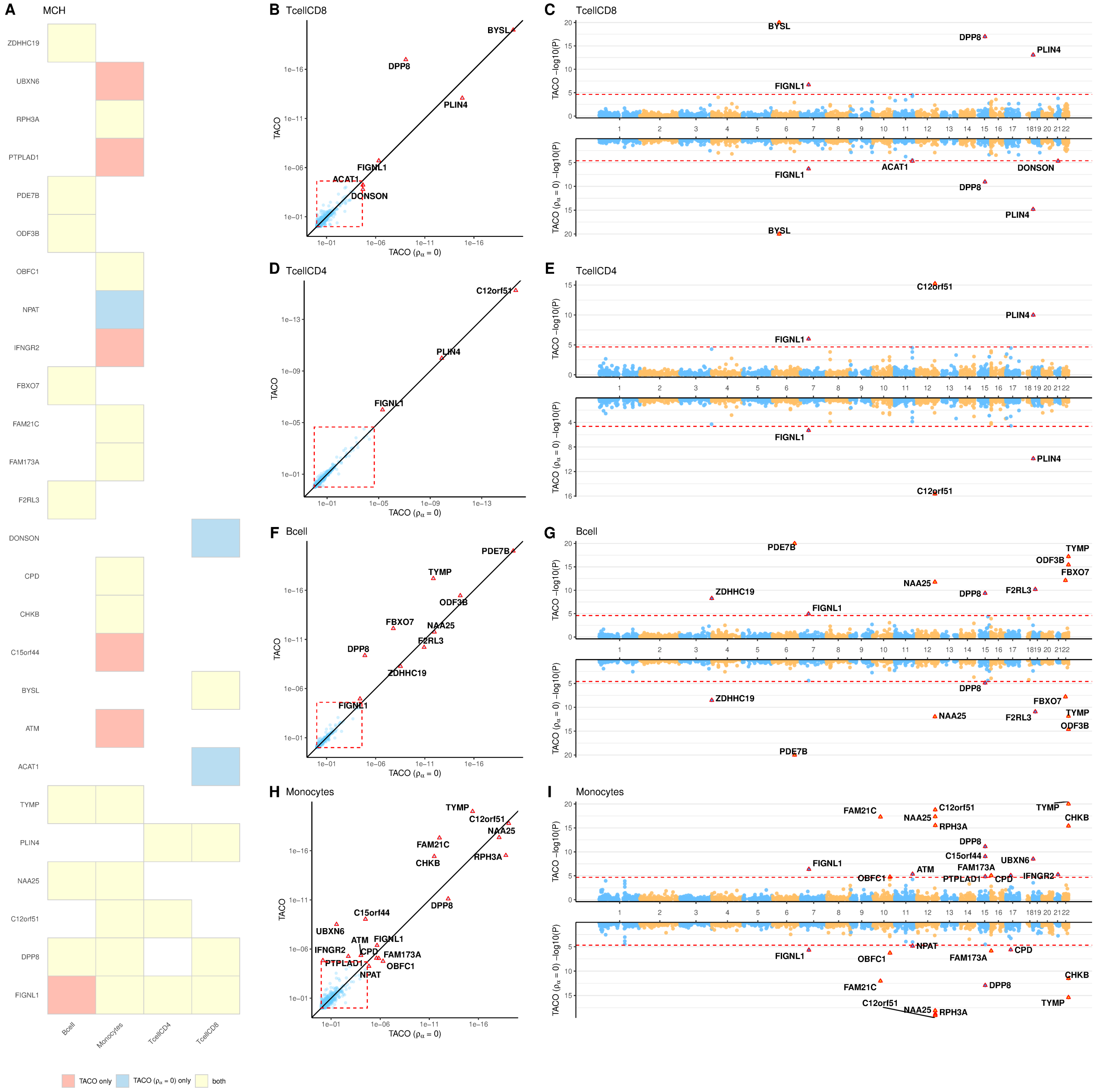

Supplementary Figure S17: Cell-type eQTL results for MCH. A. Discovery genes. B. Scatter plot for TcellCD8. C. Manhattan plot for TcellCD8. D. Scatter plot for TcellCD4. E. Manhattan plot for TcellCD4. F. Scatter plot for Bcell. G. Manhattan plot for Bcell. H. Scatter plot for Monocytes. I. Manhattan plot for Monocytes.

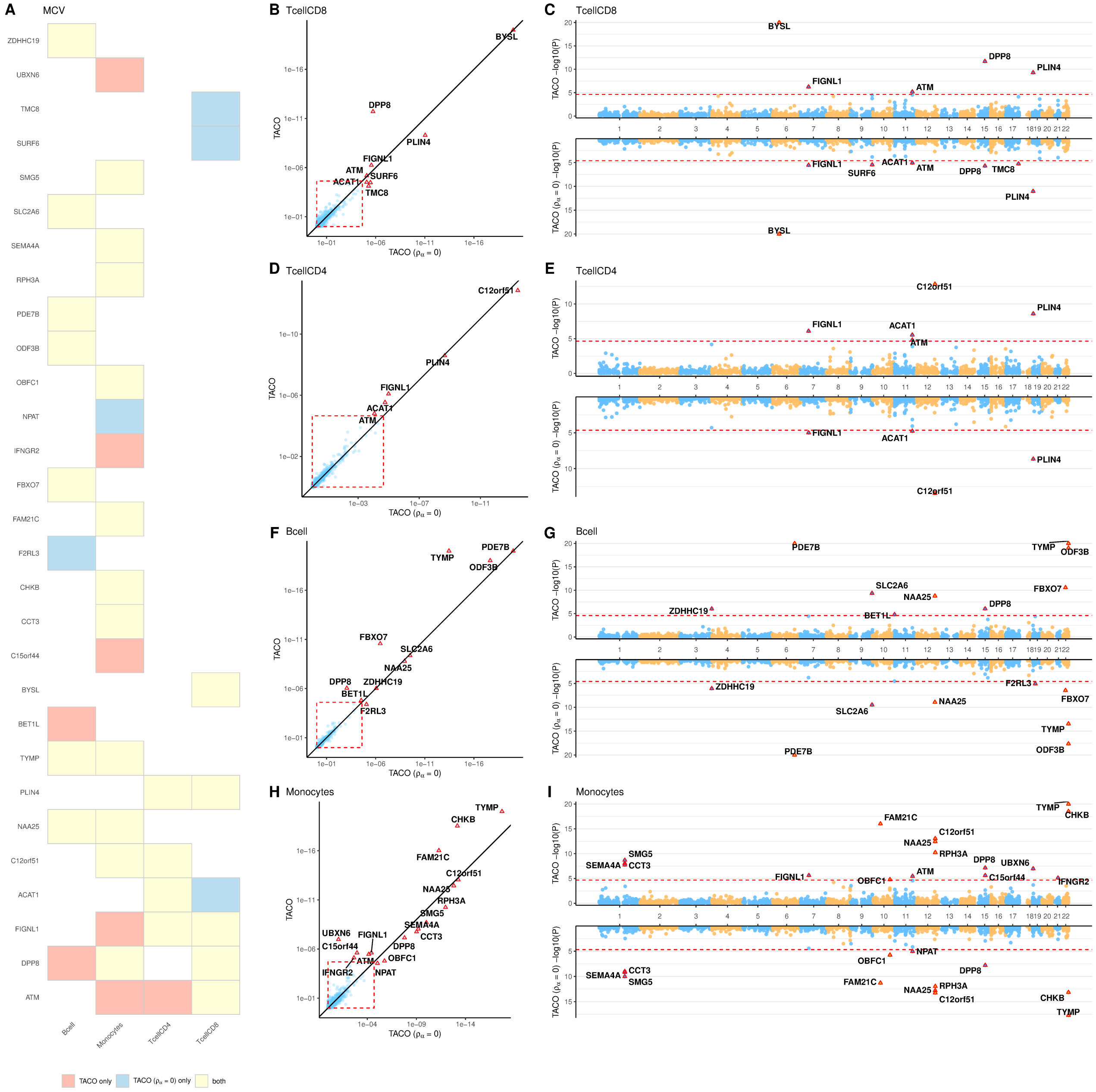

Supplementary Figure S18: Cell-type eQTL results for MCV. A. Discovery genes. B. Scatter plot for TcellCD8. C. Manhattan plot for TcellCD8. D. Scatter plot for TcellCD4. E. Manhattan plot for TcellCD4. F. Scatter plot for Bcell. G. Manhattan plot for Bcell. H. Scatter plot for Monocytes. I. Manhattan plot for Monocytes.

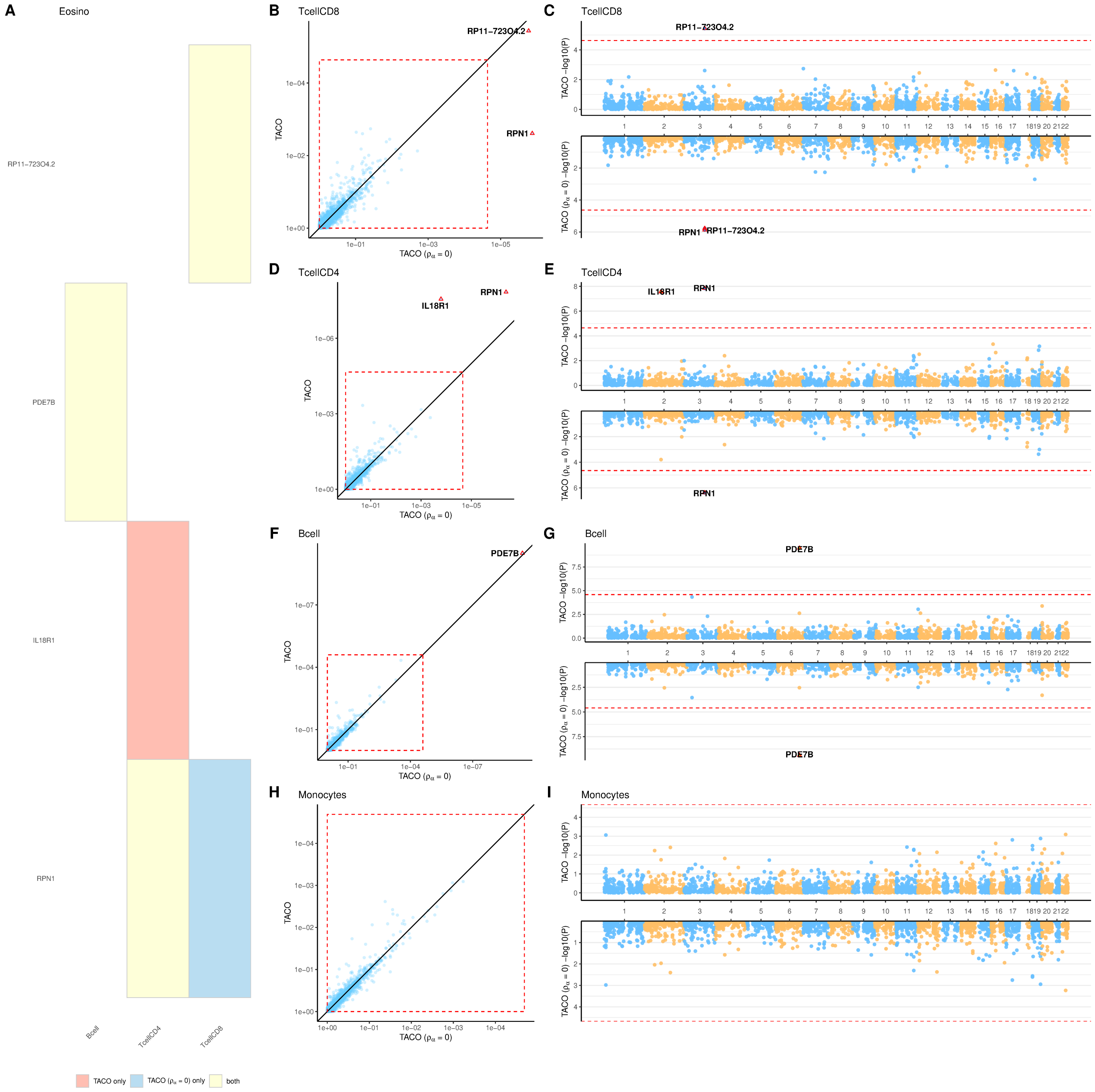

Supplementary Figure S19: Cell-type eQTL results for Eosino. A. Discovery genes. B. Scatter plot for TcellCD8. C. Manhattan plot for TcellCD8. D. Scatter plot for TcellCD4. E. Manhattan plot for TcellCD4. F. Scatter plot for Bcell. G. Manhattan plot for Bcell. H. Scatter plot for Monocytes. I. Manhattan plot for Monocytes.

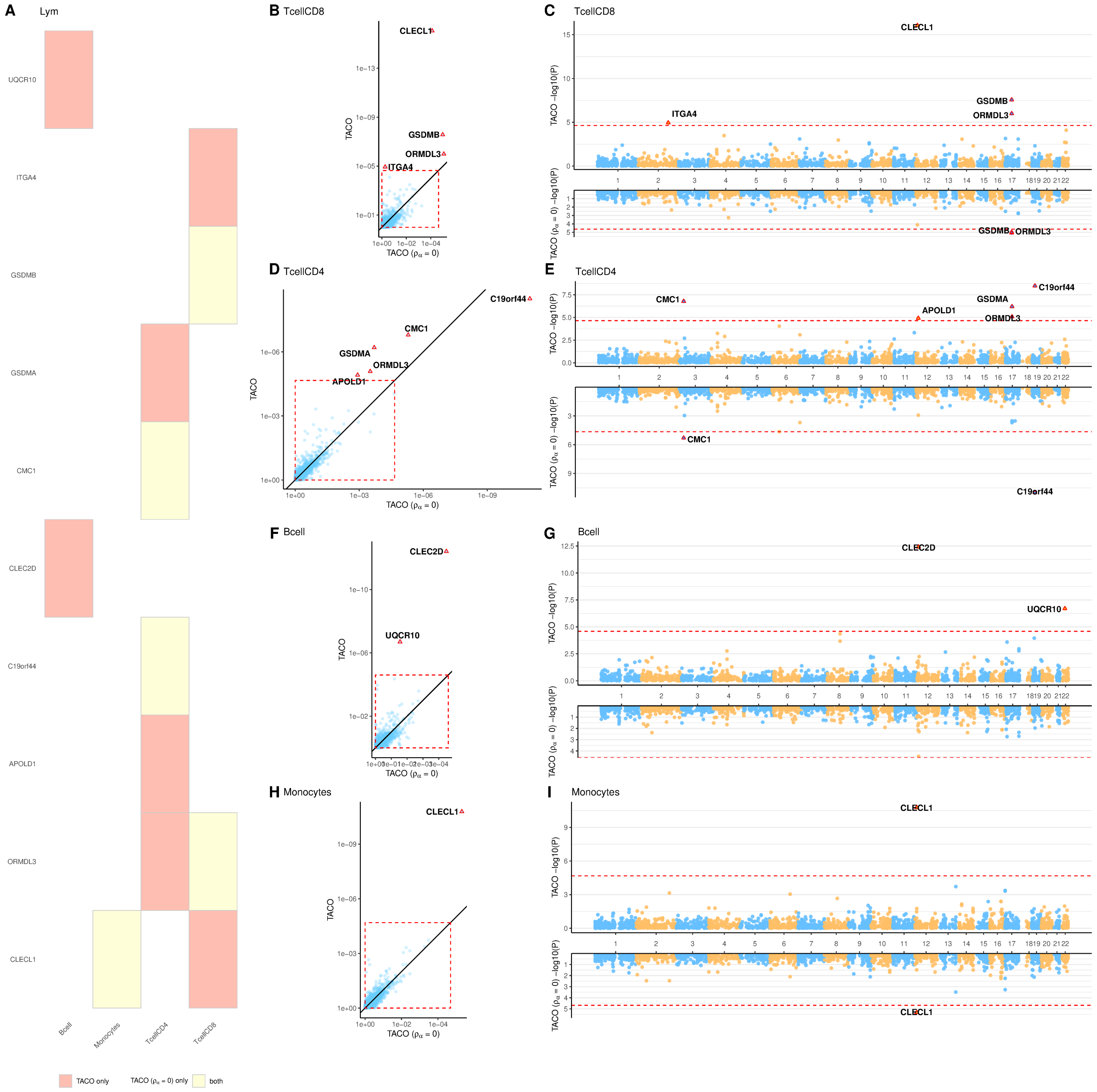

Supplementary Figure S20: Cell-type eQTL results for Lym. A. Discovery genes. B. Scatter plot for TcellCD8. C. Manhattan plot for TcellCD8. D. Scatter plot for TcellCD4. E. Manhattan plot for TcellCD4. F. Scatter plot for Bcell. G. Manhattan plot for Bcell. H. Scatter plot for Monocytes. I. Manhattan plot for Monocytes.

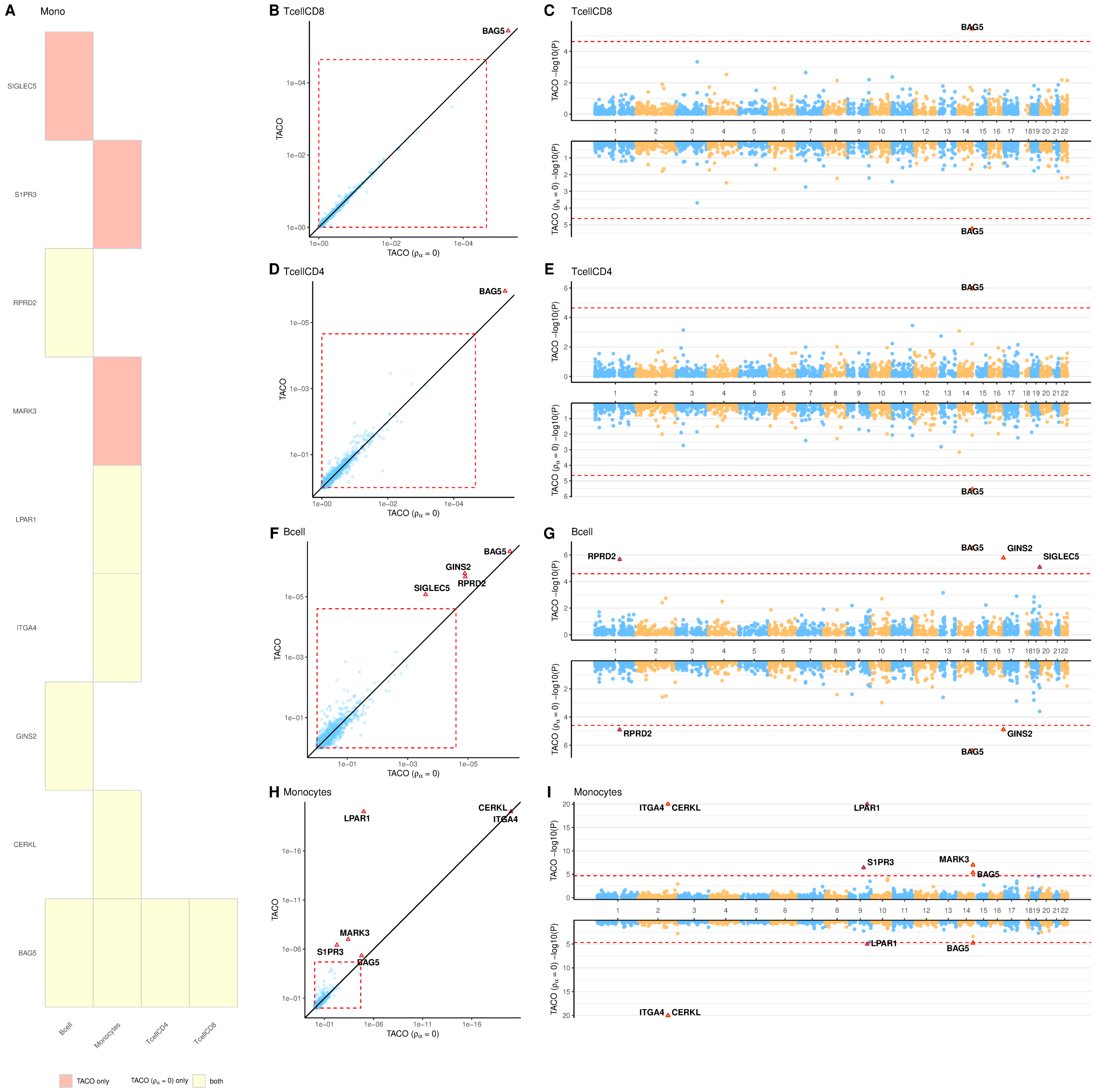

Supplementary Figure S21: Cell-type eQTL results for Mono. A. Discovery genes. B. Scatter plot for TcellCD8. C. Manhattan plot for TcellCD8. D. Scatter plot for TcellCD4. E. Manhattan plot for TcellCD4. F. Scatter plot for Bcell. G. Manhattan plot for Bcell. H. Scatter plot for Monocytes. I. Manhattan plot for Monocytes.

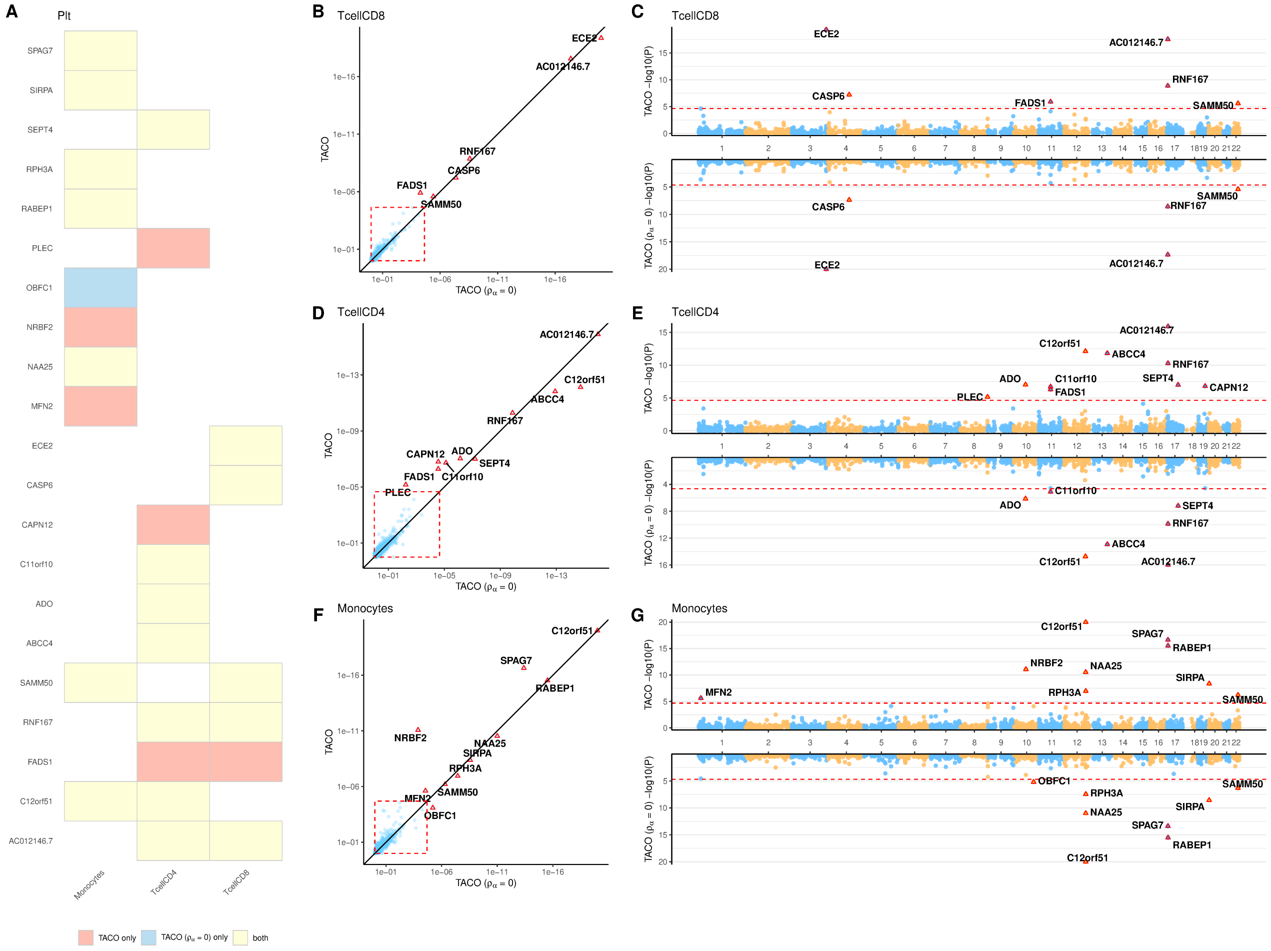

Supplementary Figure S22: Cell-type eQTL results for Plt. A. Discovery genes. B. Scatter plot for TcellCD8. C. Manhattan plot for TcellCD8. D. Scatter plot for TcellCD4. E. Manhattan plot for TcellCD4. F. Scatter plot for Monocytes. G. Manhattan plot for Monocytes.

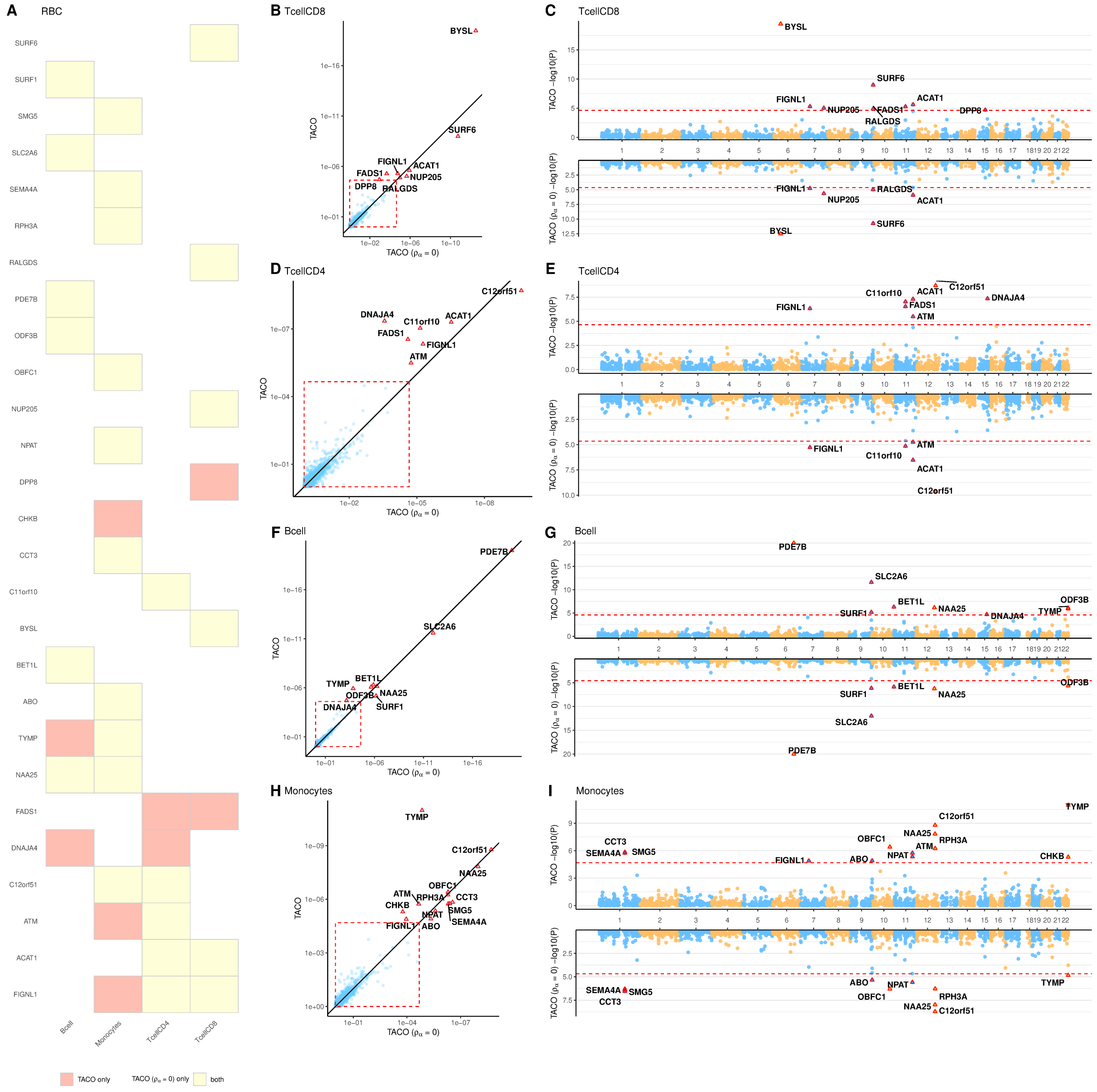

Supplementary Figure S23: Cell-type eQTL results for RBC. A. Discovery genes. B. Scatter plot for TcellCD8. C. Manhattan plot for TcellCD8. D. Scatter plot for TcellCD4. E. Manhattan plot for TcellCD4. F. Scatter plot for Bcell. G. Manhattan plot for Bcell. H. Scatter plot for Monocytes. I. Manhattan plot for Monocytes.

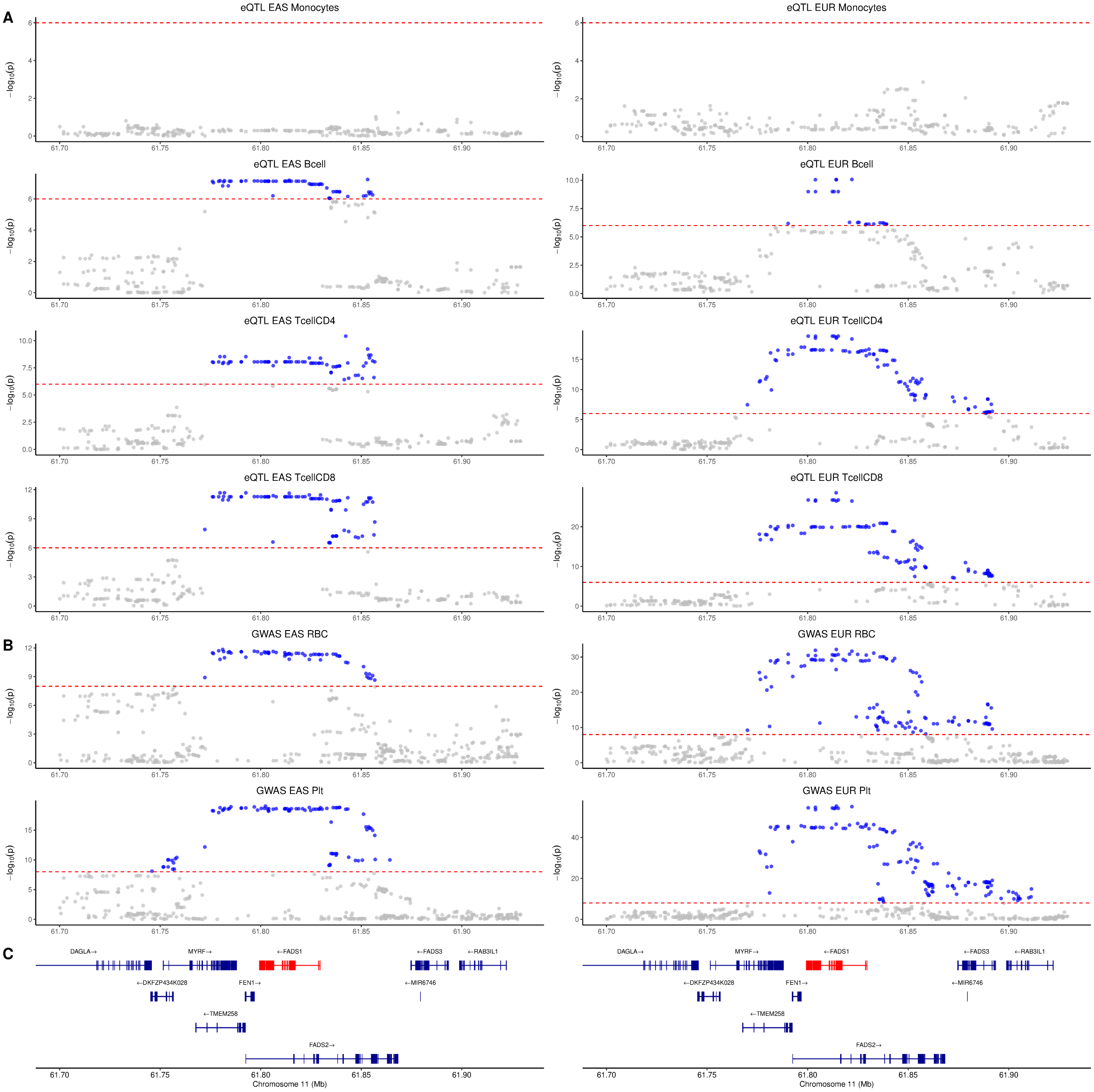

Supplementary Figure S24: LocusZoom plot for *FADS1*. Left panel: EAS; right panel: EUR. The plots include the eQTL track, GWAS track, and gene track.

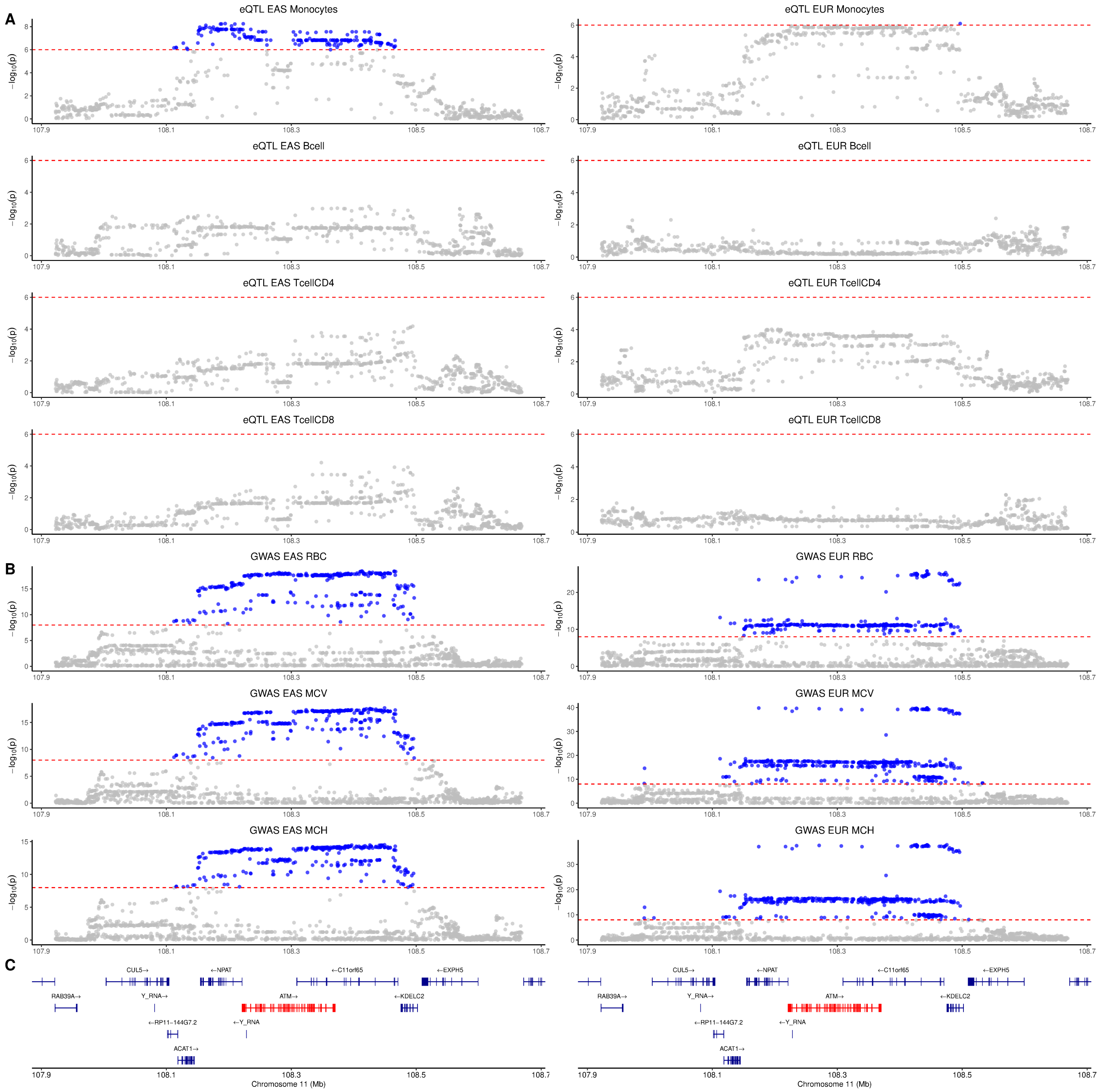

Supplementary Figure S25: LocusZoom plot for *ATM*. Left panel: EAS; right panel: EUR. The plots include the eQTL track, GWAS track, and gene track.

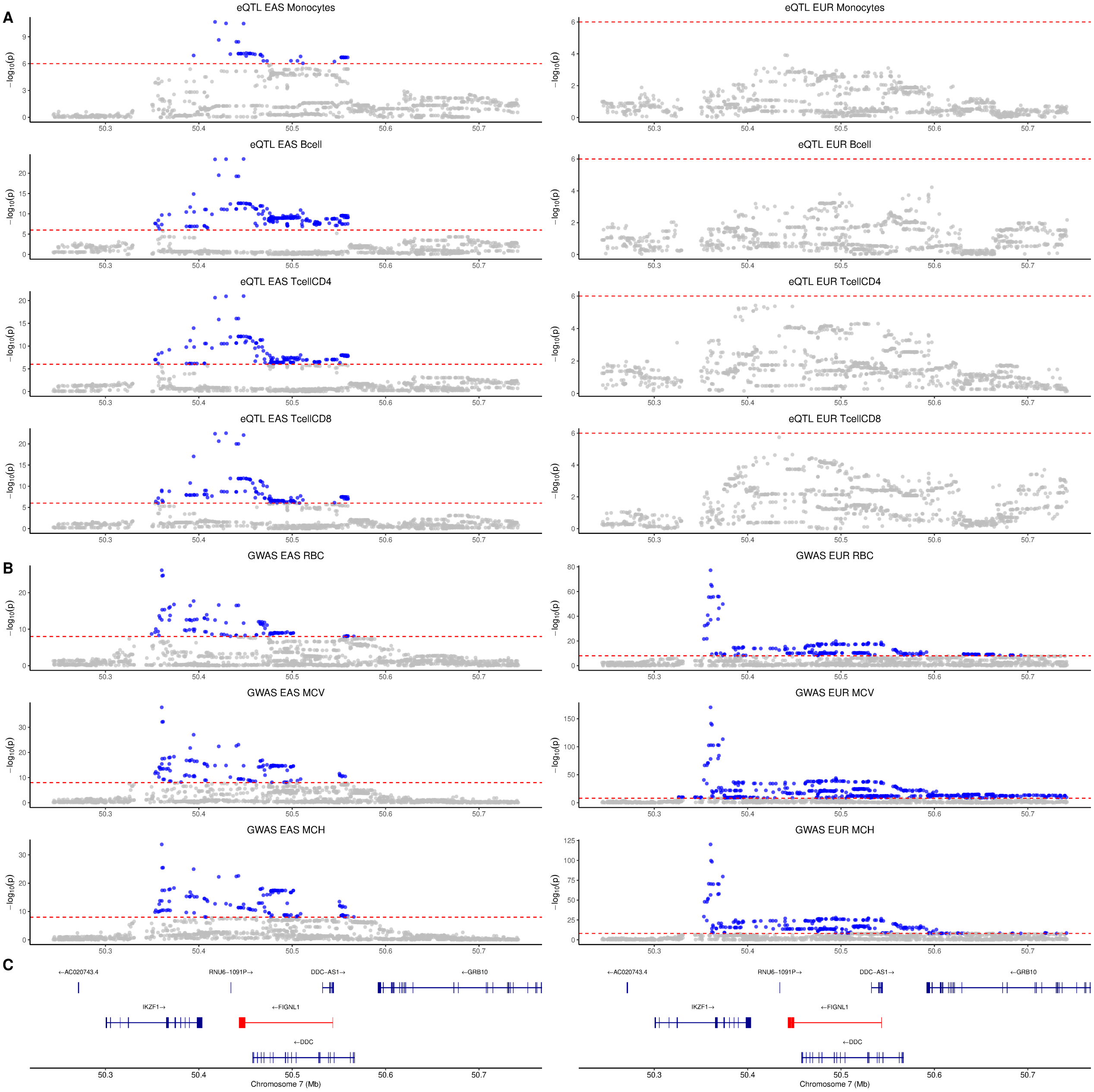

Supplementary Figure S26: LocusZoom plot for *FIGNL1*. Left panel: EAS; right panel: EUR. The plots include the eQTL track, GWAS track, and gene track.

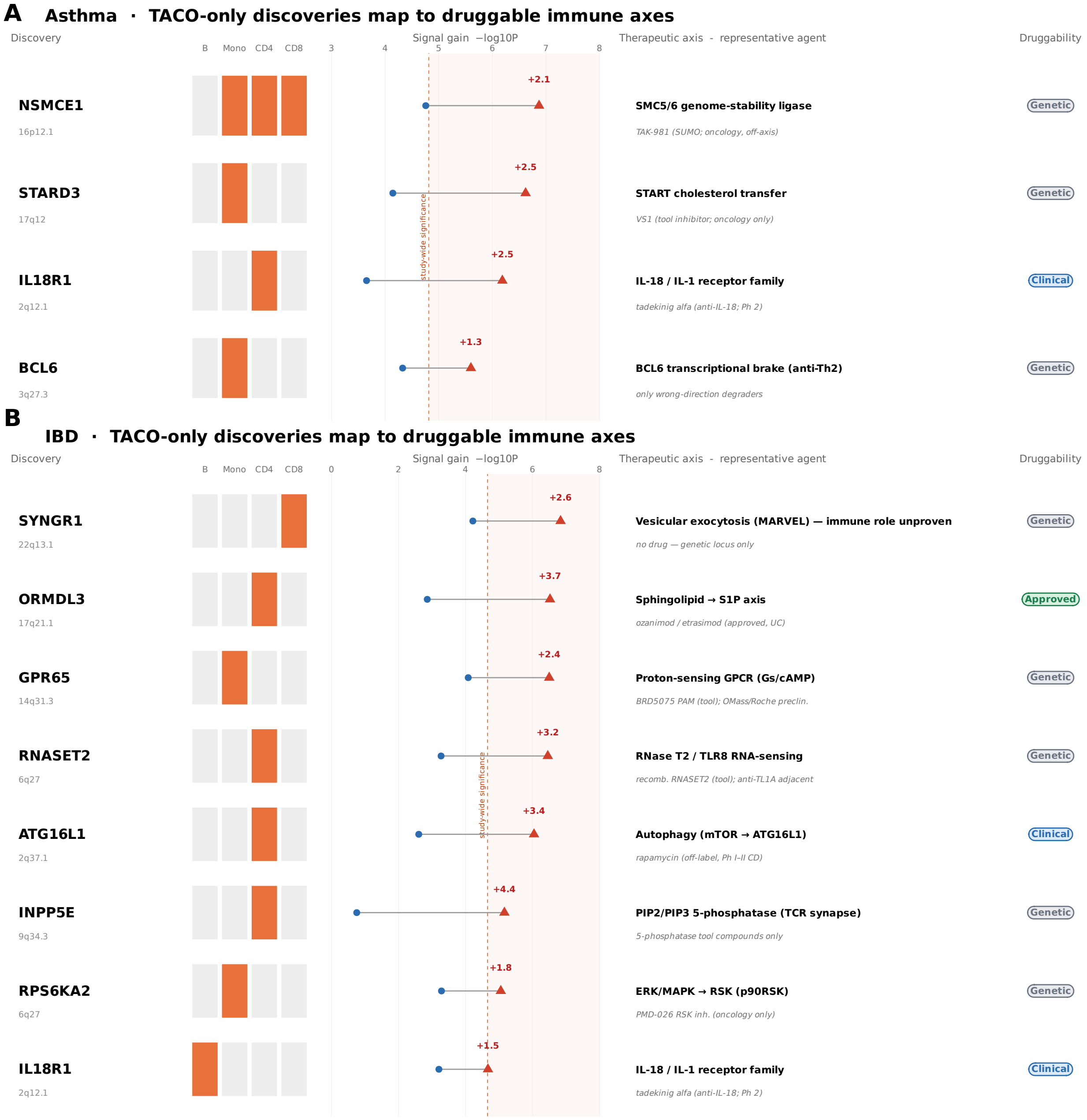

Supplementary Figure S27: Druggability annotation of TACO-only cell-type-level discoveries for East Asian immune-mediated diseases. For each gene uniquely identified by TACO relative to the single-ancestry TACO ($\rho_\alpha = 0$) baseline, the panel shows the discovering cell type (B cell, monocyte, CD4 T, CD8 T), the signal gain (improvement in $-\log_{10}(p)$ over the baseline), a representative therapeutic axis and agent, and the druggability tier (Approved / Clinical / Genetic). Therapeutic links are literature-curated pathway annotations, not direct TACO outputs. A. Asthma. B. Inflammatory bowel disease (IBD).

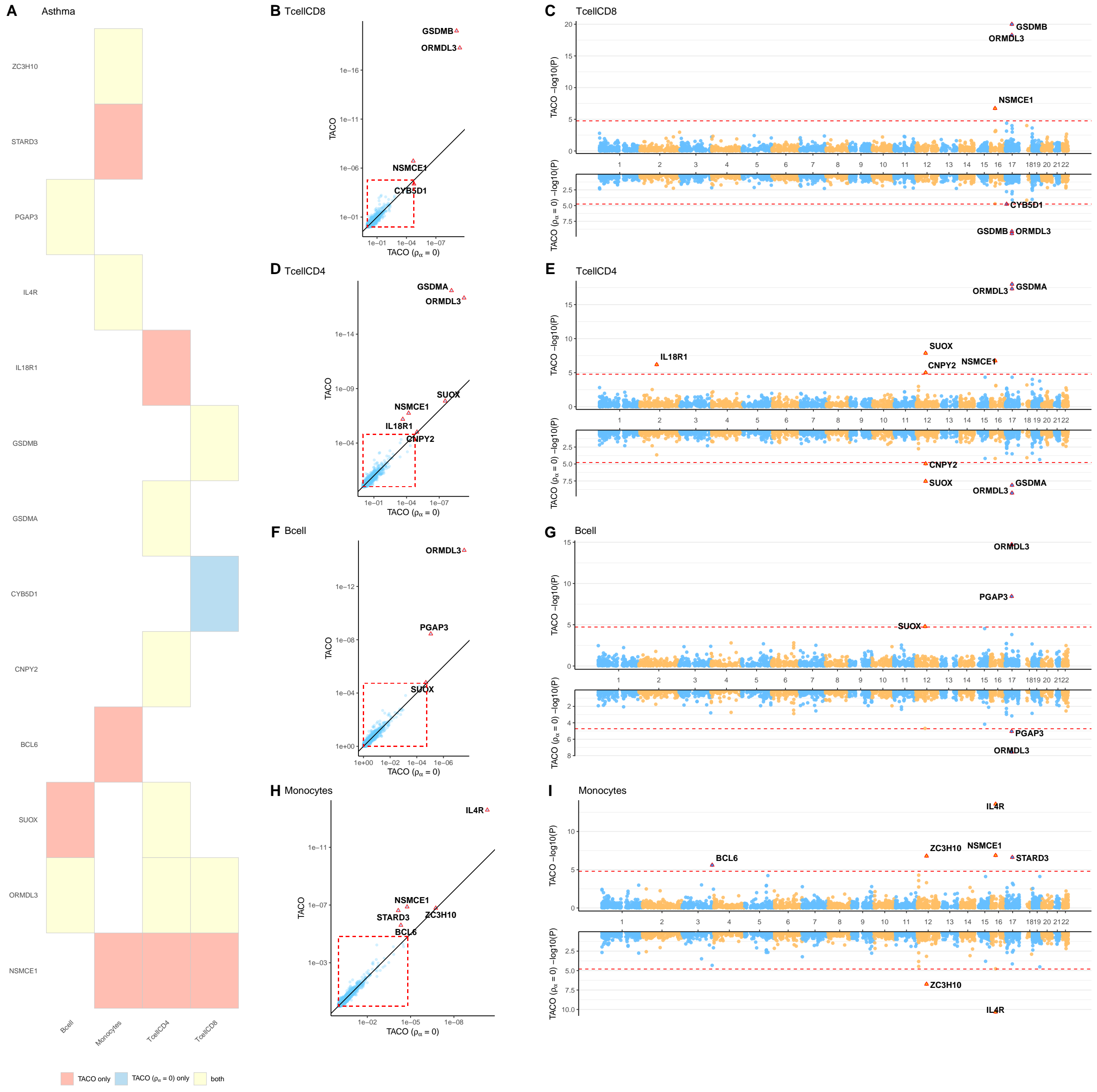

Supplementary Figure S28: Cell-type-level TACO results for asthma in the East Asian population. A. Discovery genes across the four cell types, colored by whether each gene is identified only by TACO, only by TACO ($\rho_\alpha = 0$), or by both. B. Scatter plot of $p$ values (TACO vs. TACO ($\rho_\alpha = 0$)) for CD8 T cells. C. Manhattan plots for CD8 T cells (upper: TACO; lower: TACO ($\rho_\alpha = 0$)). D-E. As in B-C for CD4 T cells. F-G. B cells. H-I. Monocytes.

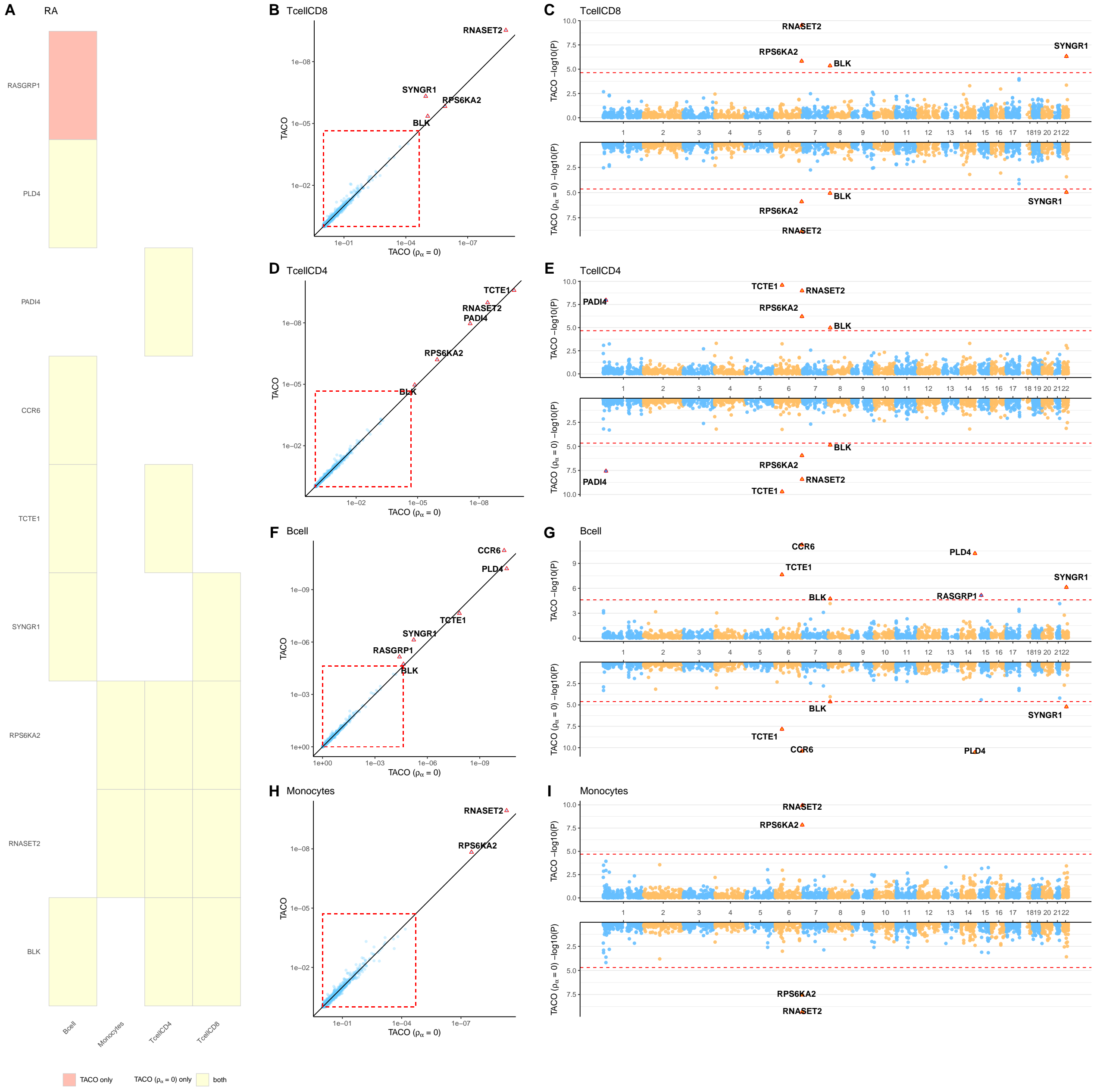

Supplementary Figure S29: Cell-type-level TACO results for rheumatoid arthritis (RA) in the East Asian population. A. Discovery genes across the four cell types, colored by whether each gene is identified only by TACO, only by TACO ($\rho_\alpha = 0$), or by both. B. Scatter plot of $p$ values (TACO vs. TACO ($\rho_\alpha = 0$)) for CD8 T cells. C. Manhattan plots for CD8 T cells (upper: TACO; lower: TACO ($\rho_\alpha = 0$)). D-E. As in B-C for CD4 T cells. F-G. B cells. H-I. Monocytes.

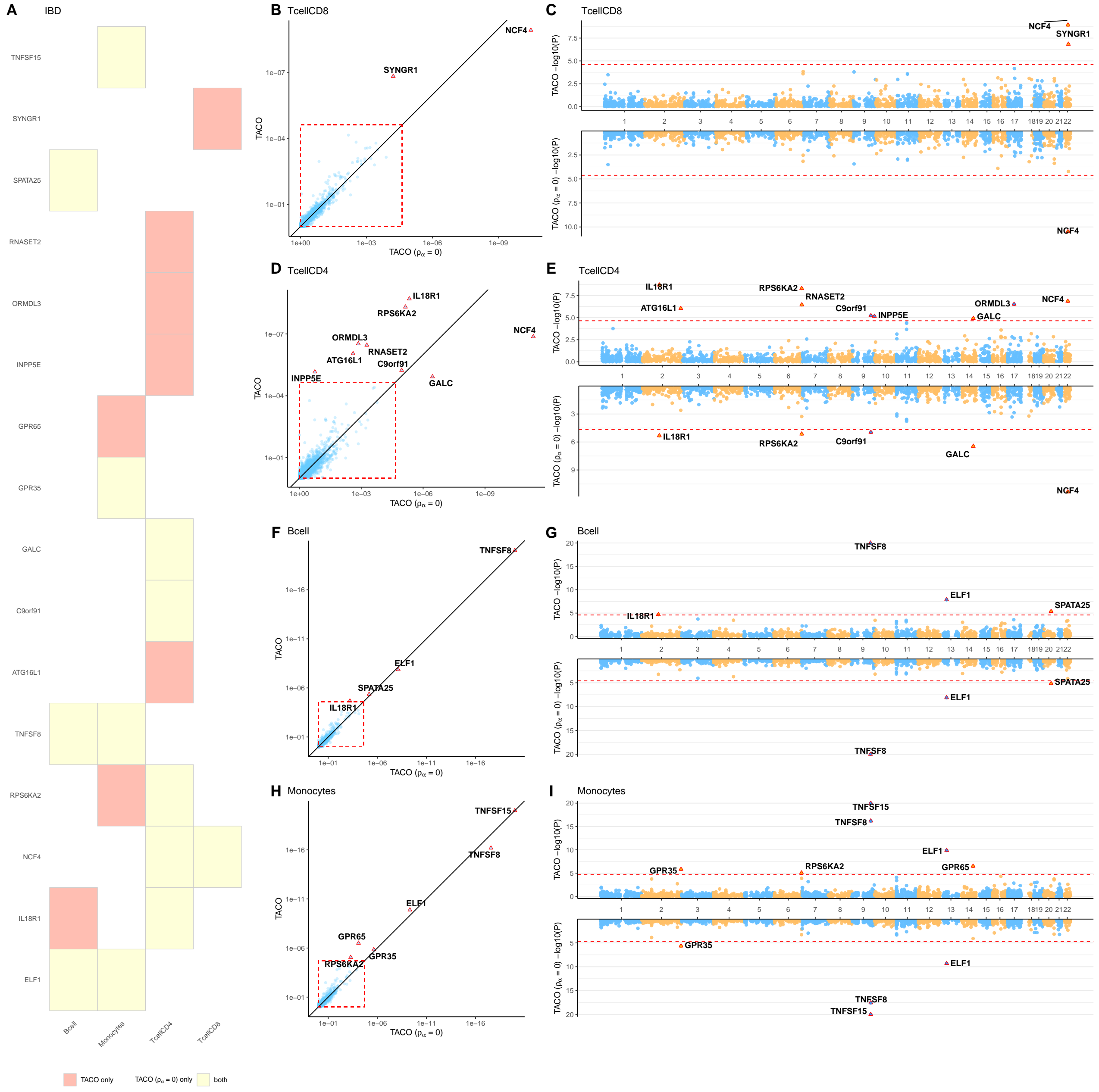

Supplementary Figure S30: Cell-type-level TACO results for inflammatory bowel disease (IBD) in the East Asian population. A. Discovery genes across the four cell types, colored by whether each gene is identified only by TACO, only by TACO ($\rho_\alpha = 0$), or by both. B. Scatter plot of $p$ values (TACO vs. TACO ($\rho_\alpha = 0$)) for CD8 T cells. C. Manhattan plots for CD8 T cells (upper: TACO; lower: TACO ($\rho_\alpha = 0$)). D-E. As in B-C for CD4 T cells. F-G. B cells. H-I. Monocytes.

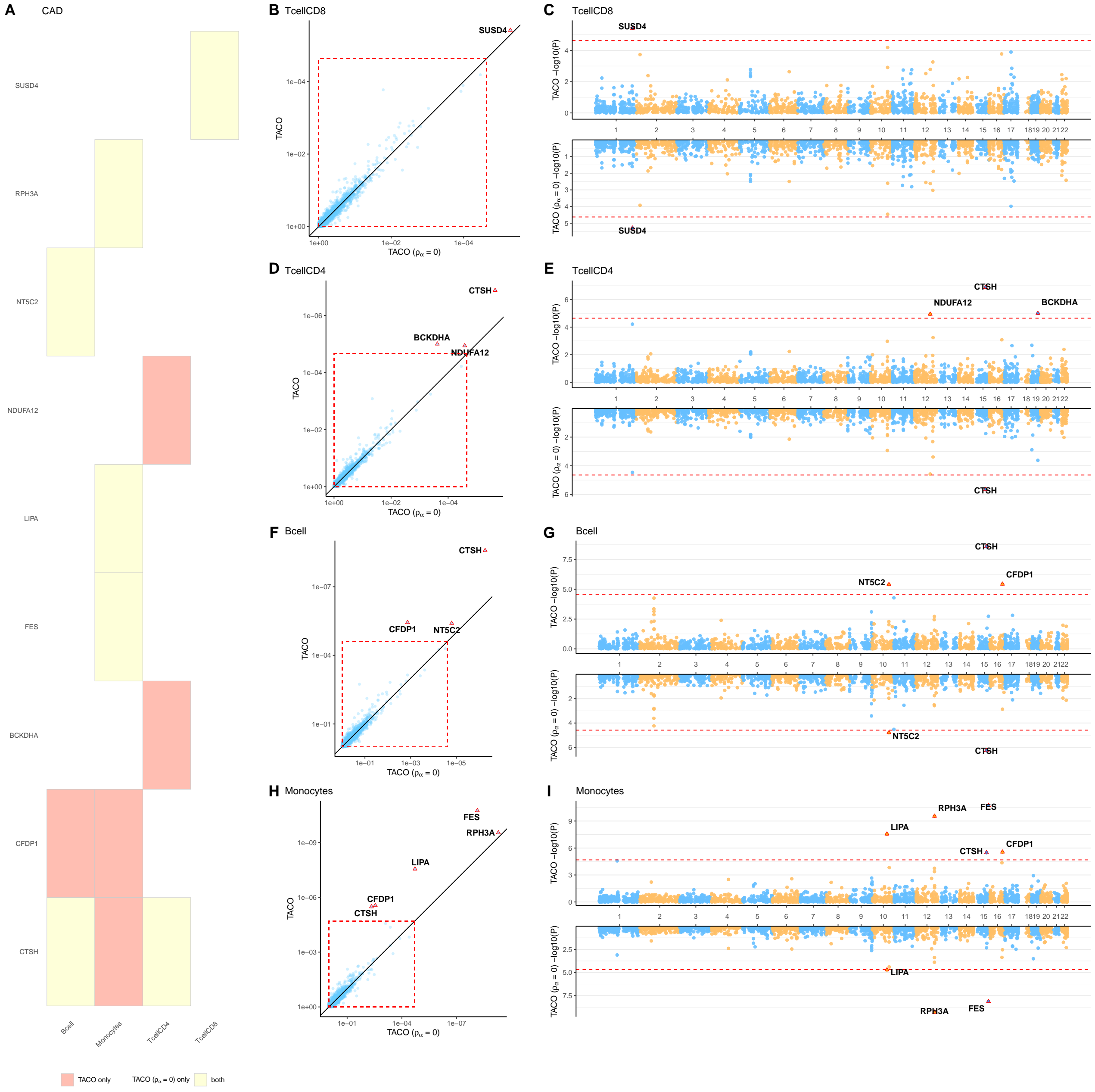

Supplementary Figure S31: Cell-type-level TACO results for coronary artery disease (CAD) in the East Asian population. A. Discovery genes across the four cell types, colored by whether each gene is identified only by TACO, only by TACO ($\rho_\alpha = 0$), or by both. B. Scatter plot of $p$ values (TACO vs. TACO ($\rho_\alpha = 0$)) for CD8 T cells. C. Manhattan plots for CD8 T cells (upper: TACO; lower: TACO ($\rho_\alpha = 0$)). D-E. As in B-C for CD4 T cells. F-G. B cells. H-I. Monocytes.

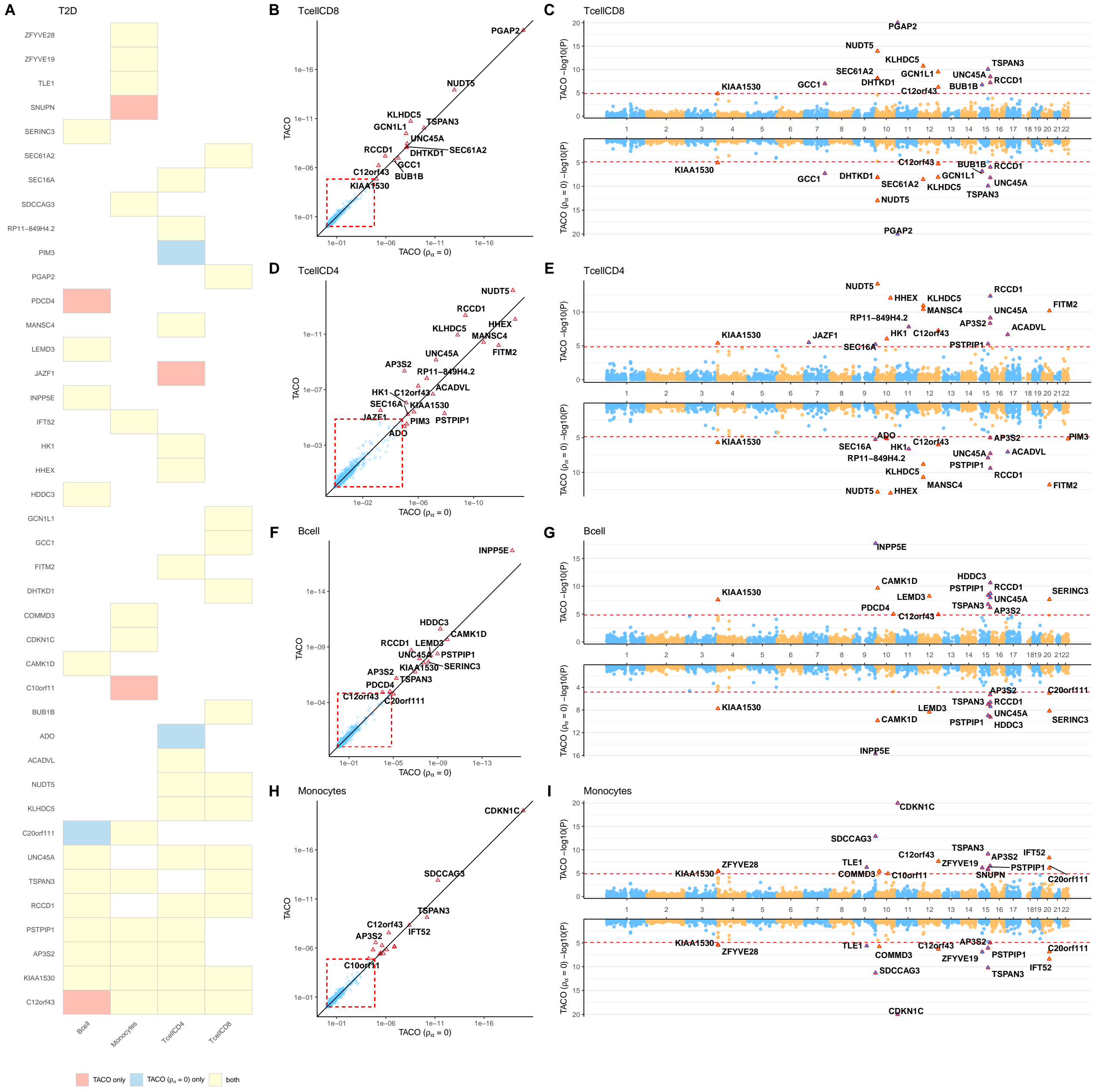

Supplementary Figure S32: Cell-type-level TACO results for type 2 diabetes (T2D) in the East Asian population. A. Discovery genes across the four cell types, colored by whether each gene is identified only by TACO, only by TACO ($\rho_\alpha = 0$), or by both. B. Scatter plot of $p$ values (TACO vs. TACO ($\rho_\alpha = 0$)) for CD8 T cells. C. Manhattan plots for CD8 T cells (upper: TACO; lower: TACO ($\rho_\alpha = 0$)). D-E. As in B-C for CD4 T cells. F-G. B cells. H-I. Monocytes.

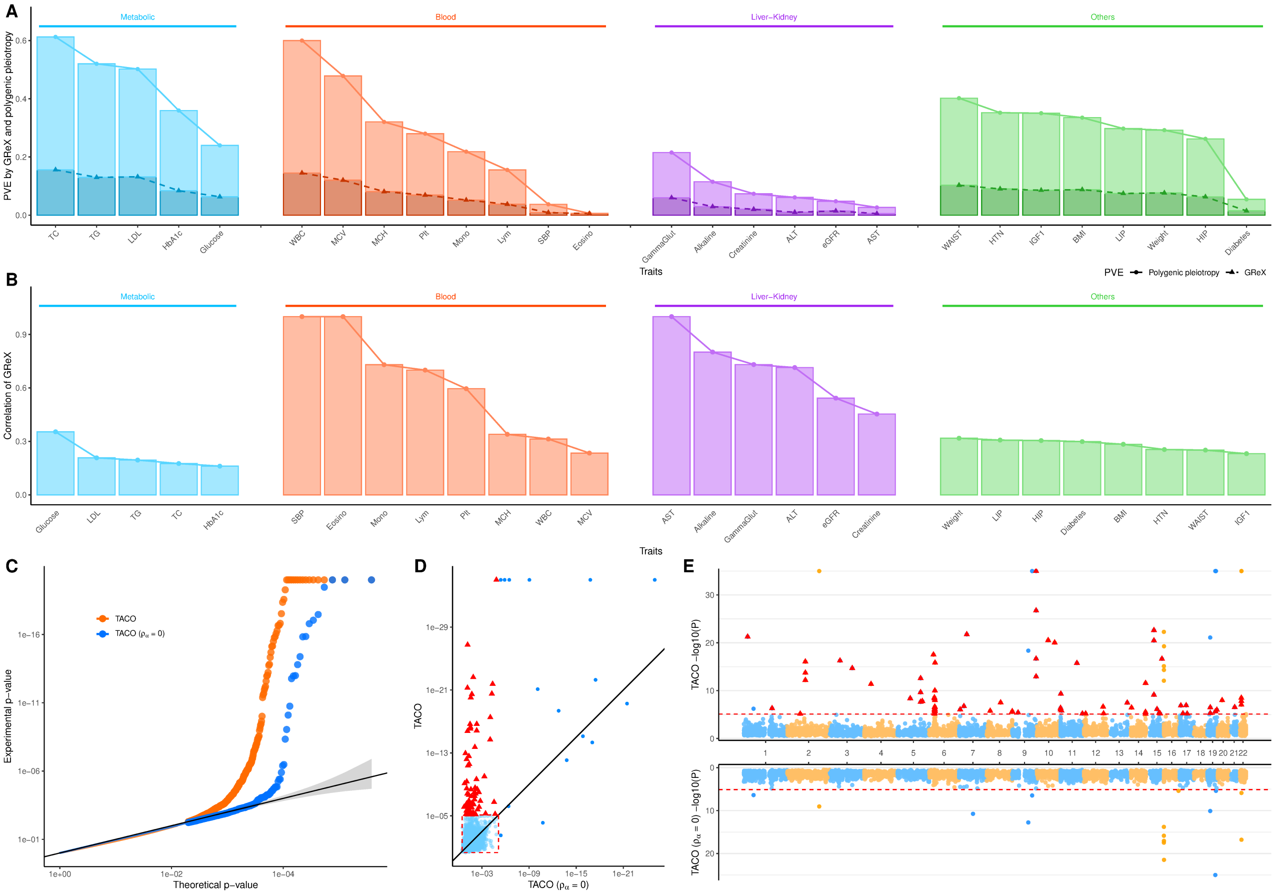

Supplementary Figure S33: Overview of AFR Pan-UKBB results. A. Proportion of variance explained by GReX and pleiotropy. B. Correlation of GReX. C. QQ plot of all discovery genes. D. Scatter plot of all discovery genes. E. Manhattan plot of all discovery genes.

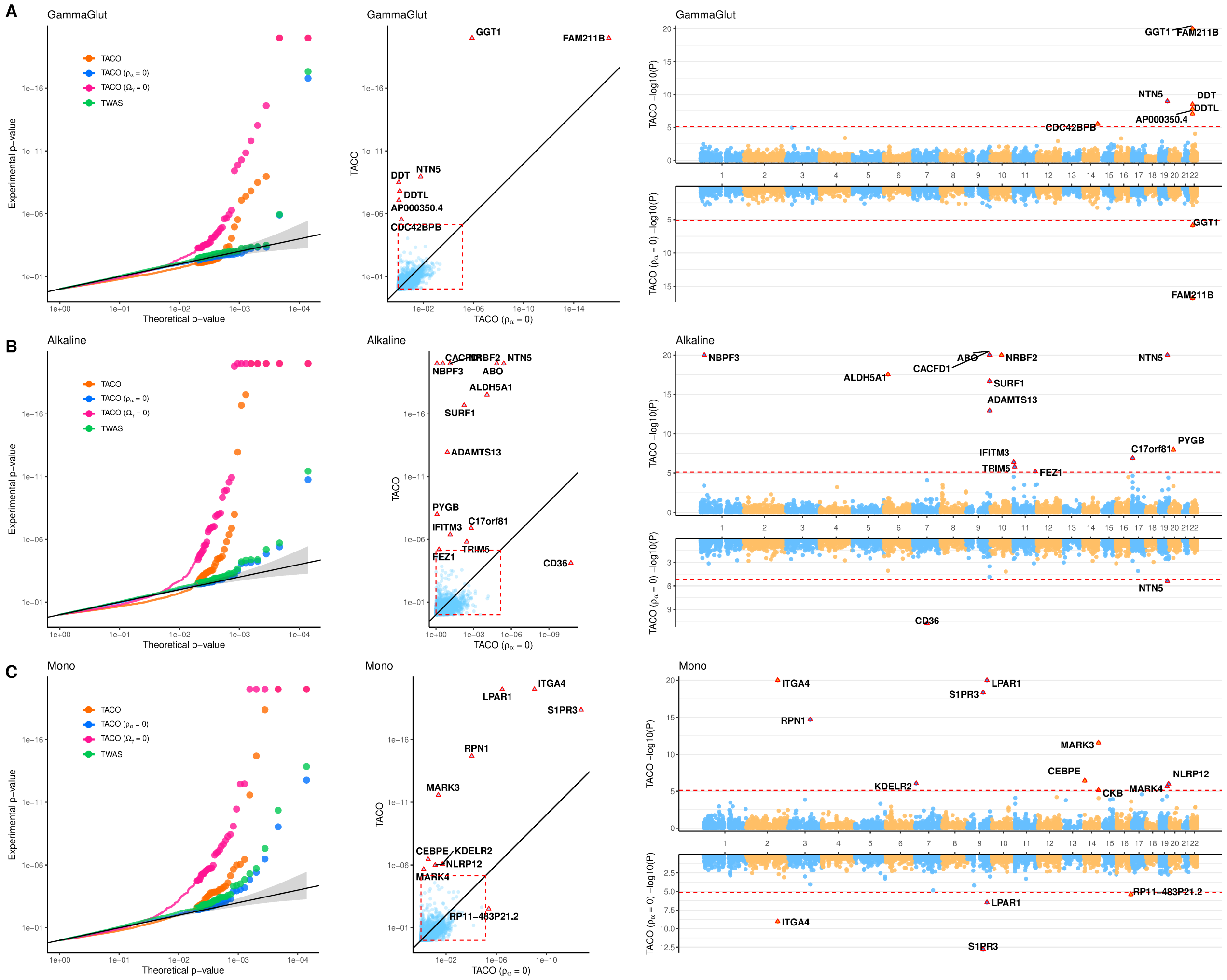

Supplementary Figure S34: QQ plots, scatter plots, and Manhattan plots for AFR Pan-UKBB data. A. GammaGlut. B. Alkaline. C. Mono.

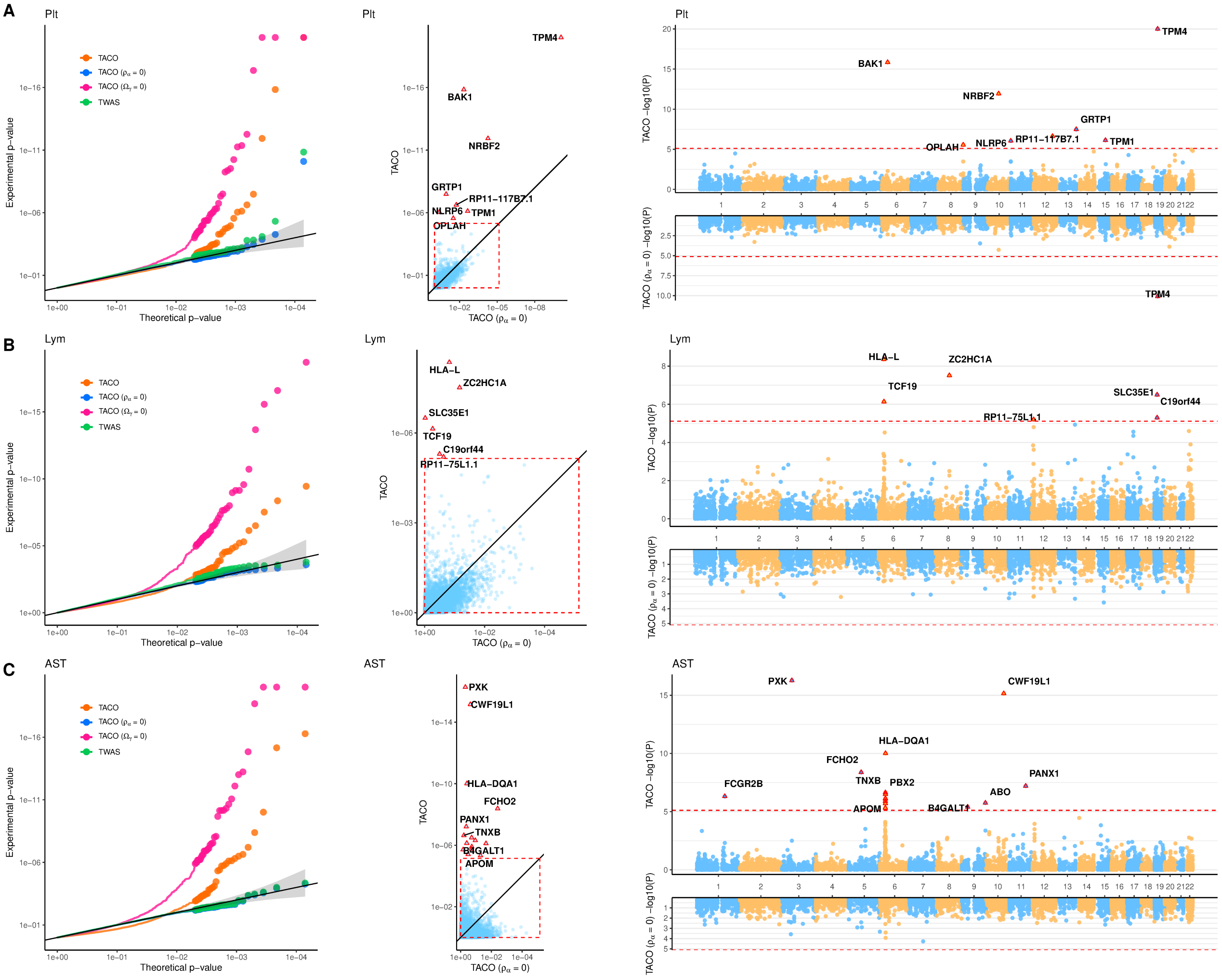

Supplementary Figure S35: QQ plots, scatter plots, and Manhattan plots for AFR Pan-UKBB data. A. Plt. B. Lym. C. AST.

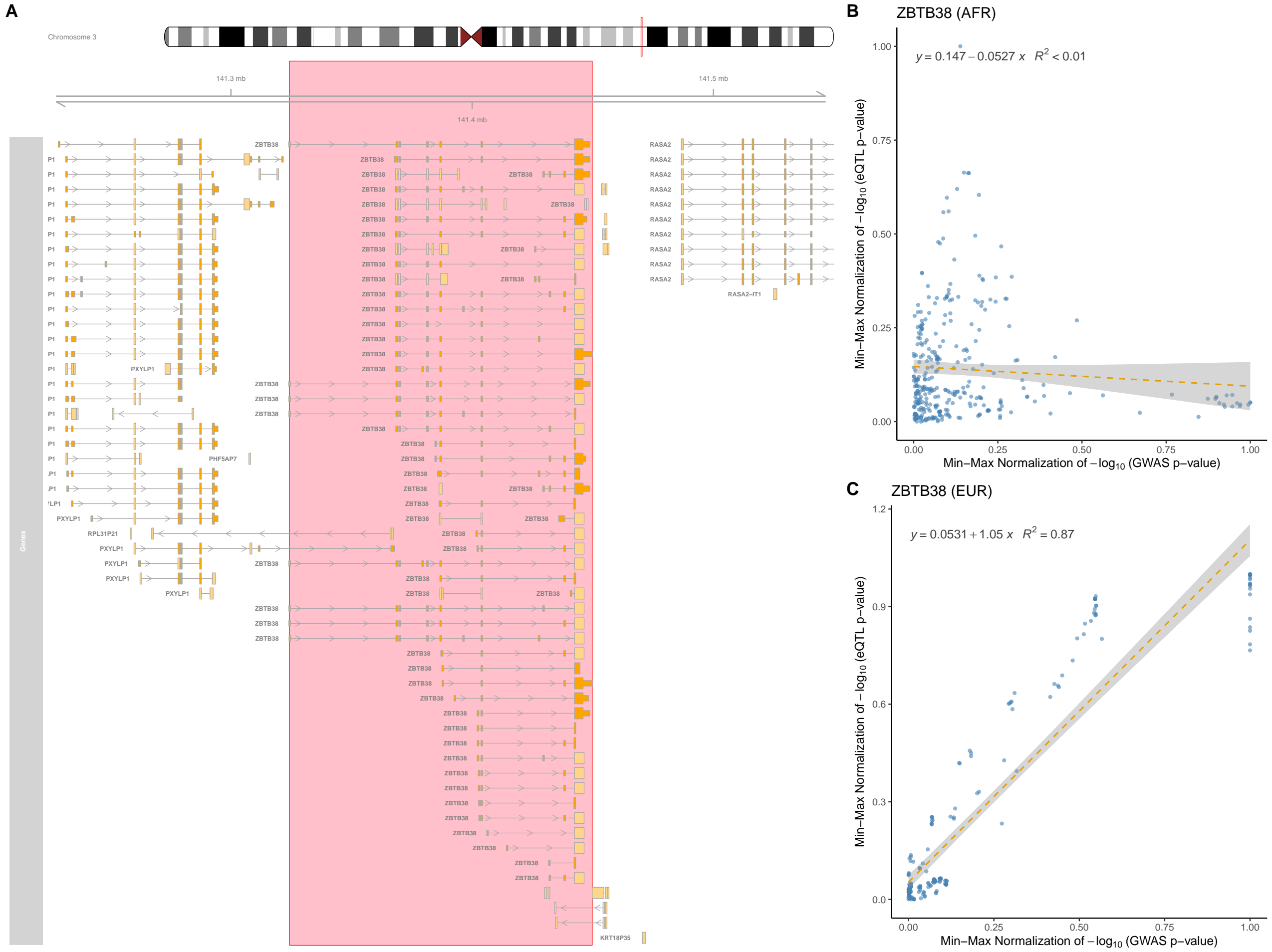

Supplementary Figure S36: Pattern of the significant Height gene *ZBTB38* in AFR. A. Gene track. B. Correlation plot of eQTL and GWAS $p$ values at this gene in AFR. C. Correlation plot of eQTL and GWAS $p$ values at this gene in EUR.

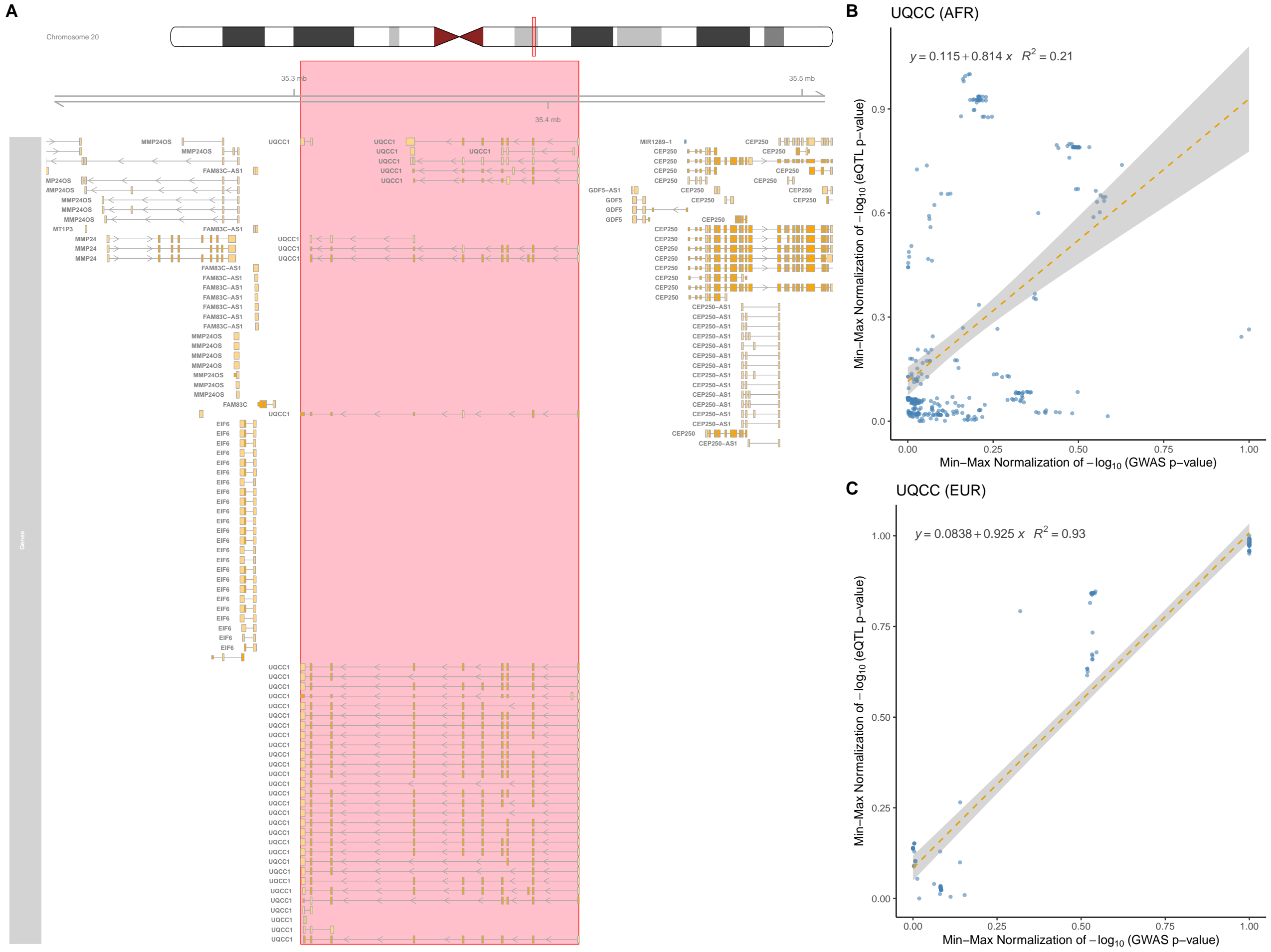

Supplementary Figure S37: Pattern of the significant Height gene *UQCC* in AFR. A. Gene track. B. Correlation plot of eQTL and GWAS $p$ values at this gene in AFR. C. Correlation plot of eQTL and GWAS $p$ values at this gene in EUR.

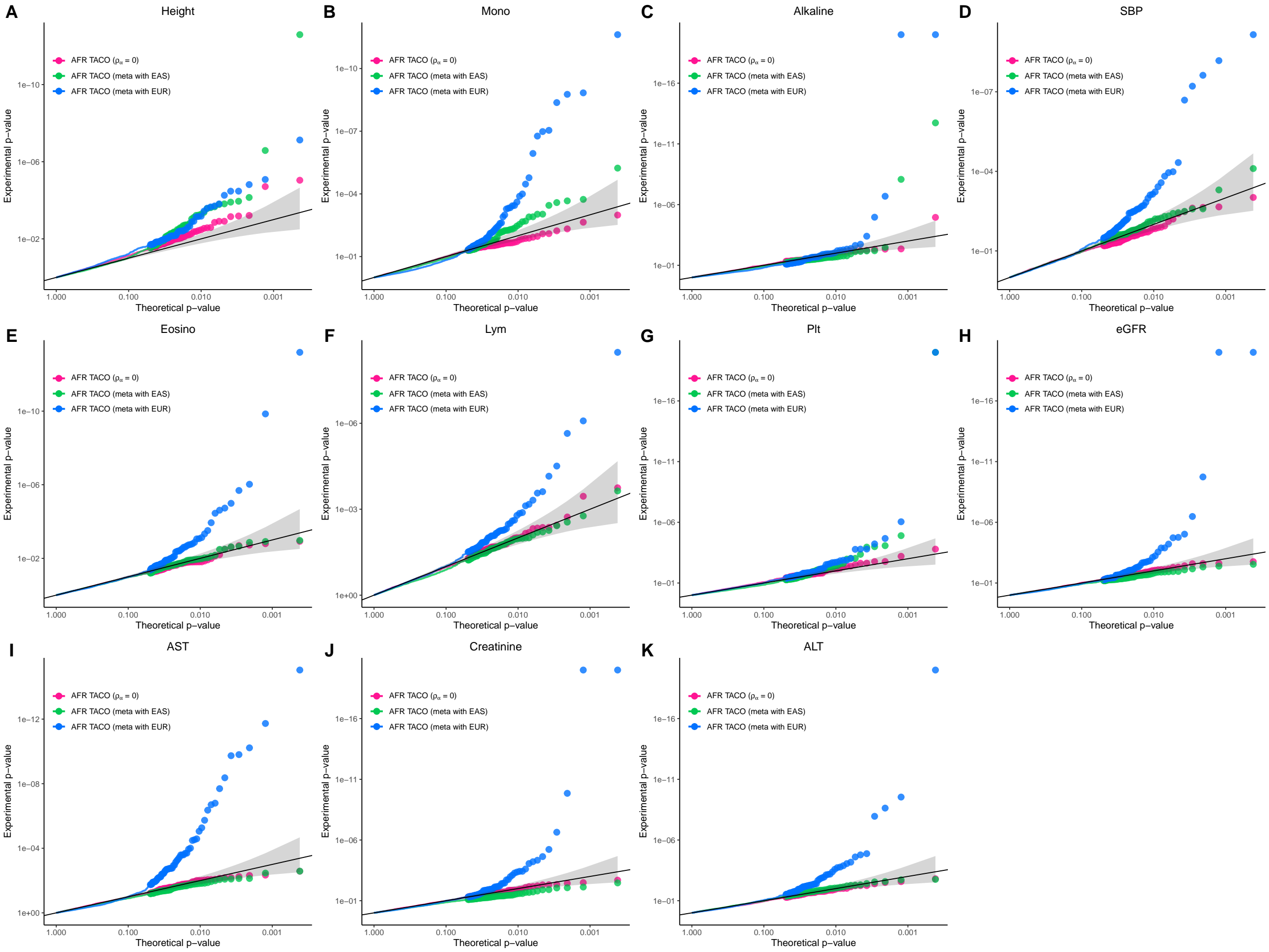

Supplementary Figure S38: QQ plots of TACO AFR meta with EAS and EUR. A-K correspond to the details of 11 traits.

### 2 Supplementary tables

| Data type | Study | Cell types or tissues | #Samples | Sources |
| --- | --- | --- | --- | --- |
| eQTL (predict weights) | MESA | PBMC | EUR (528), EAS (104), AFR (334) | https://www.cell.com/hgg-advances/fulltext/S2666-2477(23)00048-9 |
| eQTL (summary level) | CEDAR | TcellCD8 | EUR (277) | https://www.ebi.ac.uk/eqtl/ |
| eQTL (summary level) | CEDAR | TcellCD4 | EUR (290) | https://www.ebi.ac.uk/eqtl/ |
| eQTL (summary level) | CEDAR | Bcell | EUR (262) | https://www.ebi.ac.uk/eqtl/ |
| eQTL (summary level) | CEDAR | Monocytes | EUR (286) | https://www.ebi.ac.uk/eqtl/ |
| eQTL (summary level) | Jenger | TcellCD8 | EAS (103) | http://jenger.riken.jp/result |
| eQTL (summary level) | Jenger | TcellCD4 | EAS (103) | http://jenger.riken.jp/result |
| eQTL (summary level) | Jenger | Bcell | EAS (104) | http://jenger.riken.jp/result |
| eQTL (summary level) | Jenger | Monocytes | EAS (105) | http://jenger.riken.jp/result |

Supplementary Table S1: eQTL data sources.

| Category | Phenotype | Pheno ID | #Samples | Sources |
|---|---|---|---|---|
| Blood cell | Mean corpuscular hemoglobin | MCH | 408004 | https://pan.ukbb.broadinstitute.org/phenotypes |
| Blood cell | Mean corpuscular volume | MCV | 408005 | https://pan.ukbb.broadinstitute.org/phenotypes |
| Blood cell | Red blood cell count | RBC | 408007 | https://pan.ukbb.broadinstitute.org/phenotypes |
| Blood cell | Platelet count | Plt | 408004 | https://pan.ukbb.broadinstitute.org/phenotypes |
| Blood cell | White blood cell count | WBC | 408002 | https://pan.ukbb.broadinstitute.org/phenotypes |
| Blood cell | Eosinophil count | Eosino | 407277 | https://pan.ukbb.broadinstitute.org/phenotypes |
| Blood cell | Monocyte count | Mono | 407277 | https://pan.ukbb.broadinstitute.org/phenotypes |
| Blood cell | Hematocrit | HT | 408007 | https://pan.ukbb.broadinstitute.org/phenotypes |
| Blood cell | Lymphocyte count | Lym | 407277 | https://pan.ukbb.broadinstitute.org/phenotypes |
| Blood cell | Hemoglobin | HB | 408006 | https://pan.ukbb.broadinstitute.org/phenotypes |
| Blood pressure | Systolic blood pressure | SBP | 396663 | https://pan.ukbb.broadinstitute.org/phenotypes |
| Blood pressure | Diastolic blood pressure | DBP | 396667 | https://pan.ukbb.broadinstitute.org/phenotypes |
| Metabolic | HDL-cholesterol | HDL | 367021 | https://pan.ukbb.broadinstitute.org/phenotypes |
| Metabolic | LDL-cholesterol | LDL | 400223 | https://pan.ukbb.broadinstitute.org/phenotypes |
| Metabolic | Triglycerides | TG | 400639 | https://pan.ukbb.broadinstitute.org/phenotypes |
| Metabolic | Total cholesterol | TC | 400963 | https://pan.ukbb.broadinstitute.org/phenotypes |
| Metabolic | Glucose | Glucose | 366759 | https://pan.ukbb.broadinstitute.org/phenotypes |
| Metabolic | HbA1c | HbA1c | 400837 | https://pan.ukbb.broadinstitute.org/phenotypes |
| Liver-related | Alkaline phosphatase | Alkaline | 400988 | https://pan.ukbb.broadinstitute.org/phenotypes |
| Liver-related | $\gamma$-glutamyl transpeptidase | GammaGlut | 400751 | https://pan.ukbb.broadinstitute.org/phenotypes |
| Liver-related | Aspartate transaminase | AST | 399482 | https://pan.ukbb.broadinstitute.org/phenotypes |
| Liver-related | Alanine aminotransferase | ALT | 400822 | https://pan.ukbb.broadinstitute.org/phenotypes |
| Kidney-related | Serum creatinine | Creatinine | 400761 | https://pan.ukbb.broadinstitute.org/phenotypes |
| Kidney-related | Estimated glomerular filtration rate (serum creatinine) | eGFR | 401867 | https://pan.ukbb.broadinstitute.org/phenotypes |
| Anthropometric | Height | Height | 419245 | https://pan.ukbb.broadinstitute.org/phenotypes |
| Anthropometric | Body mass index | BMI | 419163 | https://pan.ukbb.broadinstitute.org/phenotypes |
| Anthropometric | Body weight | Weight | 419316 | https://pan.ukbb.broadinstitute.org/phenotypes |
| Anthropometric | Hip Circumference | HIP | 419757 | https://pan.ukbb.broadinstitute.org/phenotypes |
| Anthropometric | Waist Circumference | WAIST | 419807 | https://pan.ukbb.broadinstitute.org/phenotypes |
| Protein | Albumin | Albumin | 367192 | https://pan.ukbb.broadinstitute.org/phenotypes |
| Protein | Insulin-like growth factor 1 | IGF1 | 398797 | https://pan.ukbb.broadinstitute.org/phenotypes |
| ICD | Type 2 diabetes | Diabetes | 16550 / 403923 | https://pan.ukbb.broadinstitute.org/phenotypes |
| ICD | Hypertension | HTN | 109307 / 311166 | https://pan.ukbb.broadinstitute.org/phenotypes |
| ICD | Hyperlipidemia | LIP | 44006 / 376397 | https://pan.ukbb.broadinstitute.org/phenotypes |

Supplementary Table S2: Summary statistics table of EUR Pan-UKBB.

| Category | Phenotype | Pheno ID | #Samples | Sources |
|---|---|---|---|---|
| Blood cell | Mean corpuscular hemoglobin | MCH | 128028 | https://pheweb.jp/phenotypes |
| Blood cell | Mean corpuscular volume | MCV | 129832 | https://pheweb.jp/phenotypes |
| Blood cell | Red blood cell count | RBC | 153512 | https://pheweb.jp/phenotypes |
| Blood cell | Platelet count | Plt | 148623 | https://pheweb.jp/phenotypes |
| Blood cell | White blood cell count | WBC | 154355 | https://pheweb.jp/phenotypes |
| Blood cell | Eosinophil count | Eosino | 93063 | https://pheweb.jp/phenotypes |
| Blood cell | Monocyte count | Mono | 95119 | https://pheweb.jp/phenotypes |
| Blood cell | Hematocrit | HT | 153015 | https://pheweb.jp/phenotypes |
| Blood cell | Lymphocyte count | Lym | 95717 | https://pheweb.jp/phenotypes |
| Blood cell | Hemoglobin | HB | 152447 | https://pheweb.jp/phenotypes |
| Blood pressure | Systolic blood pressure | SBP | 145505 | https://pheweb.jp/phenotypes |
| Blood pressure | Diastolic blood pressure | DBP | 145515 | https://pheweb.jp/phenotypes |
| Metabolic | HDL-cholesterol | HDL | 74970 | https://pheweb.jp/phenotypes |
| Metabolic | LDL-cholesterol | LDL | 72866 | https://pheweb.jp/phenotypes |
| Metabolic | Triglycerides | TG | 111667 | https://pheweb.jp/phenotypes |
| Metabolic | Total cholesterol | TC | 135808 | https://pheweb.jp/phenotypes |
| Metabolic | Glucose | Glucose | 133336 | https://pheweb.jp/phenotypes |
| Metabolic | HbA1c | HbA1c | 71221 | https://pheweb.jp/phenotypes |
| Liver-related | Alkaline phosphatase | Alkaline | 118886 | https://pheweb.jp/phenotypes |
| Liver-related | $\gamma$-glutamyl transpeptidase | GammaGlut | 133471 | https://pheweb.jp/phenotypes |
| Liver-related | Aspartate transaminase | AST | 150068 | https://pheweb.jp/phenotypes |
| Liver-related | Alanine aminotransferase | ALT | 150545 | https://pheweb.jp/phenotypes |
| Kidney-related | Serum creatinine | Creatinine | 150266 | https://pheweb.jp/phenotypes |
| Kidney-related | Estimated glomerular filtration rate (serum creatinine) | eGFR | 154633 | https://pheweb.jp/phenotypes |
| Anthropometric | Height | Height | 165056 | https://pheweb.jp/phenotypes |
| Anthropometric | Body mass index | BMI | 163835 | https://pheweb.jp/phenotypes |
| Anthropometric | Body weight | Weight | 165419 | https://pheweb.jp/phenotypes |
| Protein | Albumin | Albumin | 120539 | https://pheweb.jp/phenotypes |
| ICD | Type 2 diabetes | Diabetes | 45,383 / 132,032 | https://pheweb.jp/phenotypes |

Supplementary Table S3: Summary statistics table of EAS BBJ.

| Category | Phenotype | Pheno ID | #Samples | Sources |
| --- | --- | --- | --- | --- |
| Blood cell | Red blood cell count | RBC | 54364 | https://koges.leelabsg.org/phenotypes |
| Blood cell | Platelet count | Plt | 53929 | https://koges.leelabsg.org/phenotypes |
| Blood cell | White blood cell count | WBC | 54365 | https://koges.leelabsg.org/phenotypes |
| Blood cell | Hematocrit | HT | 54365 | https://koges.leelabsg.org/phenotypes |
| Blood cell | Hemoglobin | HB | 70643 | https://koges.leelabsg.org/phenotypes |
| Blood pressure | Systolic blood pressure | SBP | 72265 | https://koges.leelabsg.org/phenotypes |
| Blood pressure | Diastolic blood pressure | DBP | 72265 | https://koges.leelabsg.org/phenotypes |
| Metabolic | HDL-cholesterol | HDL | 72297 | https://koges.leelabsg.org/phenotypes |
| Metabolic | LDL-cholesterol | LDL | 72132 | https://koges.leelabsg.org/phenotypes |
| Metabolic | Triglycerides | TG | 72195 | https://koges.leelabsg.org/phenotypes |
| Metabolic | Total cholesterol | TC | 72297 | https://koges.leelabsg.org/phenotypes |
| Metabolic | Glucose | Glucose | 70698 | https://koges.leelabsg.org/phenotypes |
| Metabolic | HbA1c | HbA1c | 38288 | https://koges.leelabsg.org/phenotypes |
| Liver-related | $\gamma$-glutamyl transpeptidase | GammaGlut | 67467 | https://koges.leelabsg.org/phenotypes |
| Liver-related | Aspartate transaminase | AST | 70672 | https://koges.leelabsg.org/phenotypes |
| Liver-related | Alanine aminotransferase | ALT | 70550 | https://koges.leelabsg.org/phenotypes |
| Kidney-related | Serum creatinine | Creatinine | 72297 | https://koges.leelabsg.org/phenotypes |
| Anthropometric | Height | Height | 72288 | https://koges.leelabsg.org/phenotypes |
| Anthropometric | Body mass index | BMI | 72282 | https://koges.leelabsg.org/phenotypes |
| Anthropometric | Body weight | Weight | 72284 | https://koges.leelabsg.org/phenotypes |
| Anthropometric | Hip Circumference | HIP | 72157 | https://koges.leelabsg.org/phenotypes |
| Anthropometric | Waist Circumference | WAIST | 72222 | https://koges.leelabsg.org/phenotypes |
| Protein | Albumin | Albumin | 72296 | https://koges.leelabsg.org/phenotypes |
| ICD | Type 2 diabetes | Diabetes | 5083 / 67127 | https://koges.leelabsg.org/phenotypes |
| ICD | Hypertension | HTN | 14834 / 57395 | https://koges.leelabsg.org/phenotypes |
| ICD | Hyperlipidemia | LIP | 7099 / 65111 | https://koges.leelabsg.org/phenotypes |

Supplementary Table S4: Summary statistics table of EAS KoGES.

| Category | Phenotype | Pheno ID | #Samples | Sources |
| --- | --- | --- | --- | --- |
| Blood cell | Mean corpuscular hemoglobin | MCH | 6281 | https://pan.ukbb.broadinstitute.org/phenotypes |
| Blood cell | Mean corpuscular volume | MCV | 6281 | https://pan.ukbb.broadinstitute.org/phenotypes |
| Blood cell | Platelet count | Plt | 6281 | https://pan.ukbb.broadinstitute.org/phenotypes |
| Blood cell | White blood cell count | WBC | 6281 | https://pan.ukbb.broadinstitute.org/phenotypes |
| Blood cell | Eosinophil count | Eosino | 6262 | https://pan.ukbb.broadinstitute.org/phenotypes |
| Blood cell | Monocyte count | Mono | 6262 | https://pan.ukbb.broadinstitute.org/phenotypes |
| Blood cell | Lymphocyte count | Lym | 6262 | https://pan.ukbb.broadinstitute.org/phenotypes |
| Blood pressure | Systolic blood pressure | SBP | 6551 | https://pan.ukbb.broadinstitute.org/phenotypes |
| Metabolic | LDL-cholesterol | LDL | 6200 | https://pan.ukbb.broadinstitute.org/phenotypes |
| Metabolic | Triglycerides | TG | 6211 | https://pan.ukbb.broadinstitute.org/phenotypes |
| Metabolic | Total cholesterol | TC | 99432 | https://csg.sph.umich.edu/willer/public/glgc-lipids2021/results/ancestry_specific/ |
| Metabolic | Glucose | Glucose | 5750 | https://pan.ukbb.broadinstitute.org/phenotypes |
| Metabolic | HbA1c | HbA1c | 8101 | https://magicinvestigators.org |
| Liver-related | Alkaline phosphatase | Alkaline | 6216 | https://pan.ukbb.broadinstitute.org/phenotypes |
| Liver-related | $\gamma$-glutamyl transpeptidase | GammaGlut | 6212 | https://pan.ukbb.broadinstitute.org/phenotypes |
| Liver-related | Aspartate transaminase | AST | 6180 | https://pan.ukbb.broadinstitute.org/phenotypes |
| Liver-related | Alanine aminotransferase | ALT | 6214 | https://pan.ukbb.broadinstitute.org/phenotypes |
| Kidney-related | Serum creatinine | Creatinine | 6212 | https://pan.ukbb.broadinstitute.org/phenotypes |
| Kidney-related | Estimated glomerular filtration rate (serum creatinine) | eGFR | 6217 | https://pan.ukbb.broadinstitute.org/phenotypes |
| Anthropometric | Height | Height | 41389 | https://www.ebi.ac.uk/gwas/studies/GCST90013466 |
| Anthropometric | Body mass index | BMI | 6545 | https://pan.ukbb.broadinstitute.org/phenotypes |
| ICD | Type 2 diabetes | Diabetes | 668 / 5956 | https://pan.ukbb.broadinstitute.org/phenotypes |

Supplementary Table S5: Summary statistics table of AFR.

| Phenotype | Pheno ID | Ancestry | Case/Control | Source |
|---|---|---|---|---|
| Asthma | Asthma | EAS | 15,044 / 264,364 | https://www.globalbiobankmeta.org/copy-of-participating-groups |
| | | EUR | 73,243 / 752,962 | https://www.globalbiobankmeta.org/copy-of-participating-groups |
| Rheumatoid arthritis | RA | EAS | 11,025 / 162,608 | https://www.nature.com/articles/s41588-022-01213-w |
| | | EUR | 22,350 / 74,823 | https://www.nature.com/articles/s41588-022-01213-w |
| Inflammatory bowel disease | IBD | EAS | 14,393 / 15,456 | https://www.nature.com/articles/s41588-023-01384-0 |
| | | EUR | 25,042 / 34,915 | https://www.nature.com/articles/s41588-023-01384-0 |
| Coronary artery disease | CAD | EAS | 32,512 / 146,214 | https://pheweb.jp/pheno/CAD |
| | | EUR | 181,522 / 984,168 | https://www.nature.com/articles/s41588-022-01233-6 |
| Type 2 diabetes | T2D | EAS | 39,633 / 155,248 | https://www.nature.com/articles/s41586-024-07019-6 |
| | | EUR | 176,650 / 1,083,148 | https://www.nature.com/articles/s41586-024-07019-6 |

Supplementary Table S6: GWAS summary statistics of the immune-related diseases for EAS and EUR. For each disease, the case/control counts and data source are listed separately for the East Asian (EAS) and European (EUR) analyses.

| Phenotype | Var(GReX_EAS) | Var(GReX_EUR) | GReX Cor | Var(Alt_EAS) | Var(Alt_EUR) |
| --- | --- | --- | --- | --- | --- |
| HDL | 0.0184614940457715 | 0.0285756840679502 | 0.582154755745667 | 0.0837331255907352 | 0.144738118451309 |
| LDL | 0.0107231323775475 | 0.0108701342455117 | 0.191797910683972 | 0.0445501358674576 | 0.0552251013403617 |
| Height | 0.0320455187241844 | 0.0468038811169194 | 0.493413566931093 | 0.153784729295503 | 0.238340356630787 |
| BMI | 0.00826532936716639 | 0.0119489475623525 | 0.558761394910904 | 0.0380323526497914 | 0.0584751567996918 |
| Albumin | 0.0149651211233953 | 0.0162300112650091 | 0.408153660992711 | 0.0677158591094321 | 0.0887720574600952 |
| MCV | 0.0240295565916427 | 0.0283112925053763 | 0.480331741136861 | 0.11755323247696 | 0.172191692026702 |
| MCH | 0.0196173220321722 | 0.0290764797801803 | 0.422433645141337 | 0.0923854040208339 | 0.165051084254333 |
| GammaGlut | 0.0144711321204532 | 0.015289195844602 | 0.377673462400752 | 0.0675594809627932 | 0.0784281143778333 |
| Alkaline | 0.0211669945571199 | 0.0353251635548052 | 0.546996485326054 | 0.0984175115614705 | 0.183887057460348 |
| RBC | 0.0172037047457327 | 0.0209636292940988 | 0.419538016152155 | 0.0810920153947579 | 0.121105121174829 |
| Mono | 0.0293822760386023 | 0.0378626453049313 | 0.509510713585745 | 0.135102052861075 | 0.185634505007593 |
| SBP | 0.00781485870442116 | 0.00787538317760784 | 0.451406082380422 | 0.0359835218169622 | 0.0390365360001421 |
| Eosino | 0.0270418773350285 | 0.0277012951920496 | 0.261808037564016 | 0.124645956501419 | 0.136287493700294 |
| Lym | 0.00629119922394314 | 0.0319699125812462 | 0.668591880727144 | 0.0281255545346893 | 0.165979372550245 |
| Plt | 0.0240551802648079 | 0.0407707041581772 | 0.546398479119603 | 0.114296111840179 | 0.217491663818474 |
| eGFR | 0.00844210639386632 | 0.0183523051940043 | 0.459202447088294 | 0.037976700184109 | 0.105393678886847 |
| TG | 0.0223483707105585 | 0.0272567476016225 | 0.364224935849178 | 0.101507678886104 | 0.134788424983243 |
| TC | 0.0084602473349122 | 0.0121739648032644 | 0.374030274742975 | 0.036159489416582 | 0.0619386652198768 |
| HbA1c | 0.0106783846185365 | 0.0167890731637832 | 0.222138684847508 | 0.046543660792557 | 0.0838552294212909 |
| Diabetes | 0.00791575220261033 | 0.00279426989866459 | 0.523441826035778 | 0.0358898036069572 | 0.0135011290349829 |
| AST | 0.00986753411367468 | 0.0159763560010557 | 0.413661167541808 | 0.0441072958636978 | 0.0800827270909648 |
| WBC | 0.0154471568447634 | 0.0293238662284668 | 0.417092729014368 | 0.0718859384434161 | 0.154232932853808 |
| HT | 0.0126207271842723 | 0.0148778069848251 | 0.408056244560322 | 0.0567749843492978 | 0.079931062516869 |
| HB | 0.0130305462668255 | 0.0176136437592768 | 0.391317906952099 | 0.0585656336706091 | 0.0932296613658701 |
| Weight | 0.0158557917997738 | 0.0156469668413788 | 0.445894529940914 | 0.0745407418465231 | 0.0770887791410395 |
| Glucose | 0.00506713974251977 | 0.00523841347023518 | 0.321189114753874 | 0.0218481436017185 | 0.0256598650887785 |
| Creatinine | 0.011296788532724 | 0.0176858119397339 | 0.497828546698607 | 0.0514039937943893 | 0.100838698561505 |
| DBP | 0.0056421232929068 | 0.00879479984338788 | 0.367374670726149 | 0.0253778926958956 | 0.0435170212347895 |
| ALT | 0.0102033792160528 | 0.0104346727249845 | 0.359567309665 | 0.0454351746639829 | 0.0532854104426583 |

Supplementary Table S7: Parameter estimation results for BBJ.

| Phenotype | Var(GReX_EAS) | Var(GReX_EUR) | GReX Cor | Var(Alt_EAS) | Var(Alt_EUR) |
|---|---|---|---|---|---|
| HDL | 0.020242197587968 | 0.0195193862765469 | 0.589029607875976 | 0.0880215734599272 | 0.100891795020201 |
| LDL | 0.0125686036813835 | 0.011397624080124 | 0.31607369444531 | 0.0504686086678672 | 0.0564087621903045 |
| Height | 0.0209954350630376 | 0.0473261348030625 | 0.581417709829683 | 0.0957579408092227 | 0.233210644183167 |
| BMI | 0.0216113132551752 | 0.011477426014364 | 0.411317093438177 | 0.0955960698760442 | 0.0552423348819839 |
| Albumin | 0.0178366247126688 | 0.016174952131625 | 0.556122204249974 | 0.0774140460998734 | 0.0858472687029975 |
| GammaGlut | 0.0241077331965524 | 0.0155658105524797 | 0.449714522365651 | 0.103631024033741 | 0.079017769639993 |
| RBC | 0.0288389688188677 | 0.0209946295212916 | 0.541929916274395 | 0.130096176978983 | 0.111072414454883 |
| SBP | 0.020016797644897 | 0.00854311050943389 | 0.351895578929101 | 0.0850871398258609 | 0.0410669649633766 |
| Plt | 0.0475454918364442 | 0.0415672242597106 | 0.510228144469107 | 0.210634406663141 | 0.215444314135791 |
| TG | 0.0201560968725451 | 0.0191658457823453 | 0.49575614705166 | 0.0885148301041925 | 0.0944522894172867 |
| TC | 0.0161812485862129 | 0.0134752278878288 | 0.424308713568769 | 0.0675827921162752 | 0.0669479273124278 |
| HbA1c | 0.0218827381616422 | 0.0187156824375155 | 0.52667342333609 | 0.0978632677057705 | 0.0903382949645361 |
| Diabetes | 0.000690962539655063 | 0.00295678495531069 | 1 | 0.0033131030624589 | 0.0139231022788754 |
| AST | 0.00978240579376192 | 0.0172882510611764 | 0.585411453815197 | 0.0419206558615697 | 0.0821039097963168 |
| WBC | 0.0159969289200266 | 0.0272721372461439 | 0.525321878631308 | 0.0699317487679928 | 0.136131310978439 |
| HT | 0.0158602212696491 | 0.0154242383885038 | 0.487345241213464 | 0.0708531261367674 | 0.0782951533819343 |
| HB | 0.0204429991478618 | 0.0178756055056958 | 0.453759710855701 | 0.0911366417799798 | 0.0887082446049794 |
| Weight | 0.0174644610554893 | 0.0167875707564813 | 0.489965704148219 | 0.0778450849139443 | 0.0818691477838725 |
| Glucose | 0.0104361090432089 | 0.00486256374631693 | 0.43888749526746 | 0.046747847641484 | 0.0231552353146019 |
| Creatinine | 0.0162158716981318 | 0.0184663534338865 | 0.622716475135468 | 0.0721208845704673 | 0.0986800191860345 |
| DBP | 0.0112685704558588 | 0.00908918565749181 | 0.433503918552137 | 0.0481250541141571 | 0.0432255401759895 |
| HTN | 0.00518153486195443 | 0.00684332306104218 | 0.734155937416235 | 0.0230334205150596 | 0.0332905605440855 |
| HIP | 0.0169470935882279 | 0.0133025723372717 | 0.431095621977721 | 0.0750203873213645 | 0.0650701493479088 |
| WAIST | 0.0232136807562871 | 0.00936092157366784 | 0.328714096146492 | 0.101562703887649 | 0.0463592531796236 |
| LIP | 0.0020410297184303 | 0.00180517274300676 | 0.747252308179222 | 0.00865376848991605 | 0.00855893804483837 |
| ALT | 0.00905024458328206 | 0.01115059042368 | 0.62715444686232 | 0.0394004129082354 | 0.0549800265693727 |

Supplementary Table S8: Parameter estimation results for KoGES.

| Phenotype | Var(GReX_EAS) | Var(GReX_EUR) | GReX Cor | Var(Alt_EAS) | Var(Alt_EUR) |
|---|---|---|---|---|---|
| LDL | 0.131841231788786 | 0.0172172558498532 | 0.207782446929789 | 0.502135713913454 | 0.0767623161552014 |
| Height | 0.03009648532744 | 0.0780181366545429 | 0.796498980524921 | 0.126023867213728 | 0.348108056112529 |
| BMI | 0.087794375085079 | 0.0202523350064935 | 0.283879656798487 | 0.335078864966603 | 0.0916112466487349 |
| MCV | 0.120301335204991 | 0.0544511085471485 | 0.234407525817952 | 0.478455684589816 | 0.279013580927029 |
| MCH | 0.0809625903976221 | 0.0527736801573754 | 0.33982432538245 | 0.32042230237945 | 0.262246265656815 |
| GammaGlut | 0.0598860035045496 | 0.0368782094318106 | 0.731157420140462 | 0.215252240010142 | 0.216658395861946 |
| Alkaline | 0.0293006165762499 | 0.0572103298608287 | 0.801096532822314 | 0.114774900695612 | 0.265641667156951 |
| Mono | 0.0520174567853046 | 0.0547010224152974 | 0.730160280277229 | 0.218202128834598 | 0.24416191258866 |
| SBP | 0.00885286078580749 | 0.014610554051751 | 1 | 0.0373652574731868 | 0.0639522294079399 |
| Eosino | 0.00534499062891084 | 0.0411147221121578 | 1 | 0.0062232162705024 | 0.182201160336213 |
| Lym | 0.0377557404385525 | 0.0443251334288471 | 0.699972357790502 | 0.155350716601898 | 0.205563589419315 |
| Plt | 0.0691964186070866 | 0.0638258325706439 | 0.59552722727583 | 0.279989007372198 | 0.309702120152811 |
| eGFR | 0.0145504846731424 | 0.0272630966587478 | 0.542562388674913 | 0.0478008144714081 | 0.133181827770405 |
| TG | 0.129863713261675 | 0.0312194308643279 | 0.195110456018591 | 0.520137721825386 | 0.13864171284338 |
| TC | 0.0279319707094511 | 0.0196173177516359 | 0.470721141104192 | 0.124113641269304 | 0.0956986975535759 |
| HbA1c | 0.0281654173559875 | 0.027158094422963 | 0.25861382596322 | 0.149335954804187 | 0.131169702900176 |
| Diabetes | 0.0147568660260462 | 0.00447750324904328 | 0.298714328089361 | 0.0544191134467951 | 0.0186910476267038 |
| AST | 0.00545725083384014 | 0.0251572517472737 | 1 | 0.0265097648254697 | 0.109712274081998 |
| WBC | 0.144979430374817 | 0.040869639600096 | 0.313298845089109 | 0.600095249341938 | 0.192720134732558 |
| Glucose | 0.0633163913965682 | 0.0107393565013782 | 0.353814829720062 | 0.239812509269335 | 0.0458235918862603 |
| Creatinine | 0.0202771694234037 | 0.0272260928415927 | 0.453416330725769 | 0.0735032418817916 | 0.132332269016626 |
| ALT | 0.00999046107882894 | 0.0194678539439527 | 0.714282348863109 | 0.0611556046205075 | 0.0882136267756198 |

Supplementary Table S9: Parameter estimation results for AFR.

### 3 Supplementary notes

#### 3.1 Background

Transcriptome-wide association studies (TWASs) aim to identify genes whose genetically regulated expression (GReX) is associated with complex traits. The standard framework, exemplified by methods such as FUSION, integrates expression quantitative trait loci (eQTL) reference panels with GWAS data to infer gene-trait associations. First, regulatory effect sizes are estimated using a reference panel with individual-level genotype and gene expression data. For a given gene $g$ in population 1, the expression level $\boldsymbol{y}_{1g} \in \mathbb{R}^{m_1}$ is modeled as a linear function of the genotype matrix $\boldsymbol{X}_{1g} \in \mathbb{R}^{m_1 \times p_g}$ of cis-SNPs:

$$\boldsymbol{y}_{1g} = \boldsymbol{X}_{1g}\boldsymbol{\beta}_{1g} + \boldsymbol{e}_1, \tag{S1}$$

where $\boldsymbol{\beta}_{1g}$ is the vector of cis-eQTL effect sizes and $\boldsymbol{e}_1$ represents environmental noise. Methods like FUSION typically employ penalized regression (e.g., Elastic Net, LASSO) or Bayesian Sparse Linear Mixed Models (BSLMM) to estimate these weights $\hat{\boldsymbol{\beta}}_{1g}$ from the reference panel.

Next, these learned weights are used to predict the GReX component for individuals in a GWAS cohort. The phenotype $\boldsymbol{t}_1 \in \mathbb{R}^{n_1}$ is modeled as being mediated by the predicted expression:

$$\boldsymbol{t}_1 = \boldsymbol{X}_{t1g}\boldsymbol{\beta}_{1g}\alpha_{1g} + \boldsymbol{\epsilon}_1, \tag{S2}$$

where $\boldsymbol{X}_{t1g}$ is the genotype matrix in the GWAS cohort, $\alpha_{1g}$ denotes the effect size of the GReX on the phenotype, and $\boldsymbol{\epsilon}_1$ is the residual. To identify significant gene-trait associations, TWAS tests the null hypothesis $H_0 : \alpha_{1g} = 0$. Using the estimated eQTL weights $\hat{\boldsymbol{\beta}}_{1g}$, the marginal TWAS effect size $\hat{\alpha}_{1g}$ is estimated by regressing the phenotype $\boldsymbol{t}_1$ on the predicted GReX $\boldsymbol{X}_{t1g}\hat{\boldsymbol{\beta}}_{1g}$. Assuming the predicted GReX is standardized, the estimator and its standard error are given by:

$$\hat{\alpha}_{1g} = \frac{1}{n_1}(\boldsymbol{X}_{t1g}\hat{\boldsymbol{\beta}}_{1g})^\top \boldsymbol{t}_1, \quad \hat{s}_{1g} \approx \frac{1}{\sqrt{n_1}}, \tag{S3}$$

which forms the basis for the Wald-type test statistics used in FUSION to quantify the association evidence.

However, individual-level GWAS data (i.e., $\boldsymbol{X}_{t1g}$ and $\boldsymbol{t}_1$) are often unavailable due to privacy concerns. To address this, FUSION introduces a summary-statistic-based approach to infer the TWAS association directly from GWAS summary statistics and linkage disequilibrium (LD) reference panels. The core idea is to express the TWAS $z$ score as a function of the vector of SNP-level GWAS $z$ scores, denoted as $\boldsymbol{Z}_{1g} \in \mathbb{R}^{p_g}$.

The derivation begins with the marginal TWAS regression of the trait on predicted GReX,

$$\boldsymbol{t}_1 = \hat{\boldsymbol{G}}_{1g}\alpha_{1g} + \boldsymbol{\epsilon}_1, \qquad \hat{\boldsymbol{G}}_{1g} = \boldsymbol{X}_{t1g}\hat{\boldsymbol{\beta}}_{1g}. \tag{S4}$$

The OLS estimator is

$$\hat{\alpha}_{1g} = \frac{\hat{\boldsymbol{G}}_{1g}^\top \boldsymbol{t}_1}{\hat{\boldsymbol{G}}_{1g}^\top \hat{\boldsymbol{G}}_{1g}}, \quad \widehat{\mathrm{se}}(\hat{\alpha}_{1g}) \approx \sqrt{\frac{\hat{\sigma}_\epsilon^2}{\hat{\boldsymbol{G}}_{1g}^\top \hat{\boldsymbol{G}}_{1g}}}. \tag{S5}$$

Assuming the trait is standardized and $\hat{\sigma}_{\epsilon}^2 \approx 1$, the TWAS Wald statistic can be written as

$$Z_{TWAS,1g} = \frac{\hat{\alpha}_{1g}}{\widehat{\mathrm{se}}(\hat{\alpha}_{1g})} \approx \frac{\hat{\boldsymbol{G}}_{1g}^{\top} \boldsymbol{t}_1}{\sqrt{\hat{\boldsymbol{G}}_{1g}^{\top} \hat{\boldsymbol{G}}_{1g}}}. \tag{S6}$$

Next, note that $\hat{\boldsymbol{G}}_{1g}^{\top} \boldsymbol{t}_1 = \hat{\boldsymbol{\beta}}_{1g}^{\top} (\boldsymbol{X}_{t1g}^{\top} \boldsymbol{t}_1)$. For SNP $j$, under marginal GWAS with standardized genotypes and phenotype, the GWAS $z$ score satisfies

$$Z_{1g,j} \approx \sqrt{n_1}\, \widehat{\mathrm{Cov}}(\boldsymbol{X}_{t1g,j}, \boldsymbol{t}_1) = \frac{1}{\sqrt{n_1}}\, \boldsymbol{X}_{t1g,j}^{\top} \boldsymbol{t}_1, \tag{S7}$$

so that $\boldsymbol{X}_{t1g}^{\top} \boldsymbol{t}_1 \approx \sqrt{n_1}\, \boldsymbol{Z}_{1g}$. Moreover,

$$\hat{\boldsymbol{G}}_{1g}^{\top} \hat{\boldsymbol{G}}_{1g} = \hat{\boldsymbol{\beta}}_{1g}^{\top} (\boldsymbol{X}_{t1g}^{\top} \boldsymbol{X}_{t1g}) \hat{\boldsymbol{\beta}}_{1g} \approx n_1\, \hat{\boldsymbol{\beta}}_{1g}^{\top} \boldsymbol{V}_{1g} \hat{\boldsymbol{\beta}}_{1g}, \tag{S8}$$

where $\boldsymbol{V}_{1g}$ is the SNP correlation (LD) matrix estimated from an ancestry-matched reference panel. Combining the above yields the summary-statistic-based TWAS $z$ score:

$$Z_{TWAS,1g} = \frac{\hat{\boldsymbol{\beta}}_{1g}^{\top} \boldsymbol{Z}_{1g}}{\sqrt{\hat{\boldsymbol{\beta}}_{1g}^{\top} \boldsymbol{V}_{1g} \hat{\boldsymbol{\beta}}_{1g}}}. \tag{S9}$$

#### 3.2 Derivation of gene co-regulation scores and the gene-SNP correlation score

Following the same strategy as GCSC, we approximate the gene co-regulation scores using population-matched reference panels (1000 Genomes Project) by correlating predicted gene expressions for both genes. Specifically, let $\boldsymbol{X}_{1g}^{\mathrm{ref}}$ and $\boldsymbol{X}_{1k}^{\mathrm{ref}}$ denote the reference genotypes for the *cis*-SNPs of genes $g$ and $k$ in population 1 with sample size $n_1^{\mathrm{ref}}$, and define analogously $\boldsymbol{X}_{2g}^{\mathrm{ref}}$ and $\boldsymbol{X}_{2k}^{\mathrm{ref}}$ for population 2 with sample size $n_2^{\mathrm{ref}}$. We then estimate $r_{\mathcal{G},1gk}$ and $r_{\mathcal{G},2gk}$ as

$$r_{\mathcal{G},1gk} \approx \mathbb{E}\left( \hat{\boldsymbol{\beta}}_{1g}^{\top} \left( \boldsymbol{X}_{1g}^{\mathrm{ref}} \right)^{\top} \boldsymbol{X}_{1k}^{\mathrm{ref}} \hat{\boldsymbol{\beta}}_{1k} / n_1^{\mathrm{ref}} \right), \quad r_{\mathcal{G},2gk} \approx \mathbb{E}\left( \hat{\boldsymbol{\beta}}_{2g}^{\top} \left( \boldsymbol{X}_{2g}^{\mathrm{ref}} \right)^{\top} \boldsymbol{X}_{2k}^{\mathrm{ref}} \hat{\boldsymbol{\beta}}_{2k} / n_2^{\mathrm{ref}} \right). \tag{S10}$$

Similarly, $r_{\mathcal{S},1gj}$ and $r_{\mathcal{S},2gj}$ can also be approximated with

$$r_{\mathcal{S},1gj} \approx \mathbb{E}\left( \hat{\boldsymbol{\beta}}_{1g}^{\top} (\boldsymbol{X}_{1g}^{\mathrm{ref}})^{\top} \boldsymbol{X}_{1j}^{\mathrm{ref}} / n_1^{\mathrm{ref}} \right), \quad r_{\mathcal{S},2gj} \approx \mathbb{E}\left( \hat{\boldsymbol{\beta}}_{2g}^{\top} (\boldsymbol{X}_{2g}^{\mathrm{ref}})^{\top} \boldsymbol{X}_{2j}^{\mathrm{ref}} / n_2^{\mathrm{ref}} \right). \tag{S11}$$

#### 3.3 Derivation of the covariance of marginal effect size

We derive the unconditioned moments of the following equation:

$$\begin{bmatrix} \hat{\alpha}_{1g} \\ \hat{\alpha}_{2g} \end{bmatrix} = \begin{bmatrix} \tilde{\alpha}_{1g} \\ \tilde{\alpha}_{2g} \end{bmatrix} + \begin{bmatrix} \tilde{\gamma}_{1g} \\ \tilde{\gamma}_{2g} \end{bmatrix} + \begin{bmatrix} e_{1g} \\ e_{2g} \end{bmatrix}. \tag{S12}$$

We first apply the law of total expectation to obtain the first moments of $\hat{\alpha}_{1g}$ and $\hat{\alpha}_{2g}$:

$$\mathbb{E}(\hat{\alpha}_{1g}) = \mathbb{E}(\mathbb{E}(\hat{\alpha}_{1g} \mid \boldsymbol{\alpha}_1)) = 0, \quad \mathbb{E}(\hat{\alpha}_{2g}) = \mathbb{E}(\mathbb{E}(\hat{\alpha}_{2g} \mid \boldsymbol{\alpha}_2)) = 0. \tag{S13}$$

By the law of total variance, we have

$$
\begin{aligned}
\mathbb{E}\big(\hat{\alpha}_{1g}^2\big) &= \mathrm{Var}(\hat{\alpha}_{1g}) \\
&\overset{\text{①}}{=} \mathbb{E}(\mathrm{Var}(\hat{\alpha}_{1g} \mid \boldsymbol{X}_{t1})) + \mathrm{Var}(\mathbb{E}(\hat{\alpha}_{1g} \mid \boldsymbol{X}_{t1})) \\
&= \mathbb{E}\left(\frac{1}{n_1^2}\mathrm{Var}\Big((\boldsymbol{X}_{t1g}\hat{\boldsymbol{\beta}}_{1g})^\top \boldsymbol{t}_1 \mid \boldsymbol{X}_{t1}\Big)\right) + 0 \\
&= \mathbb{E}\Bigg(\sum_{k=1}^{G}\left(\frac{(\boldsymbol{X}_{t1g}\hat{\boldsymbol{\beta}}_{1g})^\top \boldsymbol{X}_{t1k}\boldsymbol{\beta}_{1k}}{n_1}\right)^2 \mathrm{Var}(\alpha_{1k}) + \sum_{j=1}^{p}\left(\frac{(\boldsymbol{X}_{t1g}\hat{\boldsymbol{\beta}}_{1g})^\top \boldsymbol{X}_{t1j}}{n_1}\right)^2 \mathrm{Var}(\gamma_{1j}) \\
&\quad + \frac{1}{n_1^2}\mathrm{Var}\Big((\boldsymbol{X}_{t1g}\hat{\boldsymbol{\beta}}_{1g})^\top \boldsymbol{\epsilon}_1 \,\Big|\, \boldsymbol{X}_{t1}\Big)\Bigg) \\
&\overset{\text{②}}{=} \omega_{\alpha 1}\, \mathbb{E}\left(\sum_{k=1}^{G}\left(\frac{(\boldsymbol{X}_{t1g}\hat{\boldsymbol{\beta}}_{1g})^\top \boldsymbol{X}_{t1k}\boldsymbol{\beta}_{1k}}{n_1}\right)^2\right) + \omega_{\gamma 1}\, \mathbb{E}\left(\sum_{j=1}^{p}\left(\frac{(\boldsymbol{X}_{t1g}\hat{\boldsymbol{\beta}}_{1g})^\top \boldsymbol{X}_{t1j}}{n_1}\right)^2\right) + \frac{\sigma_{\epsilon 1}^2}{n_1} \\
&\overset{\text{③}}{\approx} \omega_{\alpha 1}\sum_{k=1}^{G} r_{\mathcal{G},1gk}^2 + \omega_{\gamma 1}\sum_{j=1}^{p} r_{\mathcal{S},1gj}^2 + \omega_{\alpha 1}\frac{G}{n_1} + \omega_{\gamma 1}\frac{p}{n_1} + \frac{\sigma_{\epsilon 1}^2}{n_1} \\
&\overset{\text{④}}{=} \omega_{\alpha 1}\sum_{k=1}^{G} r_{\mathcal{G},1gk}^2 + \omega_{\gamma 1}\sum_{j=1}^{p} r_{\mathcal{S},1gj}^2 + \frac{1}{n_1} \\
&\overset{\text{⑤}}{\approx} \omega_{\alpha 1}\, l_{\mathcal{G},g1} + \omega_{\gamma 1}\, l_{\mathcal{S},g1} + \hat{s}_{1g}^2.
\end{aligned}
\tag{S14}
$$

These equalities and approximations can be understood as follows. First, in ①, the conditional expectation vanishes since

$$
\mathbb{E}(\hat{\alpha}_{1g} \mid \boldsymbol{X}_{t1}) = \tfrac{1}{n_1}\left(\boldsymbol{X}_{t1g}\hat{\boldsymbol{\beta}}_{1g}\right)^\top \mathbb{E}(\boldsymbol{t}_1 \mid \boldsymbol{X}_{t1}) = 0. \tag{S15}
$$

Next, in ②, the conditional variance reduces to

$$
\mathrm{Var}\Big((\boldsymbol{X}_{t1g}\hat{\boldsymbol{\beta}}_{1g})^\top \boldsymbol{\epsilon}_1 \,\Big|\, \boldsymbol{X}_{t1}\Big) = (\boldsymbol{X}_{t1g}\hat{\boldsymbol{\beta}}_{1g})^\top\, \mathrm{Var}(\boldsymbol{\epsilon}_1)\, \boldsymbol{X}_{t1g}\hat{\boldsymbol{\beta}}_{1g} = \sigma_{\epsilon 1}^2\, \|\boldsymbol{X}_{t1g}\hat{\boldsymbol{\beta}}_{1g}\|_2^2 = \sigma_{\epsilon 1}^2. \tag{S16}
$$

In ③, the quadratic terms are approximated by

$$
\mathbb{E}\left(\Big(\frac{(\boldsymbol{X}_{t1g}\hat{\boldsymbol{\beta}}_{1g})^\top \boldsymbol{X}_{t1k}\boldsymbol{\beta}_{1k}}{n_1}\Big)^2\right) = \left(\mathbb{E}\left(\frac{(\boldsymbol{X}_{t1g}\hat{\boldsymbol{\beta}}_{1g})^\top \boldsymbol{X}_{t1g}\boldsymbol{\beta}_{1g}}{n_1}\right)\right)^2 + \mathrm{Var}\left(\frac{(\boldsymbol{X}_{t1g}\hat{\boldsymbol{\beta}}_{1g})^\top \boldsymbol{X}_{t1g}\boldsymbol{\beta}_{1g}}{n_1}\right) \approx r_{\mathcal{G},1gk}^2 + \frac{1}{n_1}, \tag{S17}
$$

and

$$
\mathbb{E}\left(\Big(\frac{(\boldsymbol{X}_{t1g}\hat{\boldsymbol{\beta}}_{1g})^\top \boldsymbol{X}_{t1j}}{n_1}\Big)^2\right) = \left(\mathbb{E}\left(\frac{(\boldsymbol{X}_{t1g}\hat{\boldsymbol{\beta}}_{1g})^\top \boldsymbol{X}_{t1j}}{n_1}\right)\right)^2 + \mathrm{Var}\left(\frac{(\boldsymbol{X}_{t1g}\hat{\boldsymbol{\beta}}_{1g})^\top \boldsymbol{X}_{t1j}}{n_1}\right) \approx r_{\mathcal{S},1gj}^2 + \frac{1}{n_1}. \tag{S18}
$$

Then, in ④, we use the identity

$$
G \cdot \omega_{\alpha 1} + p \cdot \omega_{\gamma 1} + \sigma_{\epsilon 1}^2 = \mathrm{Var}(t_{1i}) = 1. \tag{S19}
$$

Finally, in ⑤, the standardization term is approximated by

$$\hat{s}_{1g} = \sqrt{\frac{\|\boldsymbol{t}_1 - \boldsymbol{X}_{t1g}\hat{\boldsymbol{\beta}}_{1g}\|^2}{n_1\, \hat{\boldsymbol{\beta}}_{1g}^{\top} \boldsymbol{X}_{t1g}^{\top} \boldsymbol{X}_{t1g} \hat{\boldsymbol{\beta}}_{1g}}} \;\approx\; \frac{1}{\sqrt{n_1}}. \tag{S20}$$

Similarly, we can derive $\mathbb{E}\big(\hat{\alpha}_{2g}^2\big) \approx \omega_{\alpha 2}\, l_{\mathcal{G},g2} + \omega_{\gamma 2}\, l_{\mathcal{S},g2} + \hat{s}_{2g}^2$, and the covariance between $\hat{\alpha}_{1g}$ and $\hat{\alpha}_{2g}$ can be obtained as follows:

$$\begin{aligned}
\mathrm{Cov}(\hat{\alpha}_{1g}, \hat{\alpha}_{2g}) &= \mathbb{E}(\hat{\alpha}_{1g}\hat{\alpha}_{2g}) \\
&= \frac{1}{n_1 n_2}\, \mathbb{E}\Big(\mathbb{E}\Big((\boldsymbol{X}_{t1g}\hat{\boldsymbol{\beta}}_{1g})^{\top} \boldsymbol{t}_1\, \boldsymbol{t}_2^{\top} \boldsymbol{X}_{t2g}\hat{\boldsymbol{\beta}}_{2g} \,\Big|\, \boldsymbol{X}_{t1}, \boldsymbol{X}_{t2}\Big)\Big) \\
&= \frac{1}{n_1 n_2}\, \mathbb{E}\Big((\boldsymbol{X}_{t1g}\hat{\boldsymbol{\beta}}_{1g})^{\top}\, \mathbb{E}\Big((\boldsymbol{X}_{t1}\boldsymbol{\beta}_1\boldsymbol{\alpha}_1 + \boldsymbol{X}_{t1}\boldsymbol{\gamma}_1 + \boldsymbol{\epsilon}_1)(\boldsymbol{X}_{t2}\boldsymbol{\beta}_2\boldsymbol{\alpha}_2 + \boldsymbol{X}_{t2}\boldsymbol{\gamma}_2 + \boldsymbol{\epsilon}_2)^{\top} \,\Big|\, \boldsymbol{X}_{t1}, \boldsymbol{X}_{t2}\Big)\, \boldsymbol{X}_{t2g}\hat{\boldsymbol{\beta}}_{2g}\Big) \\
&= \frac{1}{n_1 n_2}\, \mathbb{E}\Big((\boldsymbol{X}_{t1g}\hat{\boldsymbol{\beta}}_{1g})^{\top} \Big(\boldsymbol{X}_{t1}\boldsymbol{\beta}_1\, \mathbb{E}(\boldsymbol{\alpha}_1\boldsymbol{\alpha}_2^{\top})\, \boldsymbol{\beta}_2^{\top} \boldsymbol{X}_{t2}^{\top} + \boldsymbol{X}_{t1}\, \mathbb{E}(\boldsymbol{\gamma}_1\boldsymbol{\gamma}_2^{\top})\, \boldsymbol{X}_{t2}^{\top}\Big)\, \boldsymbol{X}_{t2g}\hat{\boldsymbol{\beta}}_{2g}\Big) \\
&= \omega_{\alpha 12}\, \mathbb{E}\left(\sum_{k=1}^{G} \frac{(\boldsymbol{X}_{t1g}\hat{\boldsymbol{\beta}}_{1g})^{\top} \boldsymbol{X}_{t1k}\boldsymbol{\beta}_{1k}}{n_1} \cdot \frac{(\boldsymbol{X}_{t2g}\hat{\boldsymbol{\beta}}_{2g})^{\top} \boldsymbol{X}_{t2k}\boldsymbol{\beta}_{2k}}{n_2}\right) \\
&\quad + \omega_{\gamma 12}\, \mathbb{E}\left(\sum_{j=1}^{p} \frac{(\boldsymbol{X}_{t1g}\hat{\boldsymbol{\beta}}_{1g})^{\top} \boldsymbol{X}_{t1j}}{n_1} \cdot \frac{(\boldsymbol{X}_{t2g}\hat{\boldsymbol{\beta}}_{2g})^{\top} \boldsymbol{X}_{t2j}}{n_2}\right) \\
&= \omega_{\alpha 12} \sum_{k=1}^{G} r_{\mathcal{G},1gk}\, r_{\mathcal{G},2gk} + \omega_{\gamma 12} \sum_{j=1}^{p} r_{\mathcal{S},1gj}\, r_{\mathcal{S},2gj} \\
&= \omega_{\alpha 12}\, l_{\mathcal{G},g12} + \omega_{\gamma 12}\, l_{\mathcal{S},g12}.
\end{aligned} \tag{S21}$$

#### 3.4 Covariance of marginal effect sizes accounting for population stratification

We model population stratification following LDSC and derive the covariance of marginal effect sizes in the same way as our previous work LOG-TRAM. Following LDSC, we model population stratification by assuming that the samples in each population are a 50:50 mixture of two sub-groups with the following genetic drift model. First, for individual $i$ in cohort $c \in \{1, 2\}$ and SNP $j$:

$$\mathbb{E}(\boldsymbol{X}_{t\,c\,j} \mid g_i = 0) = f_{cj}, \qquad \mathbb{E}(\boldsymbol{X}_{t\,c\,j} \mid g_i = 1) = -f_{cj}, \qquad \mathrm{Var}(\boldsymbol{X}_{t\,c\,j}) = 1, \tag{S22}$$

where $g_i \in \{0, 1\}$ indexes the sub-group within cohort $c$, and $\{f_{1j}, f_{2j}\}$ denote sub-group-specific allele-frequency shifts. We assume that the genotype matrices $\boldsymbol{X}_{tcj}$ are standardized with mean 0 and variance 1. For each SNP $j$, the genetic drift terms are modeled as

$$f_{1j} \sim \mathcal{N}(0, F_{1,ST}), \qquad f_{2j} \sim \mathcal{N}(0, F_{2,ST}), \tag{S23}$$

where Wright's $F_{1,ST}$ and $F_{2,ST}$ measure the allele frequency differences between the two sub-groups in populations 1 and 2, respectively. The cross-population covariance of drift is defined as

$$\mathrm{Cov}(f_{1j}, f_{2j}) = F_{\mathrm{cov}}, \qquad \mathrm{Cov}(f_{1j}, f_{1k}) = \mathrm{Cov}(f_{2j}, f_{2k}) = 0, \quad j \neq k. \tag{S24}$$

For environmental stratification, we introduce sub-group-specific mean shifts $\sigma_{u1}$ and $\sigma_{u2}$. Assuming comparable stratification levels across populations, we set

$$F_{1,ST} \approx F_{2,ST} := F_{ST}, \qquad \sigma_{u1} \approx \sigma_{u2} := \sigma_u. \tag{S25}$$

Thus, the phenotype models for the two populations can be written as

$$\begin{aligned}
\boldsymbol{t}_1 &= \sum_{g=1}^{G} \boldsymbol{X}_{t1g}\boldsymbol{\beta}_{1g}\,\alpha_{1g} + \sum_{j=1}^{p} \boldsymbol{X}_{t1j}\,\gamma_{1j} + \boldsymbol{u}_1 + \boldsymbol{\epsilon}_1, \\
\boldsymbol{t}_2 &= \sum_{g=1}^{G} \boldsymbol{X}_{t2g}\boldsymbol{\beta}_{2g}\,\alpha_{2g} + \sum_{j=1}^{p} \boldsymbol{X}_{t2j}\,\gamma_{2j} + \boldsymbol{u}_2 + \boldsymbol{\epsilon}_2,
\end{aligned} \tag{S26}$$

where $\alpha_{cg}$ are the GReX effects, $\gamma_{cj}$ are the pleiotropic effects, $\boldsymbol{u}_c$ are environmental stratification terms, and $\boldsymbol{\epsilon}_c \sim \mathcal{N}(\mathbf{0}, \sigma_{\epsilon c}^2 \boldsymbol{I}_{n_c})$. $\boldsymbol{u}_1 \in \mathbb{R}^{n_1}$ and $\boldsymbol{u}_2 \in \mathbb{R}^{n_2}$ are environmental stratification terms defined by sub-groups as

$$u_{1,i} = \begin{cases} \sigma_u, & i \in \text{sub-group 1}, \\ -\sigma_u, & i \in \text{sub-group 2}, \end{cases} \quad i = 1, \ldots, n_1, \qquad u_{2,i} = \begin{cases} \sigma_u, & i \in \text{sub-group 1}, \\ -\sigma_u, & i \in \text{sub-group 2}, \end{cases} \quad i = 1, \ldots, n_2. \tag{S27}$$

We assume that the environmental stratification term $\boldsymbol{u}$ and the noise term $\boldsymbol{\epsilon}$ are independent. Moreover, we assume the error variances satisfy

$$G \cdot \omega_{\alpha 1} + p \cdot \omega_{\gamma 1} + \sigma_u^2 + \sigma_{\epsilon 1}^2 = \mathrm{Var}(t_{1i}) = 1, \qquad G \cdot \omega_{\alpha 2} + p \cdot \omega_{\gamma 2} + \sigma_u^2 + \sigma_{\epsilon 2}^2 = \mathrm{Var}(t_{2i}) = 1. \tag{S28}$$

Accordingly, we have

$$\begin{aligned}
\mathbb{E}(\mathrm{Var}(\hat{\boldsymbol{\alpha}}_{1g} \mid \boldsymbol{X}_{t1})) &= \mathbb{E}\left( \frac{1}{n_1^2} \,\mathrm{Var}\left( (\boldsymbol{X}_{t1g}\hat{\boldsymbol{\beta}}_{1g})^\top \boldsymbol{t}_1 \,\middle|\, \boldsymbol{X}_{t1} \right) \right) \\
&= \sum_{k \in \mathcal{G}} \omega_{\alpha 1}\, \mathbb{E}\left( \left( \frac{(\boldsymbol{X}_{t1g}\hat{\boldsymbol{\beta}}_{1g})^\top \boldsymbol{X}_{t1k}\boldsymbol{\beta}_{1k}}{n_1} \right)^2 \right) \\
&\quad + \sum_{j \in \mathcal{S}} \omega_{\gamma 1}\, \mathbb{E}\left( \left( \frac{(\boldsymbol{X}_{t1g}\hat{\boldsymbol{\beta}}_{1g})^\top \boldsymbol{X}_{t1j}}{n_1} \right)^2 \right) \\
&\quad + \frac{1}{n_1^2} \,\mathrm{Var}\left( (\boldsymbol{X}_{t1g}\hat{\boldsymbol{\beta}}_{1g})^\top \boldsymbol{u}_1 \right) + \frac{1}{n_1^2} \,\mathrm{Var}\left( (\boldsymbol{X}_{t1g}\hat{\boldsymbol{\beta}}_{1g})^\top \boldsymbol{\epsilon}_1 \right) \\
&\approx \omega_{\alpha 1} \sum_{k \in \mathcal{G}} r_{\mathcal{G},1gk}^2 + \omega_{\gamma 1} \sum_{j \in \mathcal{S}} r_{\mathcal{S},1gj}^2 + h_1^2 F_{ST}^2 + \hat{s}_{1g}^2 \\
&= \omega_{\alpha 1}\, l_{\mathcal{G},g1} + \omega_{\gamma 1}\, l_{\mathcal{S},g1} + h_1^2 F_{ST}^2 + \hat{s}_{1g}^2.
\end{aligned} \tag{S29}$$

Next, we can derive

$$
\begin{aligned}
\mathrm{Var}(\mathbb{E}(\hat{\alpha}_{1g} \mid \boldsymbol{X}_{t1g})) &= \mathrm{Var}\left(\frac{1}{n_1}\,\mathbb{E}\big((\boldsymbol{X}_{t1g}\hat{\boldsymbol{\beta}}_{1g})^\top \boldsymbol{t}_1\big)\right) \\
&= \mathrm{Var}\left(\frac{1}{n_1}\,\mathbb{E}\big((\boldsymbol{X}_{t1g}\hat{\boldsymbol{\beta}}_{1g})^\top \boldsymbol{u}_1\big)\right) \\
&= \mathrm{Var}\left(\sigma_u \sum_j \hat{\beta}_{1g,j} f_{1j}\right) \\
&= \sigma_u^2 \left(\sum_j \hat{\beta}_{1g,j}^2\right) F_{ST},
\end{aligned}
\tag{S30}
$$

where we approximate the linear combination of drift terms. Thus, by the law of total variance, we have

$$
\begin{aligned}
\mathbb{E}\big(\hat{\alpha}_{1g}^2\big) &= \mathrm{Var}(\hat{\alpha}_{1g}) \\
&= \mathbb{E}(\mathrm{Var}(\hat{\alpha}_{1g} \mid \boldsymbol{X}_{t1g})) + \mathrm{Var}(\mathbb{E}(\hat{\alpha}_{1g} \mid \boldsymbol{X}_{t1g})) \\
&\approx \omega_{\alpha 1}\, l_{\mathcal{G},g1} + \omega_{\gamma 1}\, l_{\mathcal{S},g1} + \hat{s}_{1g}^2 \underbrace{\left(1 + n_1 F_{ST} \left(h_1^2 F_{ST} + (\sum_j \hat{\beta}_{1g,j}^2)\sigma_u^2\right)\right)}_{c_1},
\end{aligned}
\tag{S31}
$$

Similarly, we obtain

$$
\mathbb{E}\big(\hat{\alpha}_{2g}^2\big) \approx \omega_{\alpha 2}\, l_{\mathcal{G},g2} + \omega_{\gamma 2}\, l_{\mathcal{S},g2} + \hat{s}_{2g}^2 \underbrace{\left(1 + n_2 F_{ST} \left(h_2^2 F_{ST} + (\sum_j \hat{\beta}_{2g,j}^2)\sigma_u^2\right)\right)}_{c_2},
\tag{S32}
$$

where $h_c^2 = G \cdot \omega_{\alpha c} + p \cdot \omega_{\gamma c}$ is the heritability of $\boldsymbol{t}_c$. These equations show that the intercepts $c_1$ and $c_2$ will deviate from one in the presence of population stratification ($F_{ST} \neq 0$), leading to inflated test statistics. Finally, we derive the covariance between $\hat{\alpha}_{1g}$ and $\hat{\alpha}_{2g}$ as follows:

$$
\begin{aligned}
&\mathrm{Cov}(\hat{\boldsymbol{\alpha}}_{1g}, \hat{\boldsymbol{\alpha}}_{2g}) = \mathbb{E}(\hat{\boldsymbol{\alpha}}_{1g}\hat{\boldsymbol{\alpha}}_{2g}) \\
&= \frac{1}{n_1 n_2}\, \mathbb{E}\Big(\mathbb{E}\Big((\boldsymbol{X}_{t1g}\hat{\boldsymbol{\beta}}_{1g})^\top\, \boldsymbol{t}_1 \boldsymbol{t}_2^\top\, (\boldsymbol{X}_{t2g}\hat{\boldsymbol{\beta}}_{2g}) \,\Big|\, \boldsymbol{X}_{t1g}, \boldsymbol{X}_{t2g}\Big)\Big) \\
&= \frac{1}{n_1 n_2}\, \mathbb{E}\Big((\boldsymbol{X}_{t1g}\hat{\boldsymbol{\beta}}_{1g})^\top\, \mathbb{E}\Big((\boldsymbol{X}_{t1}\boldsymbol{\beta}_1\boldsymbol{\alpha}_1 + \boldsymbol{X}_{t1}\boldsymbol{\gamma}_1 + \boldsymbol{u}_1 + \boldsymbol{\epsilon}_1)\, (\boldsymbol{X}_{t2}\boldsymbol{\beta}_2\boldsymbol{\alpha}_2 + \boldsymbol{X}_{t2}\boldsymbol{\gamma}_2 + \boldsymbol{u}_2 + \boldsymbol{\epsilon}_2)^\top \,\Big|\, \boldsymbol{X}_{t1}, \boldsymbol{X}_{t2}\Big)\, (\boldsymbol{X}_{t2g}\hat{\boldsymbol{\beta}}_{2g})\Big) \\
&= \frac{1}{n_1 n_2}\, \mathbb{E}\Big((\boldsymbol{X}_{t1g}\hat{\boldsymbol{\beta}}_{1g})^\top\, \mathbb{E}\Big(\boldsymbol{X}_{t1}(\boldsymbol{\alpha}_1\boldsymbol{\alpha}_2^\top)\boldsymbol{X}_{t2}^\top + \boldsymbol{X}_{t1}(\boldsymbol{\gamma}_1\boldsymbol{\gamma}_2^\top)\boldsymbol{X}_{t2}^\top + (\boldsymbol{u}_1\boldsymbol{u}_2^\top) + (\boldsymbol{\epsilon}_1\boldsymbol{\epsilon}_2^\top) \,\Big|\, \boldsymbol{X}_{t1}, \boldsymbol{X}_{t2}\Big)\, (\boldsymbol{X}_{t2g}\hat{\boldsymbol{\beta}}_{2g})\Big) \\
&\approx \omega_{\alpha 12} \sum_{k \in \mathcal{G}} r_{\mathcal{G},1gk}\, r_{\mathcal{G},2gk} + \omega_{\gamma 12} \sum_{j \in \mathcal{S}} r_{\mathcal{S},1gj}\, r_{\mathcal{S},2gj} + h_{12} F_{\mathrm{cov}}^2 + \frac{1}{n_1 n_2}\, \mathbb{E}\Big((\boldsymbol{X}_{t1g}\hat{\boldsymbol{\beta}}_{1g})^\top (\boldsymbol{u}_1\boldsymbol{u}_2^\top)(\boldsymbol{X}_{t2g}\hat{\boldsymbol{\beta}}_{2g})\Big) \\
&= \omega_{\alpha 12}\, l_{\mathcal{G},g12} + \omega_{\gamma 12}\, l_{\mathcal{S},g12} + h_{12} F_{\mathrm{cov}}^2 + \sigma_u^2 \mathbb{E}\left(\left(\sum_j \hat{\beta}_{1g,j} f_{1j}\right)\left(\sum_j \hat{\beta}_{2g,j} f_{2j}\right)\right) \\
&= \omega_{\alpha 12}\, l_{\mathcal{G},g12} + \omega_{\gamma 12}\, l_{\mathcal{S},g12} + h_{12} F_{\mathrm{cov}}^2 + \sigma_u^2 \left(\sum_j \hat{\beta}_{1g,j}\hat{\beta}_{2g,j}\right) F_{\mathrm{cov}} \\
&= \omega_{\alpha 12}\, l_{\mathcal{G},g12} + \omega_{\gamma 12}\, l_{\mathcal{S},g12} + \hat{s}_{1g}\hat{s}_{2g}\, \underbrace{\sqrt{n_1 n_2}\, F_{\mathrm{cov}} \left(h_{12} F_{\mathrm{cov}} + (\sum_j \hat{\beta}_{1g,j}\hat{\beta}_{2g,j})\sigma_u^2\right)}_{c_{12}},
\end{aligned}
\tag{S33}
$$

where $h_{12}$ is the cross-population genetic covariance. In summary, we have the following moment conditions accounting for population stratification:

$$
\begin{aligned}
&\mathbb{E}(\hat{\alpha}_{1g}) = \mathbb{E}(\hat{\alpha}_{2g}) = 0, \\
&\mathbb{E}(\hat{\alpha}_{1g}^2) = \omega_{\alpha 1} l_{\mathcal{G},g1} + \omega_{\gamma 1} l_{\mathcal{S},g1} + \hat{s}_{1g}^2 c_1, \\
&\mathbb{E}(\hat{\alpha}_{2g}^2) = \omega_{\alpha 2} l_{\mathcal{G},g2} + \omega_{\gamma 2} l_{\mathcal{S},g2} + \hat{s}_{2g}^2 c_2, \\
&\mathbb{E}(\hat{\alpha}_{1g}\hat{\alpha}_{2g}) = \omega_{\alpha 12} l_{\mathcal{G},g12} + \omega_{\gamma 12} l_{\mathcal{S},g12} + \hat{s}_{1g}\hat{s}_{2g} c_{12}.
\end{aligned}
\tag{S34}
$$

##### 3.5 Derivation of TACO estimator

Following previous studies [63], TACO employs a Generalized Method of Moments (GMM) [26] estimator, which is defined by a specific set of moment conditions and a weighting matrix. We consider the linear projection of $\hat{\alpha}_{2g}$ onto the true marginal effect $\tilde{\alpha}_{1g}$:

$$
\mathbb{E}(\hat{\alpha}_{2g} - \tilde{\alpha}_{1g} b) = 0, \tag{S35}
$$

where $b$ is an unknown coefficient. We solve for $b$ by minimizing the following objective function:

$$
\min_b\ \mathbb{E}(\hat{\alpha}_{2g} - \tilde{\alpha}_{1g} b)^2. \tag{S36}
$$

Taking the derivative with respect to $b$ and setting it to zero yields:

$$
\begin{aligned}
0 &= \frac{\partial}{\partial b}\,\mathbb{E}\Big((\hat{\alpha}_{2g} - \tilde{\alpha}_{1g}b)^2\Big) \\
&= \mathbb{E}\left(\frac{\partial}{\partial b}\,(\hat{\alpha}_{2g} - \tilde{\alpha}_{1g}b)^2\right) \\
&= 2\,\mathbb{E}(\tilde{\alpha}_{1g}\,(\tilde{\alpha}_{1g}b - \hat{\alpha}_{2g})) \\
&= 2\,\mathbb{E}(\tilde{\alpha}_{1g}\,(\tilde{\alpha}_{1g}b - (\tilde{\alpha}_{2g} + \tilde{\gamma}_{2g} + e_{2g}))) \\
&= 2b\,\mathbb{E}(\tilde{\alpha}_{1g}^2) - 2\,\mathbb{E}(\tilde{\alpha}_{1g}\tilde{\alpha}_{2g}) \\
&= 2b\,\omega_{\alpha g,11} - 2\,\omega_{\alpha g,12}\,.
\end{aligned}
\tag{S37}
$$

Consequently, we obtain the estimator for $b$ as:

$$
\hat{b} = \frac{\omega_{\alpha g,12}}{\omega_{\alpha g,11}}\,. \tag{S38}
$$

Extending this to a vector form, the moment condition can be formulated as:

$$
\mathbb{E}\left(\begin{bmatrix}\hat{\alpha}_{1g} \\ \hat{\alpha}_{2g}\end{bmatrix} - \frac{\boldsymbol{\omega}_{\alpha g,\cdot 1}}{\omega_{\alpha g,11}}\tilde{\alpha}_{1g}\right) = \mathbf{0}. \tag{S39}
$$

This implies that the conditional mean is:

$$
\mathbb{E}\left(\begin{bmatrix}\hat{\alpha}_{1g} \\ \hat{\alpha}_{2g}\end{bmatrix} - \frac{\boldsymbol{\omega}_{\alpha g,\cdot 1}}{\omega_{\alpha g,11}}\,\tilde{\alpha}_{1g}\;\middle|\;\tilde{\alpha}_{1g}\right) = \mathbf{0}. \tag{S40}
$$

The corresponding conditional variance is derived as follows:

$$
\begin{aligned}
\text{Var}\left(\begin{bmatrix}\hat{\alpha}_{1g} \\ \hat{\alpha}_{2g}\end{bmatrix} - \frac{\boldsymbol{\omega}_{\alpha g,\cdot 1}}{\omega_{\alpha g,11}}\tilde{\alpha}_{1g}\;\middle|\;\tilde{\alpha}_{1g}\right) &= \text{Var}\left(\begin{bmatrix}\hat{\alpha}_{1g} \\ \hat{\alpha}_{2g}\end{bmatrix}\;\middle|\;\tilde{\alpha}_{1g}\right) \\
&= \text{Var}\left(\begin{bmatrix}\tilde{\alpha}_{1g} \\ \tilde{\alpha}_{2g}\end{bmatrix}\;\middle|\;\tilde{\alpha}_{1g}\right) + \text{Var}\left(\begin{bmatrix}\tilde{\gamma}_{1g} \\ \tilde{\gamma}_{2g}\end{bmatrix}\right) + \text{Var}\left(\begin{bmatrix}e_{1g} \\ e_{2g}\end{bmatrix}\right) \\
&= \left(\boldsymbol{\Omega}_{\alpha g} - \frac{\boldsymbol{\omega}_{\alpha g,\cdot 1}\boldsymbol{\omega}_{\alpha g,\cdot 1}^{\top}}{\omega_{\alpha g,11}}\right) + \boldsymbol{\Omega}_{\gamma g} + \hat{\boldsymbol{S}}_g \boldsymbol{C} \hat{\boldsymbol{S}}_g \\
&:= \boldsymbol{\Lambda}_1^{-1}.
\end{aligned}
\tag{S41}
$$

To obtain the TACO estimate of $\alpha$, we define the moment function $m(\alpha) = \begin{bmatrix}\hat{\alpha}_{1g} \\ \hat{\alpha}_{2g}\end{bmatrix} - \frac{\boldsymbol{\omega}_{\alpha g,\cdot 1}}{\omega_{\alpha g,11}}\alpha$ and minimize the following objective function:

$$
Q(\alpha) = m(\alpha)^{\top}\boldsymbol{\Lambda}_1 m(\alpha) = \left(\begin{bmatrix}\hat{\alpha}_{1g} \\ \hat{\alpha}_{2g}\end{bmatrix} - \frac{\boldsymbol{\omega}_{\alpha g,\cdot 1}}{\omega_{\alpha g,11}}\alpha\right)^{\top} \boldsymbol{\Lambda}_1 \left(\begin{bmatrix}\hat{\alpha}_{1g} \\ \hat{\alpha}_{2g}\end{bmatrix} - \frac{\boldsymbol{\omega}_{\alpha g,\cdot 1}}{\omega_{\alpha g,11}}\alpha\right). \tag{S42}
$$

Taking the derivative with respect to $\alpha$ and setting it to zero, we have:

$$
\frac{\partial Q(\alpha)}{\partial \alpha} = -2\,\frac{\boldsymbol{\omega}_{\alpha g,\cdot 1}^{\top}}{\omega_{\alpha g,11}}\boldsymbol{\Lambda}_1 \left(\begin{bmatrix}\hat{\alpha}_{1g} \\ \hat{\alpha}_{2g}\end{bmatrix} - \frac{\boldsymbol{\omega}_{\alpha g,\cdot 1}}{\omega_{\alpha g,11}}\alpha\right) = 0. \tag{S43}
$$

Solving for $\alpha$, we obtain the TACO estimator:

$$\hat{\alpha}_{1g}^{\text{TACO}} = \left( \frac{\boldsymbol{\omega}_{\alpha g,\cdot 1}^\top}{\omega_{\alpha g,11}} \boldsymbol{\Lambda}_1 \frac{\boldsymbol{\omega}_{\alpha g,\cdot 1}}{\omega_{\alpha g,11}} \right)^{-1} \frac{\boldsymbol{\omega}_{\alpha g,\cdot 1}^\top}{\omega_{\alpha g,11}} \boldsymbol{\Lambda}_1 \begin{bmatrix} \hat{\alpha}_{1g} \\ \hat{\alpha}_{2g} \end{bmatrix}. \tag{S44}$$

Based on the established theoretical properties of GMM, the asymptotic distribution of the TACO estimator is given by:

$$\hat{\alpha}_{1g}^{\text{TACO}} \sim \mathcal{N} \left( \tilde{\alpha}_{1g}, \left( \frac{\partial m(\alpha)^\top}{\partial \alpha} \boldsymbol{\Lambda}_1 \frac{\partial m(\alpha)}{\partial \alpha} \right)^{-1} \right), \quad \text{where } \frac{\partial m(\alpha)^\top}{\partial \alpha} = -\frac{\boldsymbol{\omega}_{\alpha g,\cdot 1}^\top}{\omega_{\alpha g,11}}. \tag{S45}$$

#### 3.6 Theoretical properties of TACO estimator

Following previous studies, we can show that TACO is the best linear unbiased estimator (BLUE). To see this, we first show that the TACO estimator is unbiased:

$$\mathbb{E}\big(\hat{\alpha}_{1g}^{\text{TACO}} \mid \tilde{\alpha}_{1g}\big) = \mathbb{E}\Big(\boldsymbol{\lambda}_1^\top \hat{\boldsymbol{\alpha}}_{\cdot g} \mid \tilde{\alpha}_{1g}\Big) = \boldsymbol{\lambda}_1^\top \, \mathbb{E}(\hat{\boldsymbol{\alpha}}_{\cdot g} \mid \tilde{\alpha}_{1g}) = \boldsymbol{\lambda}_1^\top \frac{\boldsymbol{\omega}_{\alpha g,\cdot 1}}{\omega_{\alpha g,11}} \, \tilde{\alpha}_{1g} = \tilde{\alpha}_{1g}, \tag{S46}$$

where

$$\boldsymbol{\lambda}_1 = \left( \frac{\boldsymbol{\omega}_{\alpha g,\cdot 1}^\top}{\omega_{\alpha g,11}} \boldsymbol{\Lambda}_1 \frac{\boldsymbol{\omega}_{\alpha g,\cdot 1}}{\omega_{\alpha g,11}} \right)^{-1} \frac{\boldsymbol{\omega}_{\alpha g,\cdot 1}^\top}{\omega_{\alpha g,11}} \boldsymbol{\Lambda}_1. \tag{S47}$$

Next, we consider a necessary condition for the set of all unbiased linear estimators denoted as $(\boldsymbol{\lambda}_1 + \boldsymbol{u})^\top \hat{\boldsymbol{\alpha}}_{\cdot g}$, where $\boldsymbol{u}$ represents some vector such that $\mathbb{E}\big((\boldsymbol{\lambda}_1 + \boldsymbol{u})^\top \hat{\boldsymbol{\alpha}}_{\cdot g} \mid \tilde{\alpha}_{1g}\big) = \tilde{\alpha}_{1g}$. It follows that

$$\begin{aligned}
0 &= \mathbb{E}\Big((\boldsymbol{\lambda}_1 + \boldsymbol{u})^\top \hat{\boldsymbol{\alpha}}_{\cdot g} \,\Big|\, \tilde{\alpha}_{1g}\Big) - \tilde{\alpha}_{1g} \\
&= \mathbb{E}\Big(\boldsymbol{\lambda}_1^\top \hat{\boldsymbol{\alpha}}_{\cdot g} \,\Big|\, \tilde{\alpha}_{1g}\Big) + \mathbb{E}\Big(\boldsymbol{u}^\top \hat{\boldsymbol{\alpha}}_{\cdot g} \,\Big|\, \tilde{\alpha}_{1g}\Big) - \tilde{\alpha}_{1g} \\
&= \tilde{\alpha}_{1g} + \mathbb{E}\Big(\boldsymbol{u}^\top \hat{\boldsymbol{\alpha}}_{\cdot g} \,\Big|\, \tilde{\alpha}_{1g}\Big) - \tilde{\alpha}_{1g} \\
&= \mathbb{E}\Big(\boldsymbol{u}^\top \hat{\boldsymbol{\alpha}}_{\cdot g} \,\Big|\, \tilde{\alpha}_{1g}\Big) \\
&= \boldsymbol{u}^\top \frac{\boldsymbol{\omega}_{\alpha g,\cdot 1}}{\omega_{\alpha g,11}} \, \tilde{\alpha}_{1g}.
\end{aligned} \tag{S48}$$

Therefore, we have $\boldsymbol{u}^\top \boldsymbol{\omega}_{\alpha g,\cdot 1} = 0$. We then show that the variance $\text{Var}\big((\boldsymbol{\lambda}_1 + \boldsymbol{u})^\top \hat{\boldsymbol{\alpha}}_{\cdot g} \,\big|\, \tilde{\alpha}_{1g}\big)$ is greater than or equal to the variance $\text{Var}\big(\boldsymbol{\lambda}_1^\top \hat{\boldsymbol{\alpha}}_{\cdot g} \,\big|\, \tilde{\alpha}_{1g}\big)$. We expand

$$\text{Var}\Big((\boldsymbol{\lambda}_1 + \boldsymbol{u})^\top \hat{\boldsymbol{\alpha}}_{\cdot g} \,\Big|\, \tilde{\alpha}_{1g}\Big) = \boldsymbol{\lambda}_1^\top \, \text{Var}(\hat{\boldsymbol{\alpha}}_{\cdot g} \mid \tilde{\alpha}_{1g}) \, \boldsymbol{\lambda}_1 + \boldsymbol{u}^\top \, \text{Var}(\hat{\boldsymbol{\alpha}}_{\cdot g} \mid \tilde{\alpha}_{1g}) \, \boldsymbol{u} + 2\boldsymbol{\lambda}_1^\top \, \text{Var}(\hat{\boldsymbol{\alpha}}_{\cdot g} \mid \tilde{\alpha}_{1g}) \, \boldsymbol{u}. \tag{S49}$$

And we have

$$\begin{aligned}
\boldsymbol{\lambda}_1^\top \, \text{Var}(\hat{\boldsymbol{\alpha}}_{\cdot g} \mid \tilde{\alpha}_{1g}) \, \boldsymbol{u} &= \left( \frac{\boldsymbol{\omega}_{\alpha g,\cdot 1}^\top}{\omega_{\alpha g,11}} \boldsymbol{\Lambda}_1 \frac{\boldsymbol{\omega}_{\alpha g,\cdot 1}}{\omega_{\alpha g,11}} \right)^{-1} \frac{\boldsymbol{\omega}_{\alpha g,\cdot 1}^\top}{\omega_{\alpha g,11}} \boldsymbol{\Lambda}_1 \boldsymbol{\Lambda}_1^{-1} \boldsymbol{u} \\
&= \left( \frac{\boldsymbol{\omega}_{\alpha g,\cdot 1}^\top}{\omega_{\alpha g,11}} \boldsymbol{\Lambda}_1 \frac{\boldsymbol{\omega}_{\alpha g,\cdot 1}}{\omega_{\alpha g,11}} \right)^{-1} \frac{\boldsymbol{\omega}_{\alpha g,\cdot 1}^\top}{\omega_{\alpha g,11}} \boldsymbol{u} \\
&= 0.
\end{aligned} \tag{S50}$$

Finally, we have

$$
\begin{aligned}
\operatorname{Var}\left((\boldsymbol{\lambda}_1 + \boldsymbol{u})^\top \hat{\boldsymbol{\alpha}}_{\cdot g} \,\middle|\, \tilde{\alpha}_{1g}\right) &= \boldsymbol{\lambda}_1^\top \operatorname{Var}(\hat{\boldsymbol{\alpha}}_{\cdot g} \mid \tilde{\alpha}_{1g})\, \boldsymbol{\lambda}_1 + \boldsymbol{u}^\top \operatorname{Var}(\hat{\boldsymbol{\alpha}}_{\cdot g} \mid \tilde{\alpha}_{1g})\, \boldsymbol{u} \\
&\geq \boldsymbol{\lambda}_1^\top \operatorname{Var}(\hat{\boldsymbol{\alpha}}_{\cdot g} \mid \tilde{\alpha}_{1g})\, \boldsymbol{\lambda}_1 \\
&= \operatorname{Var}\left(\boldsymbol{\lambda}_1^\top \hat{\boldsymbol{\alpha}}_{\cdot g} \,\middle|\, \tilde{\alpha}_{1g}\right).
\end{aligned}
\tag{S51}
$$

Thus, TACO has the lowest variance among all linear unbiased estimators.

#### 3.7 TACO, TACO ($\rho_\alpha = 0$), TACO ($\boldsymbol{\Omega}_\gamma = 0$), and their relationship with TWAS

TACO uses the estimated parameters $\boldsymbol{\Omega}_\alpha$, $\boldsymbol{\Omega}_\gamma$, and $\boldsymbol{C}$ as input to obtain the improved TWAS effects that leverage cross-population information while adjusting for inflation due to pleiotropic effects. In our main text, we have introduced two special cases of TACO. To investigate how the correlation of GReX effects influences TACO's performance, we introduced a special version of TACO, called TACO ($\rho_\alpha = 0$). TACO ($\rho_\alpha = 0$) retains the diagonal elements of $\boldsymbol{\Omega}_\alpha$ while setting the off-diagonal elements to zero, assuming no correlation of GReX effects. Notably, TACO ($\rho_\alpha = 0$) can be considered as a pleiotropy-adjusted version of the original TWAS as it does not include the regulatory information from another population. However, this method is well-calibrated in the presence of pleiotropy. Therefore, we mainly compared TACO with TACO ($\rho_\alpha = 0$) to demonstrate the benefit of cross-population analysis. To investigate the performance of pleiotropy adjustment, we introduced another version of TACO by setting $\boldsymbol{\Omega}_\gamma = 0$, forcing TACO to ignore the polygenic pleiotropic effects. This was defined as TACO ($\boldsymbol{\Omega}_\gamma = 0$) in our main text.

The standard TWAS estimator can be derived as a special case of the TACO framework by imposing specific constraints: zero cross-population genetic correlation (i.e., $\omega_{\alpha 12} = 0$), the absence of polygenic pleiotropy ($\boldsymbol{\Omega}_\gamma = \mathbf{0}$), and no confounding bias ($\boldsymbol{C} = \boldsymbol{I}$). Under these conditions, the projection vector simplifies to the standard basis vector $\frac{\boldsymbol{\omega}_{\alpha g,\cdot 1}}{\omega_{\alpha g,11}} = [1, 0]^\top := \boldsymbol{e}_1$, while the inverse weighting matrix $\boldsymbol{\Lambda}_1^{-1}$ reduces to a diagonal form, $\operatorname{diag}(\hat{s}_{1g}^2, \omega_{\alpha g,22} + \hat{s}_{2g}^2)$, owing to the cancellation of the genetic variance component in the target population. Consequently, substituting these simplified terms into Equation (S44) demonstrates that the TACO estimator collapses to the standard marginal statistic:

$$
\hat{\alpha}_{1g}^{\text{TACO}} = \left(\boldsymbol{e}_1^\top \boldsymbol{\Lambda}_1 \boldsymbol{e}_1\right)^{-1} \boldsymbol{e}_1^\top \boldsymbol{\Lambda}_1 \begin{bmatrix} \hat{\alpha}_{1g} \\ \hat{\alpha}_{2g} \end{bmatrix} = \left(\frac{1}{\hat{s}_{1g}^2}\right)^{-1} \frac{\hat{\alpha}_{1g}}{\hat{s}_{1g}^2} = \hat{\alpha}_{1g}.
\tag{S52}
$$

#### 3.8 Estimation of model parameters

Following the strategy employed in Stratified LD Score Regression (S-LDSC), we estimate the TACO parameters using a weighted least squares (WLS) regression. To account for the correlation structure of the regression residuals, we estimate the standard errors of the parameters using a block jackknife procedure. In real data applications, to enhance numerical stability, we adopt a two-step estimation approach. In the first step, we estimate the covariance matrix of the polygenic pleiotropy component,

$\boldsymbol{\Omega}_{\gamma}$, while ignoring the GReX component. In the second step, we fix $\boldsymbol{\Omega}_{\gamma}$ at the estimates obtained from the first step and subsequently estimate the GReX covariance matrix, $\boldsymbol{\Omega}_{\alpha}$. Although this sequential procedure may lead to a slight overestimation of the pleiotropy component, it effectively prevents the inflation of false positives, thereby ensuring robust statistical inference.

#### 3.9 Computational time

TACO is designed to be highly computationally efficient. The estimation of model parameters involves solving linear systems, which is virtually instantaneous. The primary computational burden lies in the calculation of the gene co-regulation scores ($l_{\mathcal{G}}$) and gene-SNP correlation scores ($l_{\mathcal{S}}$). To mitigate this, we utilize the 1000 Genomes Project data as the reference panel. Since the sample size of the reference panel is significantly smaller than that of typical GWAS cohorts, the computational cost is substantially reduced compared to individual-level data analysis. Furthermore, we compute these scores separately for each of the 22 chromosomes, assuming that genetic correlations between chromosomes are negligible. This assumption allows for parallel processing, which further accelerates the computation. We benchmarked the performance of TACO on a server equipped with an Intel(R) Xeon(R) Platinum 8373C CPU (72 cores) and 2TB of RAM. When parallelizing computations across the 22 chromosomes, the average runtime for analyzing a single trait is approximately 15 minutes.

#### 3.10 Details of other methods in simulation

The core calibration formula proposed in PrediXcan-$\phi$ (PrediXcan with inflation control) is:

$$z_{\text{calibrated}} = \frac{z_{\text{uncalibrated}}}{1 + \phi \cdot N \cdot h^2}, \tag{S53}$$

where $z_{\text{uncalibrated}}$ is the original TWAS $z$ score, $\phi$ is the gene-level inflation factor obtained from the PredictDB model, $N$ is the GWAS sample size, and $h^2$ is the SNP heritability of the trait. This formula resembles a refined version of Genomic Control, but it is gene-specific, making the calibration more precise than traditional methods. The key challenge lies in determining the gene-level inflation factor $\phi$. In the original article, the authors directly provided pre-computed $\phi$ values based on GTEx; however, these are neither simulation-specific nor ancestry-specific. Therefore, we computed $\phi$ ourselves using the following formula described in the paper:

$$\phi = \frac{\text{avg.chi} - 1 + 2 \cdot \text{se}}{N \cdot h^2}, \tag{S54}$$

where avg.chi and se are summary statistics derived from simulated traits generated as $\boldsymbol{y} = \boldsymbol{X}\boldsymbol{\beta}$ based on a reference genotype. $N$ denotes the GWAS sample size, and $h^2$ represents the SNP heritability. The article suggests regressing $\phi$ across different values of $N$ and $h^2$ to account for variability in real-world scenarios. In our simulations, however, the true $N$ and $h^2$ are known, so for simplicity we computed $\phi$ directly using the above formula.

For TWAS (with LOG-TRAM $z$ scores), TWAS (with MAMA $z$ scores), and Bacon, we followed the standard pipeline.

PMR-Egger [72] is a probabilistic Mendelian randomization method that jointly models the *cis*-eQTL effects and the GReX effect of a single gene while accounting for horizontal pleiotropy through an Egger-type intercept. For gene $g$, the SNP-level pleiotropic effects are modeled as $\gamma_j \sim \mathcal{N}(\mu_\gamma, \sigma_\gamma^2)$, where the mean $\mu_\gamma$ absorbs *directional* pleiotropy, and the GReX effect is assessed by a likelihood-ratio test. We supplied PMR-Egger with the population-1 *cis*-eQTL $z$ scores and GWAS $z$ scores together with the *cis*-LD matrix from the reference panel. Because the Egger intercept corrects only for directional (mean) pleiotropy and leaves the polygenic pleiotropy variance $\boldsymbol{\Omega}_\gamma$ unmodeled, PMR-Egger controls the type I error only when polygenic pleiotropy is weak and becomes increasingly inflated as $h_\gamma^2$ grows.

METRO [39] is a multi-ancestry TWAS method that builds ancestry-specific *cis*-eQTL prediction models and combines the resulting ancestry-specific association statistics, weighting each ancestry by the predictive accuracy ($R^2$) of its expression model. For gene $g$ with $C$ ancestries, the METRO statistic has the form

$$z_g^{\mathrm{METRO}} = \frac{\sum_{c=1}^{C} w_c \, z_{cg}}{\sqrt{\sum_{c=1}^{C} w_c^2 + 2 \sum_{c<c'} w_c w_{c'} \rho_{cc'}}}, \tag{S55}$$

where $w_c$ is the weight for ancestry $c$ and $\rho_{cc'}$ is the correlation of the TWAS statistics across ancestries. We used its pleiotropy-aware variant, METRO-Egger, which augments the METRO likelihood with an Egger-type intercept that absorbs directional pleiotropy (analogous to PMR-Egger), supplied with the EAS and EUR *cis*-eQTL $z$ scores, the ancestry-specific *cis*-LD matrices, and the population-1 GWAS $z$ scores. As in PMR-Egger, this Egger intercept absorbs only directional (mean) pleiotropy and leaves the polygenic pleiotropy variance $\boldsymbol{\Omega}_\gamma$ unmodeled, so METRO-Egger likewise becomes inflated as the pleiotropy strength increases. In the complete absence of pleiotropy ($h_\gamma^2 = 0$), both PMR-Egger and METRO-Egger are slightly conservative rather than exactly calibrated, because the pleiotropy-variance parameter they test lies on the boundary of its parameter space under the null and the likelihood-ratio statistic therefore follows a boundary (mixture-$\chi^2$) distribution; this conservativeness gives way to inflation as $h_\gamma^2$ increases.

#### 3.11 Additional simulation studies

Beyond the main simulation, we conducted a series of additional simulation studies to evaluate the robustness and sensitivity of TACO under departures from the default genetic architecture. Unless otherwise stated, each study varies one factor at a time on the same backbone as the main simulation: an East Asian target population (population 1; $n_1 = 30{,}000$ GWAS and $m_1 = 1{,}000$ eQTL individuals), a larger European auxiliary population (population 2; $n_2 = 150{,}000$ GWAS and $m_2 = 1{,}000$ eQTL individuals), $G = 6{,}802$ genes, and 50 replicates. We compare TACO with TACO ($\rho_\alpha = 0$), TACO ($\boldsymbol{\Omega}_\gamma = 0$), TWAS, Bacon, PrediXcan-$\phi$, and the pleiotropy-aware METRO-Egger. Type I error is the proportion of null genes called at the nominal 0.05 level; statistical power is the proportion of causal genes called at the Bonferroni threshold $0.05/G$. For clarity, the power panels display only the three methods that control type I error across all settings (TACO, TACO ($\rho_\alpha = 0$), and PrediXcan-$\phi$);

in most of these studies the null arm carries strong polygenic pleiotropy ($h^2_\gamma = 0.8$; the heterogeneity study instead uses a chromosome-group-varying pleiotropy averaging $h^2_\gamma \approx 0.7$, and the near-zero-$\rho_\alpha$ study evaluates type I error on the non-causal genes of its alternative configurations, at $h^2_\gamma = 0.4$). Where the null carries $h^2_\gamma = 0.8$, TWAS and TACO ($\boldsymbol{\Omega}_\gamma = 0$) are markedly inflated (type I error $\approx 0.10$) and Bacon is moderately inflated ($\approx 0.09$), while TACO, TACO ($\rho_\alpha = 0$), and PrediXcan-$\phi$ stay near the nominal 0.05 level (type I error $\approx 0.043$ to $0.046$; the exception is the external-LD study below, where estimating LD from a small reference panel raises TACO to $\approx 0.063$), consistent with the main simulation. METRO-Egger is summarized over 20 replicates and shown alongside the other methods in the type I error panels and, wherever a discrimination metric is plotted, in the partial-AUC panels and the architecture-sweep power panels. Like the other pleiotropy-aware methods it controls the type I error, and here it is in fact markedly conservative (type I error $\approx 0.02$ to $0.03$), a consequence of its boundary likelihood-ratio test and of an Egger intercept that fits the zero-mean simulated pleiotropy to no benefit; it consequently shows the lowest discrimination throughout.

##### 3.11.1 Sensitivity to the cis-genetic architecture of gene expression

We first varied four properties of the *cis*-genetic architecture of gene expression (Supplementary Figure S39): (i) the *cis*-heritability $h^2_{\text{cis}} \in \{0.05, 0.10, 0.15, 0.20\}$, which controls the quality of the estimated eQTL weights; (ii) the number of causal *cis*-eQTLs per gene $k \in \{3, 10, 20, 50\}$, holding the total *cis*-heritability fixed; (iii) the cross-ancestry correlation of the *cis*-eQTL effect sizes $\rho_\beta \in \{0, 0.2, 0.5, 0.8\}$; and (iv) the eQTL reference panel size $m \in \{100, 300, 500, 1000\}$. Across all four sweeps, TACO, TACO ($\rho_\alpha = 0$), and PrediXcan-$\phi$ maintained type I error near the nominal level, whereas TWAS, Bacon, and TACO ($\boldsymbol{\Omega}_\gamma = 0$) were inflated throughout. TACO retained the highest power in every setting. Power was largely insensitive to the *cis*-heritability, to the number of causal *cis*-eQTLs (as expected when total *cis*-heritability is conserved), and to the cross-ancestry eQTL correlation $\rho_\beta$ over the range examined, and remained stable across eQTL reference panel sizes, with only PrediXcan-$\phi$ showing a modest reduction at the smallest panel ($m = 100$). METRO-Egger stayed conservative (type I error $\approx 0.02$ to $0.03$) across every architecture variation and had the lowest power throughout. Notably, raising the cross-ancestry *cis*-eQTL correlation $\rho_\beta$ did *not* improve it (Supplementary Figure S39C): because the association is evaluated in a single ancestry (population 1) here, METRO-Egger's multi-ancestry eQTL borrowing gains no traction; the auxiliary-ancestry eQTL model is redundant when the effects are shared (high $\rho_\beta$) and uninformative when they are not (low $\rho_\beta$), so it pays the cost of its extra parameters without the benefit that multi-ancestry borrowing would confer under a multi-ancestry association analysis.

##### 3.11.2 Robustness to non-Gaussian effect-size distributions

TACO's moment-based estimator relies only on first- and second-moment conditions and does not assume that the GReX and pleiotropic effect sizes are Gaussian. To stress-test this, we drew the effect sizes from Student's $t$ distributions with decreasing degrees of freedom ($t_{10}, t_5, t_3$; progressively

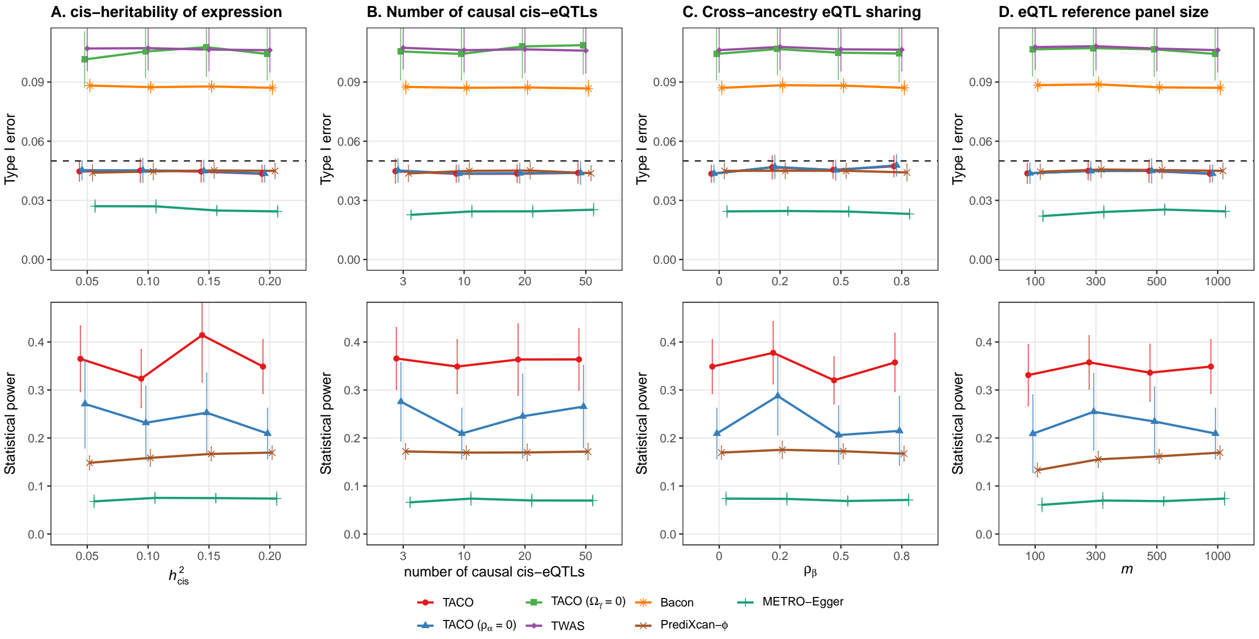

Supplementary Figure S39: Sensitivity of TACO to the *cis*-genetic architecture of gene expression. Top row: type I error; bottom row: statistical power (for the calibrated methods, plus METRO-Egger). Columns vary, from left to right: (A) the *cis*-heritability of expression $h^2_{\text{cis}}$; (B) the number of causal *cis*-eQTLs per gene; (C) the cross-ancestry correlation of *cis*-eQTL effect sizes $\rho_\beta$; and (D) the eQTL reference panel size $m$. METRO-Egger is conservative (type I $\approx 0.02$ to $0.03$) with the lowest power throughout, and, being evaluated under a single-ancestry association, does not benefit from increasing $\rho_\beta$ (C). The dashed line marks the nominal 0.05 type I error level. Error bars represent 50 replicates (20 for METRO-Egger).

heavier tails), rescaled to match the variance of the Gaussian baseline (Supplementary Figure S40). Type I error remained near 0.05 for TACO, TACO ($\rho_\alpha = 0$), and PrediXcan-$\phi$ even under the heaviest ($t_3$) tails, while the uncalibrated methods stayed inflated. Statistical power decreased only gradually as the tails became heavier, and TACO retained the best discrimination (highest partial AUC) under the heavy-tailed alternative, confirming that the validity of TACO does not depend on Gaussian effect-size assumptions.

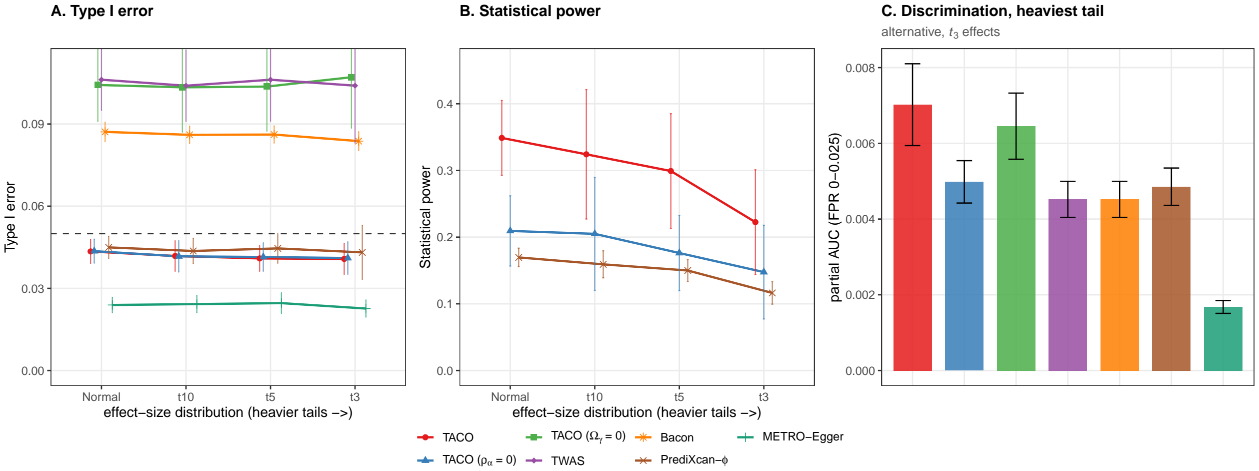

Supplementary Figure S40: Robustness of TACO to non-Gaussian effect-size distributions. Effect sizes are drawn from Student's $t$ distributions with progressively heavier tails (Normal, $t_{10}$, $t_5$, $t_3$), rescaled to a common variance. A. Type I error; the dashed line marks the nominal 0.05 level. B. Statistical power for the well-calibrated methods. C. Partial AUC (FPR 0 to 0.025) under the heaviest-tailed ($t_3$) alternative. Error bars represent 50 replicates (20 for METRO-Egger).

##### 3.11.3 Robustness to genome-wide heterogeneity in genetic architecture

TACO estimates a single, genome-wide pair of covariance components $\mathbf{\Omega}_\alpha$ and $\mathbf{\Omega}_\gamma$. To assess sensitivity to violations of this assumption, we simulated a heterogeneous architecture in which three chromosome groups (chromosomes 1 to 5, 6 to 12, and 13 to 22) carried different heritabilities (the pleiotropy heritability under the null arm, and both the GReX and the pleiotropy heritability under the alternative arm) and compared it against a homogeneous control with a matched genome-wide average (Supplementary Figure S41). TACO's type I error and power were essentially unchanged between the heterogeneous and homogeneous settings, demonstrating that the genome-wide covariance assumption does not compromise calibration or power when the true architecture is locally heterogeneous.

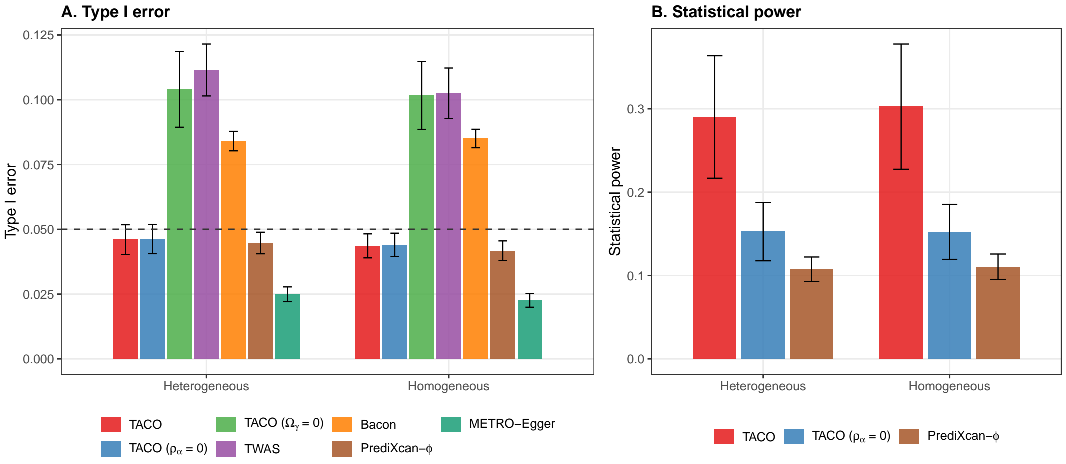

Supplementary Figure S41: Robustness of TACO to genome-wide heterogeneity in genetic architecture. Three chromosome groups carry different GReX and pleiotropy heritabilities (Heterogeneous) versus a homogeneous control with matched genome-wide averages (Homogeneous). A. Type I error; the dashed line marks the nominal 0.05 level. B. Statistical power for the well-calibrated methods. Error bars represent 50 replicates (20 for METRO-Egger).

##### 3.11.4 Calibration under near-zero cross-ancestry GReX correlation

A natural concern for a method that borrows information across populations is whether it can introduce false positives when the cross-ancestry GReX correlation $\rho_\alpha$ is near zero, the regime in which there is little genuine signal to borrow. We fixed equal GReX heritability in both populations ($h_\alpha^2 = 0.4$) and varied $\rho_\alpha$ in the near-zero range $\{0, 0.05, 0.1, 0.2\}$ (Supplementary Figure S42). On the non-causal genes, TACO's type I error remained close to the nominal level and close to that of the single-ancestry TACO ($\rho_\alpha = 0$), confirming that TACO does not spuriously borrow signal when the cross-ancestry correlation is weak. On the causal genes, TACO's power in this near-zero regime was essentially identical to that of the single-ancestry TACO ($\rho_\alpha = 0$), as expected since little cross-population information can be borrowed when $\rho_\alpha$ is small; the power gain of TACO over the single-ancestry analysis emerges only at the larger values of $\rho_\alpha$ examined in the main simulation.

##### 3.11.5 Sensitivity to the external LD reference panel

In the main simulation, the gene co-regulation score $l_{\mathcal{G}}$ and the gene-SNP correlation score $l_{\mathcal{S}}$ were computed from in-sample GWAS genotypes; in practice these LD-based scores are obtained from a much smaller external, population-matched reference panel. We recomputed both scores from 1000 Genomes Project reference genotypes (approximately 500 EAS and 500 EUR individuals, matched to the simulated variants by rsID, with the same estimator as in-sample) and repeated the analysis (Supplementary Figure S43). With the much smaller external panel, TACO's type I error rose

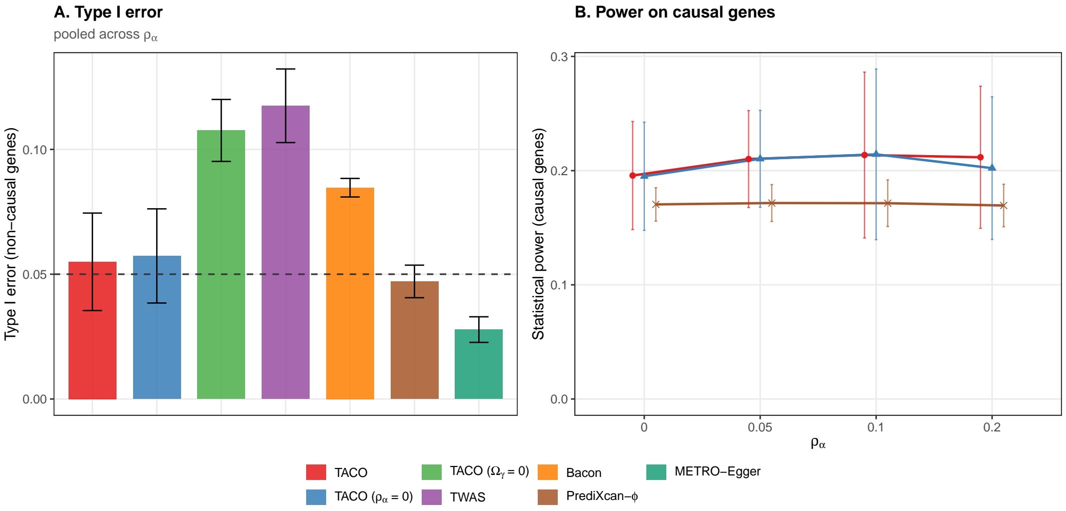

Supplementary Figure S42: Calibration of TACO when the cross-ancestry GReX correlation $\rho_\alpha$ is near zero. Both populations carry equal GReX heritability ($h^2_\alpha = 0.4$). A. Type I error evaluated on the non-causal genes, pooled across $\rho_\alpha$; the dashed line marks the nominal 0.05 level. B. Statistical power on the causal genes as a function of $\rho_\alpha$, for the well-calibrated methods. Error bars represent 50 replicates (20 for METRO-Egger).

modestly, from $\approx 0.044$ in-sample to $\approx 0.063$, reflecting the additional sampling noise in LD scores estimated from $\sim 500$ rather than tens of thousands of individuals. Nonetheless, TACO remained far better controlled than the methods that do not model polygenic pleiotropy (TWAS $\approx 0.106$, TACO ($\boldsymbol{\Omega}_\gamma = 0$) $\approx 0.096$, Bacon $\approx 0.087$) and retained the highest partial AUC under the alternative, indicating that its calibration degrades only gracefully, rather than breaking down, when LD is estimated from a realistic external reference panel.

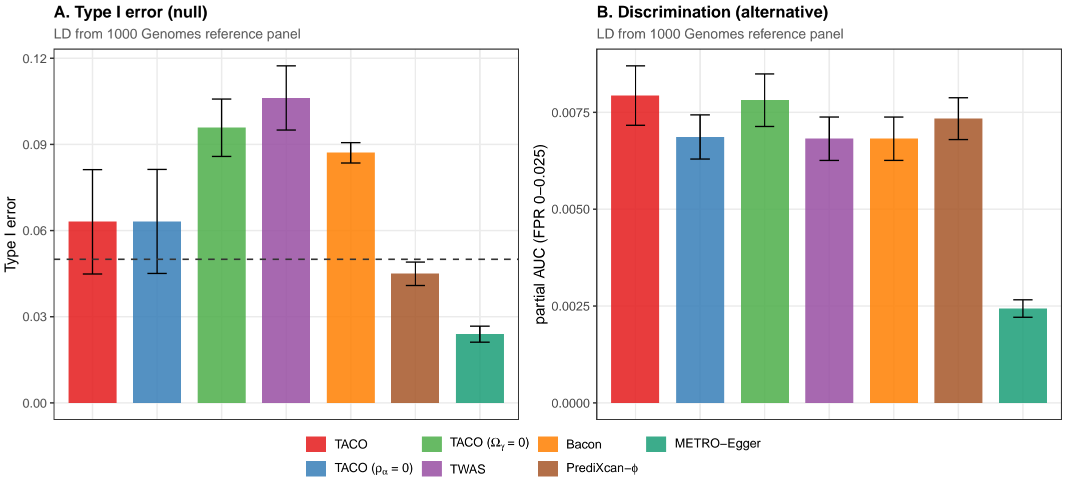

Supplementary Figure S43: TACO with LD scores estimated from an external 1000 Genomes reference panel (∼500 EAS and ∼500 EUR individuals) rather than in-sample genotypes. A. Type I error under the null; the dashed line marks the nominal 0.05 level. With the small external panel TACO's type I error rises modestly to $\approx 0.063$ but stays far below the methods that ignore polygenic pleiotropy (TWAS, TACO ($\mathbf{\Omega}_\gamma = 0$)). B. Partial AUC (FPR 0 to 0.025) under the alternative; TACO retains the highest discrimination. Error bars represent 50 replicates (20 for METRO-Egger).

#### 3.12 Druggability annotation of the cell-type-level TACO discoveries

The right two columns of Supplementary Figure S27 (“Therapeutic axis / representative agent” and “Druggability”) are literature-curated annotations, not outputs of TACO. From the TACO analysis we took only which gene is a TACO-only discovery, in which trait and cell type, and the associated signal metrics (the improvement from the single-ancestry baseline TACO ($\rho_\alpha = 0$) to TACO, expressed as a gain in $-\log_{10}(p)$). For every such gene we then annotated (i) a *therapeutic axis* (the protein’s molecular function together with its disease relevance) and (ii) a *druggability* call (a representative pharmacological agent and a conservative tier). These annotations were assembled from the Open Targets Platform [51] (target tractability and known-drug buckets), ChEMBL and DrugBank (chemical matter), ClinicalTrials.gov (trial stage), FDA/EMA labels (approval status) and PubMed (mechanism); each claim was then re-verified against the primary literature cited below.

We assigned three druggability tiers conservatively. (i) Approved: an FDA/EMA-approved drug engages the gene’s protein *or an immediate downstream node of its pathway* and is used (or directly repurposable) in an immune/inflammatory indication. (ii) Clinical: a drug engaging the gene or its pathway is in clinical trials, but is not yet approved for this axis. (iii) Genetic: only genetic, functional or preclinical evidence links the gene to disease; no clinical-stage drug *directly and in the disease-relevant direction* engages it (tool compounds, oncology-only agents, or wrong-direction modulators only).

Two features of this scheme are worth emphasizing. First, an annotation may be *pathway-level* rather than direct-target: a gene can reach the Approved tier through an approved drug that acts on a downstream node of the same axis, not on the gene product itself. Second, the tier reflects whether a *directionally valid, on-axis* agent exists in an immune indication; agents that act in the wrong direction, engage only a broader pathway class, or are restricted to oncology do not raise the tier. Consequently most TACO-only discoveries fall in the Genetic tier, and only a minority currently map to clinical- or approved-stage pharmacology.

**IBD targets.** Among the eight IBD discoveries, ORMDL3 (17q21.1, detected in CD4 T cells) is the only gene reaching the Approved tier. It is an endoplasmic-reticulum negative regulator of serine palmitoyltransferase, the rate-limiting enzyme of *de novo* sphingolipid biosynthesis, and thereby sets the ceramide and sphingosine-1-phosphate (S1P) substrate pool [5]; although no drug targets ORMDL3 directly, the two oral S1P-receptor modulators ozanimod and etrasimod are FDA-approved for ulcerative colitis [56], so the pathway is drugged at a downstream node. Two genes reach the Clinical tier. ATG16L1 (2q37.1, CD4 T cells) is a core autophagy factor whose Crohn’s-disease risk allele T300A increases its caspase-3 cleavage and impairs selective autophagy [48], and the approved mTOR inhibitor sirolimus has been used off-label in refractory Crohn’s disease [44] but without a positive randomized trial or an IBD label. IL18R1 (2q12.1, B cells) is the IL-18-binding chain that drives MyD88 and NF-$\kappa$B signalling at the replicated 2q12 IL-18-receptor locus [73], and while no agent binds the receptor itself, its IL-18 ligand is engaged clinically by tadekinig alfa in a Phase II trial

[21]. The remaining five genes fall in the Genetic tier because only tool compounds or wrong-indication agents are available. GPR65 (14q31.3, monocytes) is a proton-sensing receptor whose loss-of-function IBD variant I231L is potentiated only by the preclinical probe BRD5075 [50]. RNASET2 (6q27, CD4 T cells) is a secreted ribonuclease whose IBD risk allele lowers its expression, and only a recombinant-protein concept is available [4]. INPP5E (9q34.3, CD4 T cells), a phosphoinositide 5-phosphatase that controls CD3$\zeta$ enrichment at the T-cell immune synapse, is engaged only by research tool compounds [15]. RPS6KA2 (6q27, monocytes) encodes the ERK-activated kinase RSK3, whose inhibitors have so far been developed only for oncology [11]. Finally, SYNGR1 (22q13.1, CD8 T cells) encodes a predominantly neuronal vesicle protein [31] that has no established immune function or chemical matter, so its association may instead tag a neighbouring effector gene.

**Asthma targets.** Among the four asthma discoveries, IL18R1 (2q12.1, CD4 T cells) again reaches the Clinical tier through the same IL-18-receptor axis as in IBD: the 2q12 cluster is one of the most replicated asthma loci [73], and its IL-18 ligand is engaged clinically by tadekinig alfa [21]. The other three genes remain in the Genetic tier. NSMCE1 (16p12.1, detected in monocytes and CD4 and CD8 T cells) is a RING-type subunit of the SMC5/6 genome-stability complex for which no directed agent exists, and the nearest pathway-class compound, the SUMO-activating-enzyme inhibitor subasumstat (TAK-981), acts on the broader SUMO axis in oncology rather than on NSMCE1 itself [34]. STARD3 (17q12, monocytes) builds endoplasmic-reticulum-to-endosome membrane contact sites and transfers cholesterol through its START domain, and its only reported inhibitor, VS1, was evaluated solely as an anticancer agent [35]. Finally, BCL6 (3q27.3, monocytes) is a BTB/POZ transcriptional repressor that restrains Th2 differentiation, so the disease-relevant direction is to preserve BCL6 [19]; its only clinical ligand, the degrader BMS-986458, removes the protective protein in the wrong direction and is restricted to oncology.
